# Optimal post-pandemic COVID-19 vaccine allocation by age and medical risk due to chronic diseases

**DOI:** 10.64898/2026.12.21.26371135

**Authors:** Otilia Boldea, Benedetta Canfora, Ilse Westerhof, Eric R. A. Vos, Jantien Backer, Ganna Rozhnova

**Affiliations:** Department of Econometrics and OR, Tilburg School of Economics and Management, Tilburg University, Tilburg, The Netherlands; Julius Center for Health Sciences and Primary Care, University Medical Center Utrecht, Utrecht University, Utrecht, The Netherlands; Center for Infectious Disease Control, National Institute for Public Health and the Environment, Bilthoven, the Netherlands; Center for Complex Systems Studies (CCSS), Utrecht University, Utrecht, The Netherlands; BioISI–Biosystems & Integrative Sciences Institute, Faculdade de Ciências, Universidade de Lisboa, Lisbon, Portugal

**Keywords:** COVID-19, vaccine, coverage, allocation, hospitalizations

## Abstract

We identify the optimal post-pandemic COVID-19 vaccine distribution by age and risk of severe COVID-19 disease due to chronic conditions, where optimality is defined as the vaccine distribution that minimizes hospitalization burden over a season for a fixed population-wide vaccination coverage. To that end, we model the transmission dynamics of SARS-CoV-2 among different age groups by risk for severe disease. Unlike extant literature on optimal COVID-19 vaccine allocation, our model allows for waning of infection-induced immunity and reinfection, and for waning of vaccine protection against infection and hospitalization. We fit it to Dutch administrative hospitalization data and repeated large seroprevalence and contact surveys by age and risk. Adapting the model post-pandemic, we find that, given our model assumptions, to avert 99% of hospitalizations relative to the no vaccination scenario, (1) it does not suffice to vaccinate only high and medium risk groups in all ages, or only individuals aged 70+, unless these groups attain currently infeasible vaccination rates; (2) a vaccination coverage of at least 50% is optimal in all individuals aged 60+; (3) a more modest vaccination coverage is still needed in younger age groups; (4) a vaccination coverage of 25% in the population is sufficient if optimally distributed across age-risk groups and if reached before a large wave starts. Our results provide a vaccine coverage that health authorities can target, and age-risk forecasts of COVID-19 hospitalizations that support proactive hospital capacity planning.

## 1 Introduction

SARS-CoV-2 continues to circulate post-pandemic alongside other infectious viruses like the influenza virus in the fall season, generating additional hospitalization burden, continually evidenced despite the major post-pandemic drop in publicly available COVID-19 hospitalization data - WHO (2024), Arrazola et al. (2025). To protect individuals from severe health outcomes and to prevent excessive hospitalization burden, health systems must now decide each fall *how many* COVID-19 vaccines to purchase and *to whom to recommend vaccination*, taking into account that a SARS-CoV-2 infection shows pronounced differences in individual symptoms and risk, with age and chronic conditions being the most relevant determinants of hospitalization and death - Flook et al. (2021), Russell et al. (2023).

The main contribution of this paper is to identify *the optimal vaccine allocation by age and by risk of severe disease due to chronic conditions*, needed to minimize hospitalization burden over six months. We show that a 25% population-wide coverage is sufficient to avert 99% of all hospitalizations relative to a scenario with no vaccination. This directly informs planning of vaccine purchase in the future, while identifying the optimal allocation by age and risk informs public policy vaccine campaigns and the design of vaccine eligibility criteria. Our projected hospitalizations also inform hospital capacity planning.

There is considerable disagreement about both the optimal coverage and the optimal vaccination strategy, as evidenced by eligibility cut-offs ranging from different age and risk cut-offs in parts of Europe to universal adult eligibility in the US. The recommended cut-off for older individuals regardless of their risk status in 2026-2027 varies from 60 (Italy) to 65 (Canada, Denmark) to 70 (Netherlands, Spain) to 75 (Germany, England, Sweden, Finland, Australia).^1^ Although the definition of risk based on chronic conditions varies by country, for the countries listed above, COVID-19 yearly vaccination in younger age groups is typically recommended for all individuals at risk or high risk.^2,3^ In contrast, in the US, most adults aged 18+ are recommended a COVID-19 vaccine. This variation in vaccine recommendation or eligibility across countries raises the question of what is the optimal vaccination strategy by age-risk needed to avert excessive hospitalization burden due to COVID-19. This question is even more important as COVID-19 vaccination coverages are falling across the board - WHO (2024), pp.7 - with ECDC (2026) reporting the median EU vaccine uptake between 1 Aug 2025 and 27 Mar 2026 to be only 6.4% (range: 0.2% − 60.7%) in ages 60+, while in the Netherlands it was 30% in ages [60,70), 52.4% in ages [70,80) and 55% in ages 80+.

To retrieve the optimal vaccine allocation for a given number of vaccines, we extend existing age-stratified mathematical models of COVID-19, previously validated against real data - Rozhnova et al. (2021), Viana et al. (2021), Boldea et al. (2024), to *a stratification by age-risk*. Note that without a compartmental epidemic model, it would be challenging if not impossible to correctly quantify the transmission dynamics of SARS-CoV-2 across age-risk groups and the effect of vaccines on these dynamics to infer hospitalizations. Unlike extant literature, the model we employ allows for waning of protection from a previous infection, for reinfection, for vaccination and waning of vaccine protection against infection and hospitalization, and is of the SEIRHS type (Susceptible-Exposed-Infected-Recovered/Hospitalized-Susceptible). Despite the two-way age-risk stratification, it is sufficiently parsimonious to allow fast estimation and forecasts.

Taking the model to the data requires quantifying the close contacts between individuals across age-risk groups. Backer et al. (2024) showed that these contacts were significantly different across age groups, but not across risk groups within an age group. We slightly modify the contacts in Backer et al. (2024) to refer to a constant population over time as our model assumes, and we find a similar pattern. Therefore, using contacts only by age, we fitted the model to Statistics Netherlands (CBS) administrative data linked to national weekly hospitalizations for the first two years of the pandemic (Feb 27, 2020 - Dec 26, 2021) by 11 age categories and 3 risk groups (high, medium, low), according to the Dutch national risk classification based on chronic medical conditions - Dutch Health Council (2023). This allows us to identify and estimate hospitalization rates given infection by age and risk, something that most previous studies have not attempted when studying optimal vaccine allocation by age and risk, as discussed in the next section. Additionally, from a prospective serosurveillance study - Vos et al. (2021a), Vos et al. (2021b), Vos et al. (2024) - comprising the same individuals in the contact surveys, we computed seroprevalence estimates - defined as the percentage of people with immunity due to an infection and/or vaccination - by age and risk, and fitted the model to these data as well, allowing identification and estimation of age-specific susceptibility rates to SARS-CoV-2.

We find that *hospitalization rates are three to four times higher in the high plus medium risk groups relative to the low risk groups*, while hospitalization rates roughly double with age in each age group, suggesting that a lower vaccination coverage in older age groups at low risk may be compensated by more coverage in high/medium risk groups of an adjacent younger age group. With these estimates, we reconstruct the true infection and hospitalization burden in the Dutch population stratified by age and risk for the first two years of the pandemic, and validate them against external data for the same period. We find that hospitalizations per infection are substantially larger in the high and medium risk groups and increase with age, with an interesting reversal at 80+ for individuals at high risk, possibly due to survivorship bias and/or selective hospital referral bias.

Next, we fix the vaccine coverage in the whole population at 15%, 20% and 25%, and allocate them across age and risk groups to minimize cumulative hospitalizations over a season. Because the model is highly nonlinear in vaccine uptake by age-risk, any optimization method will tend to get stuck at local minima, and an exhaustive grid search is computationally infeasible. We therefore use a large-scale grid search informed by current vaccine uptake to identify the optimal vaccine coverage and allocation by age and risk. Our findings are four-fold: (1) it does not suffice to vaccinate only high and medium risk groups in all ages, or only individuals aged 70+, unless these groups attain currently infeasible vaccination rates; (2) a vaccination coverage of at least 50% is optimal in all individuals aged 60+; (3) a more modest vaccination coverage is still needed in younger age groups; (4) a vaccination coverage of 25% in the population is sufficient if properly distributed across age-risk groups and if reached before a large wave starts.

The health-care policy implications of our study are threefold. First, our results support broad vaccine access across age-risk groups rather than restricting vaccination to high plus medium groups or to people aged 70 years and older as the current recommendation is. This has implications not only for the Netherlands, but for other countries with aging population which recently raised their recommendation age cut-offs to 70 and 75. Second, our paper offers a practical target of 25% vaccination coverage, which we find is sufficient to avert 99% of hospitalizations given our model assumptions. Third, our model forecasts hospitalizations and bed occupancy by age-risk, informing hospital capacity planning, as individuals at risk typically require more health care resources.

In this study, we used hospitalization burden as a policy target. Other targets such as infections or deaths are possible and can be either directly simulated with our model or with model extensions that include deaths. However, we chose hospitalizations because averting infections is difficult given the high transmissibility of the new variants of SARS-CoV-2, while averting deaths would require data on COVID-19 deaths by age-risk, and this data was not available to us. Additionally, with a high level of acquired population immunity post-pandemic, there are currently fewer deaths from COVID-19, as evidenced by recent EU excess mortality data.^4^

The rest of the paper is organized as follows. Section 2 reviews related work and highlights our contribution relative to it. Section 3 defines high, medium and low risk and shows a classification of the Dutch population in these groups. Section 4 presents the model, and Section 5 the data. Section 6 discusses estimation results and infection and hospitalization burden for the first two years of the pandemic by age and risk, validating estimates against external data. Section 7 presents a post-pandemic update of our model, performs a forecast validity check, and discusses optimal vaccine uptake and allocation by age and risk along with the forecasted infection and hospitalization burden. Section 8 discusses limitations of our work and concludes. The Supplement provides further information on the model, data and results.

## 2 Related literature

The literature on optimal COVID-19 vaccine allocation differs in two main dimensions: (1) by allocation strata - age and/or other characteristics; (2) by allocation goal - minimizing infections, hospitalizations, deaths or quality-adjusted life-years.

Many papers analyzing optimal COVID-19 vaccine allocation focused *on age as the main risk factor for severe diseases outcomes*. Among these papers, there is broad consensus that, with a fixed number of vaccines, older age categories should be prioritized for vaccination if the goal is to save most lives, while younger age categories should be prioritized if the goal is to minimize infections. Chen et al. (2020) demonstrate this via an age-structured extended SEIR model for New York City. Using a mathematical analysis of life tables, Goldstein et al., (2021) show that vaccinating the oldest also maximizes years of remaining life expectancy using data from US, Germany and South Korea. Castro and Singer Castro and Singer (2021) corroborate Goldstein et al. (2021)’s findings for Brazil. Bubar et al. (2021) use an age-stratified SEIR model, also consider prioritization of vaccination for sero-negative individuals (those not previously infected), and demonstrate with data from New York City that vaccinating individuals 60+ saves most lives, in most scenarios. Matrajt et al. (2021) use an extended age-structured SEIRH model for Washington state, and also model ICU admissions and vaccination but not waning of immunity from a previous infection. They find through mathematical optimization^5^ that with modest or high transmission, vaccinating older adults first saves most lives, while for other disease metrics this strategy is not necessarily the best: for minimizing hospitalizations, they find that the coverage needs to be sufficient in all adults. Miura et al. (2021) develop an approximation method for the next generation matrix and use it to measure the age-specific contribution to the reduction in infections when a particular age group is targeted for vaccination. From this, and using data from the Netherlands, hospitalizations, ICU admissions are inferred, and the optimal vaccine allocation during the pandemic is retrieved via large grid searches and optimization. Like other studies, they find that for minimizing deaths, the older age groups should be prioritized. However, their approach requires the true number of infections, while case-based monitoring was largely discontinued in the Netherlands and most other countries after the pandemic ended, except for selected testing. Despite broad consensus that vaccinating older age groups first averted most deaths, Bubar et al. (2021) found that if vaccines are available to at most 25% of the population, then prioritizing vaccination in individuals aged [20, 50) has greater mortality benefits.^6^ This scenario is closer to the post-pandemic vaccine uptake, motivating the need for a post-pandemic analysis of optimal vaccine allocation.

Another strand of literature assessed optimal COVID-19 vaccine allocation stratified not only by age, but by other factors such as location, occupation, equity and other socio-economic characteristics - see Pirayesh et al.(2025) for an extensive literature review and Pathak et al. (2024) for a framework for ethical allocation of vaccines.^7^ However, *very few studies considered age-risk strata*, which is surprising given that vaccine eligibility and recommendations in most countries differ by age and by risk. Additionally, these studies focused on pandemic (initial) vaccination and, when modeling hospitalizations at all, mostly calibrated rather than estimated hospitalization rates by age-risk. Moore et al. (2021) use an extended SEIR model with vaccination and death, where the population is divided into age groups and a single additional group of people with comorbidities independent of age. Using UK data, they find that the optimal order of vaccinating people at risk varied between just before and just after the 60-80 age group depending on vaccine efficacy. However, unlike our study, Moore et al. (2021) did not consider waning of immunity from a previous infection or two-strata age-risk groups, and did not model hospitalizations. Wang et al. (2022) use an extended SEIRH model for Japan, with vaccination strategies aimed at minimizing cases, hospitalizations or deaths. Solving for the optimal order of age and risk groups through an exhaustive grid search, they show that low-risk young adults should be targeted together with the elderly and high-risk population. Unlike our paper, Wang et al.(2022) calibrate the age-specific probability of severe disease based on US data by Stokes et al. (2020), while we estimate these based on Dutch administrative data within the model. Hladish et al. (2024) consider an extended SEIR stochastic agent-based model with age and co-morbidities, generating a synthetic population by age and risk which mimics that of Marion County, Florida. Using data on infections, hospitalizations and deaths up to March 2022, they find that vaccination strategies based on age or age-risk outperform other strategies such as mass vaccination or vaccination based on contact tracing, although they do not define and search for an optimal vaccine allocation by age-risk. The probability of severe disease given infection is calibrated from US data in Stokes et al. (2020) and Garg et al.(2020), which find that it is approximately six times larger for individuals at risk, while we find this estimate - with hospitalizations as a proxy for severe disease - to be only three to four times higher for the Netherlands, and much more in line with the

UK estimates in Moore et al. (2021) for increased risk of severe disease due to chronic conditions. Bertsimas et al. (2021) pooled different pandemic data sources to calculate probability of mortality and severe disease, for example in ICU needing a ventilator, then optimized allocation of ventilators to minimize those. This study greatly informed the planning of ventilators during the pandemic, but did not model and optimize vaccine allocation, pre- or post-pandemic.

To summarize, our study innovates with respect to the current literature on optimal vaccine allocation in three dimensions. First, it focuses on *post-pandemic vaccine allocation*, and to do so proposes a parsimonious transmission model by age-risk that allows for immunity from a previous infection and its waning, and vaccination and its waning. Allowing for partial immunity due to reinfection and vaccination is crucial as without it, the model-implied number of vaccines needed to not overwhelm hospitals will be much larger, with unattainable vaccine uptakes compared to recently realized uptakes in many countries. Second, it *estimates rather than calibrates* hospitalization rates among low and high plus medium risk groups by age. This is crucial because our estimates are based on administrative data over two years rather than observational studies or short-term data which both contain incomplete information. Third, *it finds that with a fixed number of vaccines, it is still optimal to offer vaccines to younger age groups, even those at low risk*, as these groups are large and therefore influential in transmitting the virus - even though current vaccine protection against infection is not that high - which then lead to a large number of hospitalizations in other age groups.

By providing a framework to quantify optimal post-pandemic vaccine allocation, our paper also complements a large literature on efficient supply chain coordination and rollout of vaccines. Within this literature, Chick et al. (2008) highlight two sources of uncertainty that make vaccine supply chains different: the nonlinear health benefits of vaccination due to infection dynamics, and the production (yield) risks. They provide a cost-sharing contract that coordinates buyer and seller to improve the supply of vaccines, where the target is keeping the effective reproduction number - the average number of secondary cases generated by one infectious case - below 1. Their framework can be integrated with our model - which can also be applied to influenza because the high plus medium risk definition we use is also used for influenza in the Netherlands - to produce a cost-sharing contract where the target is hospitalizations rather than the reproduction number. Arifoğlu et al. (2012) develop an integrated model of production and consumption of vaccines and similarly quantifies two sources of negative externalities that lead to sub-optimal outcomes: production uncertainty on the supply side, and self-interested individuals who ignore that vaccinating people with high infection costs (risk) is more beneficial with limited supply. Our results can be used to reduce the second source of uncertainty, through a concrete mix of vaccines to administer to individuals with high and low infection costs (risk). Duijzer et al. (2018a) review the literature on vaccine supply chains and argues that despite substantial interest in developing vaccine logistics, most papers focus on either allocation or production and there is a need to more closely integrate these two literatures. All the papers above are pre-pandemic and the first two focus on influenza; with the development of mRNA vaccines and the push for dual-target influenza-COVID-19 vaccines, the production risk for these vaccines has likely diminished as highlighted in Mak et al. (2022) who analyze operations strategies for distributing limited resources with a focus on COVID-19 vaccines, and the demand risks resulting in low vaccine coverage became more important. Our results are therefore informative for these operations strategies and the timely planning and deployment of vaccines for the purpose of preventing hospitalizations as well as vaccine waste.

## 3 Risk Definition

The definition of heightened risk for severe disease after contracting COVID-19, although mostly based on chronic conditions, varies across countries. Because our study focuses on the Netherlands, we choose the official Dutch Health Council definition - Dutch Health Council (2023), which categorizes individuals into high (H), medium (M) and low (L) risk. Individuals at high risk are those with the following medical chronic conditions: cancer (solid organ and haematological), organ transplant, kidney disease on dialysis, anemia, down syndrome, sickle cell disease, neurological disorders with impaired breathing, immunodeficiency caused by other diseases, and being obese. Those at medium risk either suffer from lung or cardiovascular diseases, diabetes mellitus, kidney disease without requiring dialysis, liver disease/cirrhosis, neurological or muscular disorder (without impaired breathing), dementia, tuberculosis, or have reduced immunity, an HIV infection, or cochlear implants. The rest of the population is considered low risk. An overview of specific ICD-10 codes used to define risk based on chronic medical conditions can be found in Supplement Table S1.

Table 1 shows the distribution of individuals at H, M and L risk in 11 age categories, relative to the total population in each age category that could be classified by linking hospitalization and risk data from CBS.^8^ The total linked population is 17, 081, 507, roughly 400, 000 fewer individuals than the CBS census population on Jan 1, 2020. Due to data limitations, the definition of risk was treated as static. If a chronic medical condition was recorded in an individual’s hospital history, it is assumed to have been present throughout the study period. We considered as chronic conditions those that had been registered in the past six months prior to the index date, which could be Jan 1, 2020, a COVID-19 hospitalization, or a positive PCR test, except for cancer which was included if registered in the past five years.

**Table 1:**
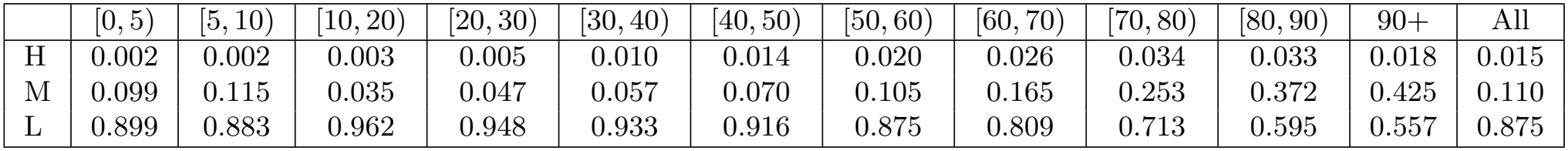
Distribution of population by risk.

As shown in Table 1, the majority of the population is at L risk, and the fraction of population at H+M risk largely increases with age, with an interesting reversal for H risk individuals aged 80+, which could be due to survivorship bias. The number of individuals at H+M risk is large, comprising 12.5% of the population, indicating that proper modeling of their role in transmission across age-risk groups is needed to both forecast disease burden and identify optimal vaccine allocation.

## 4 Model

To quantify the infection and hospitalization burden and inform optimal vaccine allocation by age-risk, we extend the models in Viana et al. (2021), Rozhnova et al. (2021), and Boldea et al. (2024) to capture heterogeneity in transmission not only by age, but also by risk. We group individuals by H,M,L risk into 11 age categories, as in Table 1.^9^

Figure 1 shows a simplified model diagram. We distinguish between two types of individuals, grouped into distinct compartment sets: compartment set 1 contains individuals who have not yet experienced a previous SARS-CoV-2 infection, or who have experienced the first SARS-CoV-2 infection but whose immunity conferred by this infection has not waned yet, and compartment set 2 contains individuals whose immunity from an infection waned and those who have been vaccinated. At the beginning, besides an initial range of exposed and infectious individuals ζ, which we assume is distributed proportionally to the population fractions by age-risk, everyone starts in the first compartment set and is susceptible (*S*^1^). They become exposed (*E*^1^) at rate *β*^1^, and then infectious (*I*^1^) after *Z* days. Infected individuals either recover without hospitalization after D days, or they become hospitalized at rate *γ*^1^, and recover at rate *δ*. The immunity conferred from this first infection wanes at rate *η*^1^, after which individuals become susceptible (S^2^) again to a new infection. In this second compartment set, they progress through the same states of disease as in the first compartment set, but they are infected at a lower rate (*β*^2^) and become hospitalized also at the lower rate (*γ*^2^), due to partial protection conferred by an infection/vaccination for both a new infection and severe disease given this new infection. Fully vaccinated individuals (two weeks after two doses of Pfizer, Moderna or AstraZeneca, or one week after one dose of Janssen) also progress to the second compartment set at the rate v. This rate is calculated to ensure that vaccines are distributed by age-risk proportional to the number of individuals in each disease status *S*^1^, *E*^1^, *R*^1^ or waned individuals yet to be vaccinated, and we assume for simplicity that infected (*I*^1^) and hospitalized (*H*^1^) individuals experience sufficient symptoms so they can be vaccinated only upon recovery. We do not allow for deaths, as death data due to COVID-19 by age-risk to infer age-risk specific death rates was not available to us.

**Figure 1:**
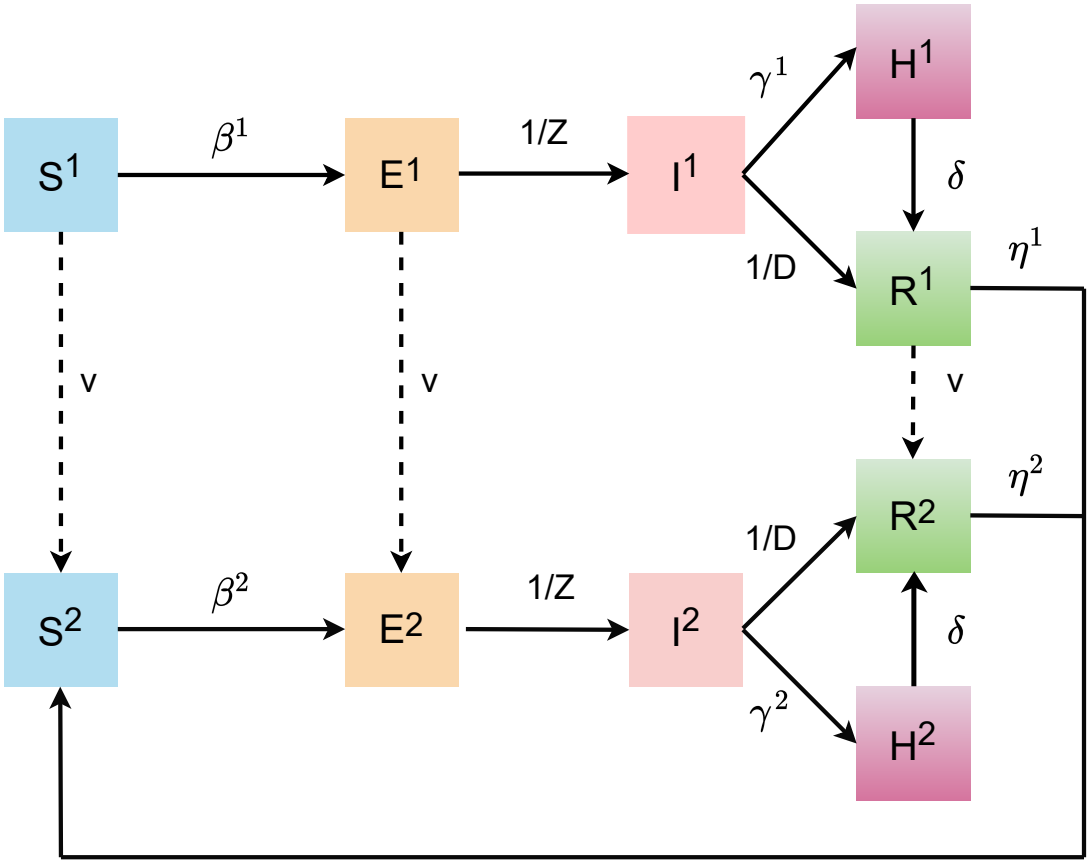
Model diagram. Superscript 1 refers to the *first compartment set*, where individuals have either not been infected yet, or their immunity from the first infection has not waned yet. Superscript 2 refers to the *second compartment set*, where the immunity conferred by a previous infection waned and/or individuals were vaccinated.

As in Boldea et al. (2024), previously infected individuals whose immunity waned and vaccinated individuals are combined into the second compartment set for parsimony reasons. For the same reasons and additionally because vaccination data are not available by dose, we do not distinguish between receiving one or two doses, and the second compartment set is defined to contain individuals who are fully vaccinated. For simplicity, population by age-risk is assumed constant throughout, and the only change in population is a flow from the first to the second compartment set.

The model is written in continuous time and detailed in Supplement S2. All the disease state variables S, E, I, R, H are indexed by age groups *i* = 1, …, *n*_*age*_, ordered from lowest to highest age group as in Table 1, with *n*_*age*_ = 11 age groups, and risk *k* = 1, …, *n*_*risk*_, where *n*_*risk*_ = 3, and k being equal to 1, 2 and 3 referring to H, M and L respectively, defined in Section 3.^10^ For simplicity, parameters that were often estimated or fixed in extant literature - *ζ, Z, D, δ* - are calibrated based on external studies, and the vaccination rate v is calculated by dividing the true number of vaccines administered by age-risk proportionally by eligible disease states in each age-risk group in the first compartment set - see Supplement S2. In contrast, the force of infection *β*^*a*^ and the hospitalization rates *γ*^*a*^, for a = 1, 2, are modeled to capture age-risk and time heterogeneity, and their parameters are estimated.

### Modeling heterogeneity in the force of infection 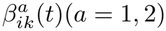

As in Boldea et al. (2024) we model it as a multiplicative function of the probability of transmission per contact for the wild-type variant - *ϵ*, the relative susceptibility of age group i relative to the oldest reference group - *f* _*ϵ,i*_, the increase in the probability of transmission per contact due to variants of concern - *voc*(*t*), where *t* is time, and the time-dependent average number of potentially virus-spreading contacts one individual in age group i has per day with all individuals in other age groups, divided by the population size in that age group 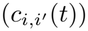^11^ and multiplied by the number of infectious individuals in those age-risk groups - λ_*ik*_(*t*). For the first compartment set, it is:

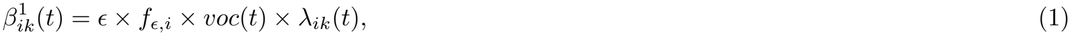

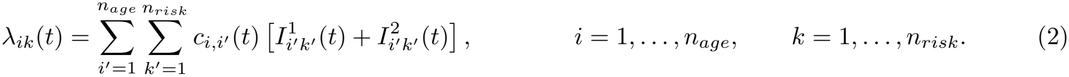

The variants of concern function *voc*(t) is taken from Boldea et al. (2024), where it is specified as gluing together a series of logistic transition functions in time, that sequentially and smoothly increase the probability of transmission with each new variant of concern. These transition functions are:

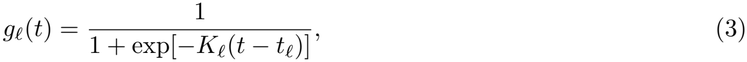

where *l* ∈ {*α,δ,o*} refers to the Alpha, Delta and Omicron variants of concern, *K*_*l*_ is the speed of transition and t_*l*_ the mid-time of transition when each new variant proportion in the sample reached 50%. Then:

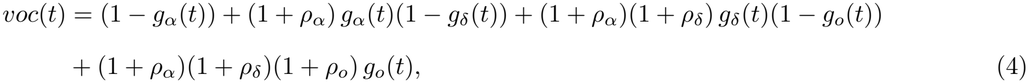

with the parameters *ρ*_*l*_,*l* ∈ {*α,δ,o*} indicating the relative increase in transmissibility of each new variant over the previous one. Parameters *K*_*l*_, *t*_*l*_ were calibrated using Dutch random samples of genetic sequencing data, and *ρ*_*l*_ based on other studies - see Boldea et al. (2024), Supplement Section 1 for details. The term λ_*ik*_(*t*) describes the network of disease spread to a particular age-risk group from all other age-risk groups, and the larger the contacts 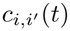, the more influential age-risk group (*i*′,*k*′) is in transmitting disease to age-risk group (i, k). For the second compartment set,

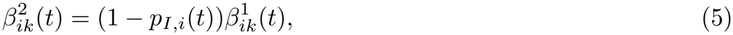

where 0 ≤ *p*_*I,i*_(*t*) < 1 is the reduction in susceptibility to the virus due to vaccination or previous infection for individuals in the second compartment set relative to those in the first compartment set. For simplicity, we refer to this parameter as “protection level against infection” due to vaccination or a previous infection.

The susceptibility parameters *ϵ, f*_*ϵ,i*_ will be estimated in this study. We assume that the susceptibility parameters *ϵ, f*_*ϵ,i*_ are not risk-specific, as evidence for this is limited.^12^

### Modeling the hospitalization rates 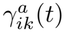

Let 0 ≤ *p*_*H,i*_(*t*) < 1 be the reduction in hospitalization rate due to vaccination or previous infection, conditional on being infected, for individuals in the second set of compartments relative to those in the first set of compartments. We refer to this parameter as the “protection level” against hospitalization due to vaccination or previous infection. Hence, we specify the hospitalization rates in the second compartment set as:

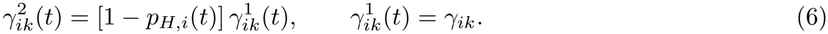

The hospitalization rates in the first compartment set are modeled as *γ*_*ik*_ = *f*_*γ,ik*_ × *γ*_*i*_, where *γ*_*i*_ are the age-specific hospitalization rates in the L risk groups, and *f*_*γ,ik*_ is the relative age-risk specific increase in hospitalization rates in the H+M risk groups relative to the L risk group - so *f*_*γ,i*3_ = 1, with *k* = 3 denoting the L risk group. Parameters *γ*_*i*_ and *f*_*γ,ik*_ will be estimated from the data.

The time-varying protection levels *p*_*I,i*_(*t*) and *p*_*H,i*_(*t*) are calibrated similarly to Boldea et al. (2024), except that the waning is age-specific. Recall that *g*_*δ*_(*t*) is the transition function for the Delta variant and let

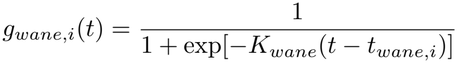

be the age-specific logistic transition functions with which the protection conferred by vaccines wanes from 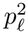 to 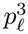. Then:

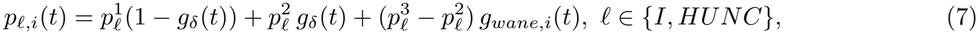

where *l* = HUNC refers to the unconditional protection levels against hospitalizations. This specification reflects the fact that the protections conferred by both vaccines and a previous infection 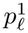 decline with the Delta variant to 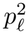, and they further wane over time to 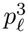. Note that due to the model structure and data limitations, it is not possible to take into account individual or risk-specific waning, and therefore we only allow for age-specific heterogeneity in waning, with *t*_*wane,i*_ chosen as the time 50% of the vaccines in each age group were administered. Parameters 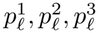 and *K*_*wane,i*_ are calibrated as described in Section 6.

The protections against hospitalizations conditional on infection are calculated as:

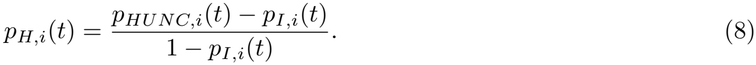

### Modeling waning rates *η*^1^(*t*), *η*^2^(*t*)

The waning rate from a previous infection in the first compartment set is modeled as decreasing from *η* _*A*_ to *η* _*B*_ with the transition function to Omicron, while waning in the second compartment set rises from no waning to *η*_*B*_ during Omicron.

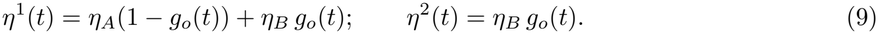

The parameters *η*_*A*_, *η*_*B*_ are calibrated as described in Section 6.

## 5 Data

To estimate the model in Section 4, we employ the following data from Feb 27, 2020 until December 26, 2021: (a) 6 survey rounds from the PiCo (PIENTER Corona) study conducted by RIVM on contacts by age, pre-pandemic and in 2020-2022, to calculate average contacts in the network 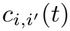 similarly to Backer et al. (2024); (b) 6 serology testing rounds from Spring 2020 until the end of 2021, comprising the PiCo surveyed individuals, from which the fraction of individuals previously infected or vaccinated by age - in rounds 1 and 3 - and by age-risk - in the other rounds - were estimated, corrected for representativeness in the Dutch population, and used as data in model fitting; (c) CBS administrative data on population by exact age, and by sex at birth, used to adjust contacts for population representativeness within each age group; (d) CBS administrative data on weekly hospitalizations and weekly vaccinations by age-risk.

Data collection and cleaning for (c) and (d) were carried out within a dedicated remote access research environment of CBS. Within the research environment, data were linked at individual level from the Population Registry (PR), Dutch Hospital Discharge Registry (DHDR) and COVID-19 vaccination registry (CIMS). The PR contains information from all inhabitants of the Netherlands. From the PR, age was extracted. From the DHDR, data were extracted on date of hospital admission and discharge, and diagnosis during admission. Diagnoses are registered according to the International Statistical Classification of Diseases and Related Health Problems, 10^th^ revision (ICD-10) of the WHO.^13^ CIMS contains information about COVID-19 vaccines administered in the Netherlands, for individuals who gave permission to be registered in the Dutch national vaccine registry. For the primary vaccine series, which is the only data we use in the estimation, 93% gave permission. From CIMS, the date of COVID-19 vaccine administration and the type of vaccination were extracted.

### 5.1 Population Data

The population, which for simplicity we assume to be constant throughout the estimation period, is set equal to 17, 081, 507, the total number of individuals linked in the CBS administrative data to a risk condition based on their hospitalization records.

### 5.2 Contact matrices

The contact survey data is described in Backer et al. (2024) and contains a large pre-pandemic survey (R0) conducted in 2016-2017 - see Verberk et al. (2019) - comprising 8, 179 individuals across all age categories mentioned above, selected as a representative sample of the population from the Personal Records Database (BRP). Of these participants, 80% were invited for the first round of the PIENTER Corona (PiCo) survey, and they were reinvited every few months, in 10 additional survey rounds - Vos et al. (2021a,b), Vos et al.(2024), of which we use only 7, discarding round 7-8 and the last set of contacts in Summer 2023, as our vaccination analysis focuses on fall seasons, where hospitalization planning becomes critical. The survey population in rounds 2 and 6 was supplemented with a new random selection from the BRP, who were then also invited in subsequent rounds. Further summary statistics by survey and age are available from Backer et al. (2024), Table 1.

In these surveys, individuals were asked their age, sex, and the number of unique individuals they come into close contact with per day, for example through talking face-to-face, touching, or doing sports. In some rounds, they were also asked to declare whether they have one of the following conditions: asthma, lung disease, liver disease, immunodeficiency, cancer, spleen or renal disease, cardiovascular disease, neurological disorders, organ failure, obesity. Comparing with the classification into H/M risk in Section 3, it becomes evident that the survey questions related to disease were designed to reproduce the conditions used in the Dutch Health Council classification, but are insufficient to discriminate between H and M risk. Therefore, Like Backer et al.,(2024), we group them into high-medium and low risk. Table 2 shows the sample size in each survey, percent participants at risk, survey times, and in which period the contacts from each survey are used in the model.

**Table 2:** PiCo contact surveys. Shown: survey round, sample size after data cleaning, the minimum, maximum, mean and median time each survey was administered, and the period over which contacts for each survey are implemented in the model. L1-L3 and SLD1-SLD2 refer to the 3 lockdown, respectively 2 semi-lockdown periods illustrated in Figure S1, PRE to the period from the first confirmed case to the first lockdown, and REL1-REL3 to three periods in which measures were relaxed. “Vaccination scenarios” indicates that survey R9 was only used to identify the optimal vaccination coverage and allocation by age-risk, and for forecasts.

| Rd. | Size | Min. time | Max. time | Mean time | Median time | Model use |
|---|---|---|---|---|---|---|
| R0 | 5768 | 02/2016 | 10/2017 | - | - | PRE: 27/02/2020-15/03/2020 |
| R1 | 2594 | 30/03/2020 | 13/05/2020 | 21/04/2020 | 02/04/2020 | L1: 16/03/2020 - 10/05/2020 |
|  |  |  |  |  |  | L2: 01/12/2020 - 28/12/2020 |
|  |  |  |  |  |  | L3: 05/12/2021 - 26/12/2021 |
| R2 | 6704 | 08/06/2020 | 10/08/2020 | 10/07/2020 | 13/06/2020 | REL1: 11/05/2020 - 15/09/2020 |
| R3 | 6086 | 21/09/2020 | 17/12/2020 | 04/11/2020 | 27/09/2020 | SLD1: 16/09/2020 - 30/11/2020 |
| R4 | 5912 | 10/02/2021 | 02/10/2021 | 22/03/2021 | 16/02/2021 | REL2: 30/12/2020 - 04/05/2021 |
| R5 | 5231 | 14/06/2021 | 19/08/2021 | 17/07/2021 | 22/06/2021 | REL3: 05/05/2021 - 29/10/2021 |
| R6 | 8144 | 31/10/2021 | 20/01/2022 | 10/12/2021 | 10/11/2021 | SLD2: 30/10/2021 - 05/12/2021 |
| R9 | 5248 | 29/10/2022 | 09/01/2023 | 04/12/2022 | 08/11/2022 | Vaccination scenarios |

To take into account how contacts varied over time with interventions, we associate each survey with a given non-pharmaceutical intervention regime defined and motivated through examination of Google and train mobility data in Boldea et al. (2024), Supplement Figure S19, reproduced for simplicity in Figure S1 along with their model use. In this figure, the dotted lines contain the timing of the interventions, and the solid lines the duration of regimes in

Boldea et al. (2024). Unlike Boldea et al. (2024), we input contacts in each survey over a given period and keep them fixed over those periods defined by the length of most non-pharmaceutical intervention regimes. Surveys exclusively covering the second and the third lockdown regimes are not available, and for those, we assume the lockdown contacts are the same as in the first lockdown. The last column of Table 2 shows the periods for which the contacts calculated from a given survey were imposed in the model. Round R9, Fall 2022, the last Fall survey available, where all restrictions were lifted, is used to identify the optimal vaccine coverage and allocation across age-risk groups.

To calculate contacts, as in Backer et al. (2024), we first group the population into risk (H+M), based on whether they declared one of the conditions listed in the questionnaire, and L risk, if they did not. However, for some survey rounds, participants were not asked questions about their disease status. For most of them, we imputed their risk status from the first round where this information was available, but there were a few remaining participants without information on risk. To not further distort sample representativeness, we imputed the risk for these individuals by sampling at random from the risk classifications available for all other participants in the same survey round, same gender and same age group. A few of these participants for which risk was imputed by resampling appear in more than one survey round. To achieve an unambiguous risk classification for these individuals, we considered the first imputed risk classification as the true one for all subsequent rounds in which they participated. We did not include the low vaccination cohort (known as the “Bible belt” region) in the calculation of our contact matrices, as they are not representative of the population. We also symmetrized contacts.^14^ We then correct for population representativeness by exact age within an age group, by sex, and by the day of week on which participants responded to the survey. The contacts differ from Backer et al. (2024) only in that we adjusted for population representativeness by the pre-pandemic population data, and not by a changing population, as it would be inconsistent with the model which assumes for simplicity no births and deaths.

Figure 2 and Supplement Figure S2 show that the contacts are not statistically different across risk groups within each age group, with a minor exception for small children in Fall 2022, which is unlikely to change our results as it refers to a very small population at H+M risk. Therefore, we recomputed contacts by age only, assuming that the number of contacts per participant is the same for all risk groups within an age category. Absent further information, we also assumed that the contacts per participant in age brackets [80, 90) and 90+ are the same. The main implication of assuming the same contacts across risk groups within an age category is that the model-predicted number of infections per their respective population will be the same, apart from some minor differences due to randomness used in fitting the data.

**Figure 2:**
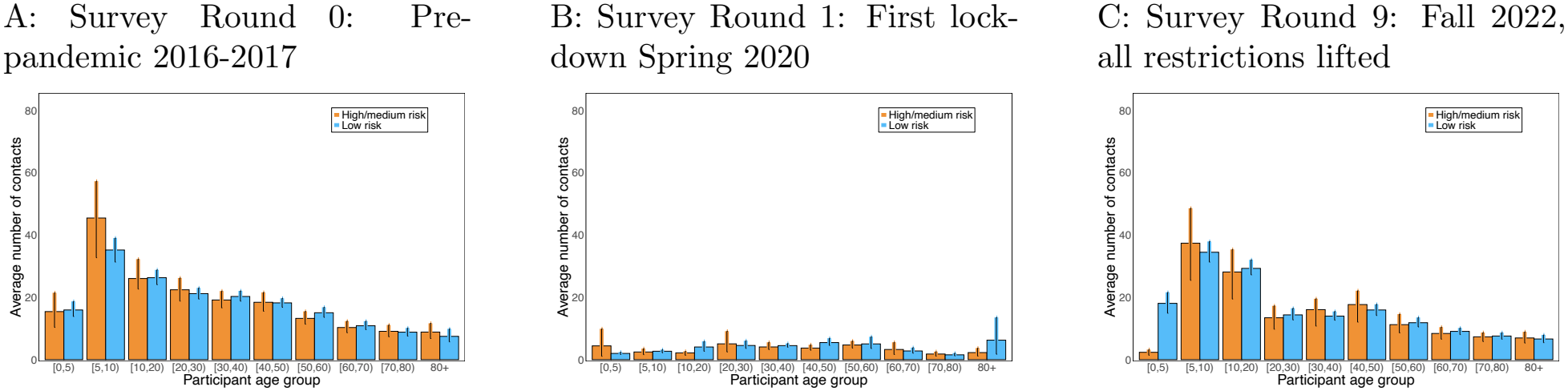
PiCo Survey Rounds 0, 1 and 9: daily contacts of participants by age and risk group, with confidence intervals computed via resampling at the participant level.

#### Hospitalization data

We use the CBS data which contains weekly new hospitalizations for H, M and L risk groups, in age groups [0, 5), [5, 10), [10, 20), …, [80, 90), 90+ from the beginning of the pandemic 27 Feb 2020 (week ending Mar 1, 2020) until the end of Dec 2021 (week ending Dec 26, 2021), for a total of 96 weeks. A COVID-19 hospitalization was defined as an admission to the hospital longer than 24 hours by date of admission, with COVID-19 as: (a) the primary diagnosis with ICD-10 codes U071, U072, or U109, or (b) a secondary cause combined with respiratory illness (ICD-10 J codes). However, due to confidentiality reasons, the data is reported only if there are more than 10 hospitalizations in each age-risk group in a particular week, else data is combined into multiple risk groups and sometimes also across age groups. This yields a lot of missing data, as shown in Table S2. Therefore, we combine the hospitalization data by risk into H+M risk, and into age categories [0,40), [40,60), [60,80) and 80+, yielding for H+M risk sample sizes: *n* = 40 for [0, 40), *n* = 72 for [40, 60), n = 80 for [60, 80), and n = 73 for 80+.^15^

We supplement this data with publicly available RIVM Dashboard weekly new hospitalizations by age groups [0, 10), [10, 20), …, [80, 90), 90+.^16^ This additional data (*n* = 960) helps identify hospitalization rates for low risk in all age groups *γ*_*i*_, and for H+M risk we estimate a relative increase *f*_*γ,ik*_ that is grouped exactly as the data, into 4 age categories.^17^ Since the CBS data almost always reports in all age categories except [0, 10) the sum of new hospitalizations by risk, we compared it to the RIVM Dashboard data. Figure S3 shows that the two datasets closely align, with minor discrepancies - for example, in the last few weeks, the CBS data was not complete at the time of extraction. Therefore, we used the RIVM Dashboard data to fit the age-specific sum of weekly hospitalizations across risk groups, and the CBS data to fit weekly hospitalization rates for H+M risk groups by the four age categories mentioned above - see also Supplement Table S2 for data availability by finer age groups.

#### Vaccination data

The CBS vaccination data is available weekly for the same period as the hospitalization data but this time by H, M and L risk groups, in all age categories. Because our model is run daily - but fitted to weekly data - we distribute the vaccines within a week equally across the seven days of the week. A plot of the cumulative vaccinations per population in different age-risk groups is in Figure S4. Since boosters were administered only at the end of the sample, we ignore their effect in the model and estimation.

#### PiCo serology survey data

The same individuals in the PiCo survey were tested in rounds 1-6 for antibodies against SARS-CoV-2 - see Supplement Table S3 for number of participants and median survey time. Using the same methods as in Vos et al.(2021b) and Vos et al. (2024), we computed seroprevalence estimates (percentage of individuals in the sample who had antibodies due to a previous infection or vaccination) in all age groups - except for [80, 90) and 90+ which were grouped due to small sample sizes. The estimates - along with their 95% confidence intervals for rounds 2 and 4-6 - were computed taking into account the survey design with clustering at municipality level, and corrected by weighting sociodemographic characteristics - age, sex, ethnic background and urbanization degree - to match the CBS data on the total Dutch population of 1 January 2020.^18^

We subsequently used these estimates as data to fit in the model, using median survey time minus 14 days to allow for seroconversion. The number of surveyed individuals along with median survey time is listed in Table S3.^19^ In survey rounds 2 and 4-6, for age categories 40+, we also computed seroprevalence, by L risk and H+M risk, with the same risk classification as for the contact data. In survey rounds 1 and 3, whose data are freely available from Rozhnova et al. (2021), participants were not asked their risk status, so we used these rounds to fit model seroprevalence by age group only. During survey 5, a large share of the sample participants were vaccinated with one dose, and therefore are already reported to have antibodies due to this first dose. However, our model can only consider full vaccination, with two doses in the case of Pfizer, Moderna and AstraZeneca vaccines, and one dose in the case of the Janssen vaccine, because we do not have vaccination data broken down by doses. Therefore, we do not expect a good fit to seroprevalence data in survey round 5. In total, we have *n* = 90 seroprevalence estimates, which are informative for identifying the susceptibility parameters *ϵ, f*_*ϵ,i*_. However, due to the small sample size, the relative susceptibility parameters *f*_*ϵ,i*_ were grouped as follows: equal to 1 for the reference group aged 60+, and grouped for ages [0, 20) and [20, 60). This grouping was chosen because it was shown to be sufficient for internal validity in Rozhnova et al. (2021), which used hospitalization Dashboard data grouped by age only.

## 6 Estimation results

### 6.1 Estimation methods

The model in section S2 is written in continuous time but the data is weekly, while the calibrated parameters that represent durations are in days. Therefore, we (1) solve the ordinary differential equations of the model daily using the Runge-Kutta RK4 approximation; (2) we propagate the model until the end of each week; (3) at the end of each week, we update the parameter estimates and the model variables using filtering techniques, where parameters are treated as state variables with constant transition function, and updated together with the rest of the state variables weekly (a practice known as data augmentation).

We allow for two sources of randomness: (1) data uncertainty via an additive error for weekly hospitalizations and seroprevalence estimates; (2) parameter uncertainty. Since filtering is typically used to calculate the likelihood when some variables are unobserved and exhibit randomness on top of data uncertainty, it is not strictly needed in our setting, and other methods such as Bayesian estimation or likelihood optimization can be employed. However, the ensemble adjustment Kalman filter (EAKF) we employ with treating the parameters as state variables (known as data augmentation) is computationally attractive as it does not require optimization, and it produces closed-form posteriors for all parameters (18) and state variables (330) after each observation, allowing for quick experimentation with grouping parameters and model specifications.^20^

The EAKF was first introduced in Anderson (2001) to allow efficient assimilation of data in large state-space models, and was demonstrated to produce accurate results with data augmentation - Li et al. (2020), Pei et al. (2021) and Canfora et al. (2026). This filter is a compromise between the Kalman filter, which assumes model linearity and normality of errors, but which cannot perform data augmentation in its original form, and the particle filter, which allows for model nonlinearity and non-normal errors, but typically collapses in high dimensions - Bengtsson et al. (2008). A detailed description of the algorithm employed for this filtering, with data augmentation, is provided in Boldea et al. (2024).

The method we employ allows us to update either all variables and parameters with each incoming observation or only some of these. A data inspection reveals that the observed variables most similar for hospitalization and seroprevalences by age are adjacent age categories, and not distant ones. Therefore, we update all the variables in all risk groups in the first and second compartment sets only based on their adjacent age categories. For *t* = 0, the priors are obtained by drawing 300 ensemble draws uniformly on a Latin Hypercube, to visit all areas of the prior space. For *t* ≥ 1, the posteriors at t − 1 become the priors at t - after being variance inflated to avoid filter collapse, and completing the transition equation. Through the EAKF, the model-implied hospitalizations - denoted by *H*_*ik*_(*t*) in Section S2 and summed either by the 11 age groups *i* or by risk *k*=H+M and 4 age groups - are matched to the hospitalization data. The model-implied seroprevalences is calculated by summing over susceptible individuals in the first compartment set 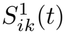 in various age groups *i* and by risk *k*=H+M or L to match the seroprevalence data availability in each survey, dividing these sums by the total population sizes over which each sum was taken, and subtracting it from 1. The corresponding fractions contain individuals who have been exposed to the virus in different disease states (where, as previously explained, we allow for 14 days from being exposed or infected to seroconversion), or who have antibodies due to vaccination, and these model-implied fractions are matched to (updated with) the corresponding seroprevalence data.

The EAKF requires specifying the variance of each series. As the variance of hospitalizations increases with its level, we set it equal to the maximum of 4 and the level of observed hospitalizations in each period by age or age-risk, similarly to Boldea et al. (2024). For the seroprevalence estimates in rounds 2 and 4-6, we had 95% CI available, from which we inferred their variance as follows: we fitted a bivariate mixture of normal distributions to match the estimates and their 95% CI. From there, based on the mean estimates, we obtained through draws from this distribution the variance estimates. For rounds 1 and 3 of seroprevalence we imputed a variance that matches the ratio of mean to variance in these rounds to that of round 2 L risk individuals by age.

The algorithm for fitting the model to the data is as follows: (a) retrieve posteriors at week *t* − 1; if *t* = 1, retrieve parameter priors; (b) variance inflate each ensemble draw with a chosen factor of 1.1, to prevent the filter from collapsing, but only for states and parameters that are updated via EAKF, and not for the states calculated as remainders; (c) integrate the SEIRHS model over RK4, run it for all days of the week, and obtain the end-of-week priors for each variable; (d) update observed state variables with each data stream: hospitalizations by age, by age and H+M risk, seroprevalence by age, seroprevalence by age-risk; (e) for each observed variable update, update neighboring unobserved states (of adjacent age) based on their covariance with observables, and all parameters; (f) do so for the two hospitalization data series, and the seroprevalence estimates when available; (g) update other disease states such as recovered as remainders; (h) if parameter posteriors are out of their prior bounds, redistribute them with a small variance (0.001) inside the bounds; (i) *t* = *t* + 1; stop if *t* = *T*.

### 6.2 Calibrated parameters

The parameters that were calibrated (fixed) are listed in Table 3 along with their calibration source.

**Table 3:**
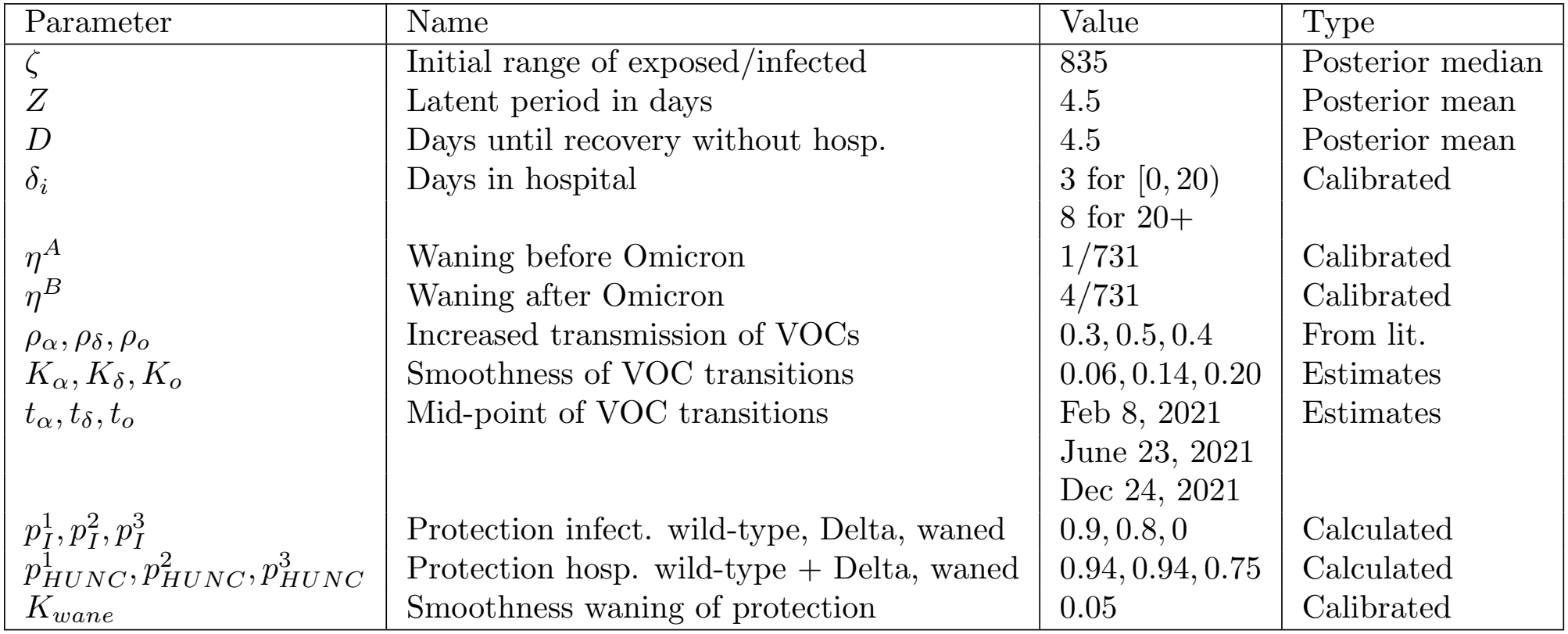
Calibrated parameters. VOC stands for variants of concern. The sources are Rozhnova et al. (2021) for the first parameter *ζ*, and Boldea et al. (2024) for the rest, except for *η*^*A*^, which is set to allow for waning after two years to ensure validity against external seroprevalence data in PiCo Survey 6. The column “Type” stands for how they were retrieved from these studies.

| Parameter | Name | Value | Type |
|---|---|---|---|
| *ζ* | Initial range of exposed/infected | 835 | Posterior median |
| *Z* | Latent period in days | 4.5 | Posterior mean |
| *D* | Days until recovery without hosp. | 4.5 | Posterior mean |
| *δ*<sub>*i*</sub> | Days in hospital | 3 for [0, 20) | Calibrated |
|  |  | 8 for 20+ |  |
| *η*<sup>*A*</sup> | Waning before Omicron | 1/731 | Calibrated |
| *η*<sup>*B*</sup> | Waning after Omicron | 4/731 | Calibrated |
| *ρ*<sub>*α*</sub>, *ρ*<sub>*δ*</sub>, *ρ*<sub>*o*</sub> | Increased transmission of VOCs | 0.3, 0.5, 0.4 | From lit. |
| *K*<sub>*α*</sub>, *K*<sub>*δ*</sub>, *K*<sub>*o*</sub> | Smoothness of VOC transitions | 0.06, 0.14, 0.20 | Estimates |
| *t*<sub>*α*</sub>, *t*<sub>*δ*</sub>, *t*<sub>*o*</sub> | Mid-point of VOC transitions | Feb 8, 2021 | Estimates |
|  |  | June 23, 2021 |  |
|  |  | Dec 24, 2021 |  |
| *p*<sup>1</sup><sub>*I*</sub>, *p*<sup>2</sup><sub>*I*</sub>, *p*<sup>3</sup><sub>*I*</sub> | Protection infect. wild-type, Delta, waned | 0.9, 0.8, 0 | Calculated |
| *p*<sup>1</sup><sub>*HUNC*</sub>, *p*<sup>2</sup><sub>*HUNC*</sub>, *p*<sup>3</sup><sub>*HUNC*</sub> | Protection hosp. wild-type + Delta, waned | 0.94, 0.94, 0.75 | Calculated |
| *K*<sub>*wane*</sub> | Smoothness waning of protection | 0.05 | Calibrated |

### 6.3 Estimated parameters

As discussed in Section 5, we estimate 3 susceptibility parameters, 11 hospitalization rates for low risk individuals, and 4 relative hospitalization rates for H+M risk relative to L risk. The uniform priors for the parameters were chosen based on posterior 95% credible intervals from Rozhnova et al. (2021), except for those on the relative hospitalization rates in H+M risk groups, which are chosen as *U* [1, 6]. The parameter posterior distribution are plotted over their prior range in Section S4.1, indicating that the posteriors are tight and well identified with the grouping we employed and given the other parameter calibrations.

The parameter posterior mean and 95% credible intervals (CrI) are listed in Table 4. We estimated the lower age groups to be less susceptible to infection than the higher age groups, in line with findings in Rozhnova et al. (2021), Viana et al. (2021) and Boldea et al. (2024).

**Table 4:** Parameter estimates: posterior means and 95% CrI. Superscripts ^*^ indicate relative susceptibilities to age group 60+, and ^* *^ that parameters were multiplied by 10, respectively. The 2.5% and 97.5% refer to the lower and upper bound of the 95% posterior CrI. Hospitalization rates for low risk are γ_*i*_, relative hospitalization rates are *f*_γ,*ik*_, and hospitalization rates for high/medium risk are *f*_*γ,ik*_ × *γ*_*i*_.

| Susceptibility |  |  |  |  |  |  |  |  |  |
| Age | [0, 20)<sup>*</sup> |  |  | [20, 60)<sup>*</sup> |  |  | 60+<sup>**</sup> |  |  |
|  | Mean | 2.5% | 97.5% | Mean | 2.5% | 97.5% | Mean | 2.5% | 97.5% |
|---|---|---|---|---|---|---|---|---|---|
|  | 0.212 | 0.174 | 0.245 | 0.461 | 0.400 | 0.516 | 0.127 | 0.119 | 0.137 |
| Hospitalization rates |  |  |  |  |  |  |  |  |  |
| Risk | Low risk<sup>**</sup> |  |  | High/medium risk<sup>**</sup> |  |  | Relative |  |  |
| Age | Mean | 2.5% | 97.5% | Mean | 2.5% | 97.5% | Mean | 2.5% | 97.5% |
| [0, 5) | 0.002 | 0.001 | 0.003 | 0.008 | 0.002 | 0.010 | 3.496 | 2.979 | 3.977 |
| [5, 10) | 0.002 | 0.001 | 0.003 | 0.006 | 0.003 | 0.010 | 3.496 | 2.979 | 3.977 |
| [10, 20) | 0.001 | 0.001 | 0.002 | 0.004 | 0.003 | 0.007 | 3.496 | 2.979 | 3.977 |
| [20, 30) | 0.003 | 0.003 | 0.004 | 0.012 | 0.010 | 0.013 | 3.496 | 2.979 | 3.977 |
| [30, 40) | 0.008 | 0.007 | 0.008 | 0.028 | 0.023 | 0.031 | 3.496 | 2.979 | 3.977 |
| [40, 50) | 0.017 | 0.015 | 0.019 | 0.048 | 0.041 | 0.057 | 2.818 | 2.562 | 3.209 |
| [50, 60) | 0.039 | 0.033 | 0.043 | 0.111 | 0.094 | 0.130 | 2.818 | 2.562 | 3.209 |
| [60, 70) | 0.055 | 0.051 | 0.057 | 0.211 | 0.189 | 0.243 | 3.860 | 3.452 | 4.392 |
| [70, 80) | 0.098 | 0.089 | 0.101 | 0.378 | 0.332 | 0.431 | 3.860 | 3.452 | 4.392 |
| [80, 90) | 0.124 | 0.109 | 0.144 | 0.492 | 0.405 | 0.569 | 3.974 | 3.063 | 4.606 |
| 90+ | 0.114 | 0.098 | 0.139 | 0.449 | 0.339 | 0.542 | 3.974 | 3.063 | 4.606 |

As expected from other studies, we find an almost steady doubling of hospitalization rates with age until 70+, after which we see the hospitalization rates are similar.^21^ This is also mirrored in a steady increase in hospitalization rates in H+M risk groups by age, which seems to slightly reverse around 80+, possibly due to survivorship bias. Also note that in the range 20-60 years of age, a H+M risk individual in one age category is very similar to a L risk individual in the adjacent higher age category in terms of hospitalization rates, indicating that it may be possible to compensate low vaccination in higher age groups by higher vaccination rates in the H+M risk age groups just below that.

The data fit to each data stream, plotted in Section S4.2, indicates a good fit in most ages and for most seroprevalence data, except for survey 5, where, as mentioned, the measured seroprevalence data does not correspond to the model seroprevalence definition due to not modeling the effect of one vaccination dose.

### 6.4 Infections and hospitalization burden by age and risk

#### Infections

Figure 3 Panel A shows model estimated infections in a given age-risk group divided by the population of that age-risk group from the beginning of the pandemic until end of December 2021. The estimated infections per population are similar across all risk groups within an age category, which is not surprising, as in a fully deterministic model and without any vaccination differences, they would be equal, as we assumed that all infection parameters and contacts are equal across these groups within an age category. The small differences are purely due to vaccinating H+M risk groups earlier or later and to randomness.

**Figure 3:**
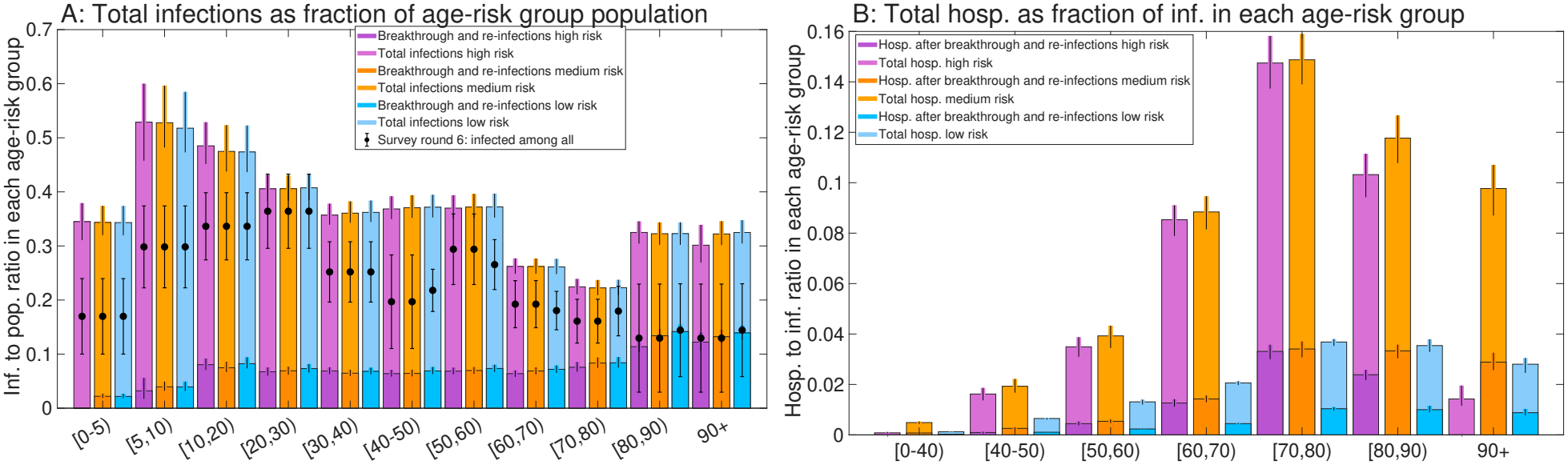
**Panel A** displays estimated cumulative infections *including re-infections* until end of 2021, divided by the population in each age-risk group, together with PiCo Survey Round 6 seroprevalence estimates of infected among the whole population, the hold-out data used for model validation, and 95% confidence intervals (breakdown into [80, 90) and 90+, as well as across H+M in all ages and across H+M and L below age 40 was not known, and the estimates are assumed equal). **Panel B** displays estimated cumulative hospitalizations divided by cumulative infections in each age group until end of 2021. Darker colored bars refer to the posterior means in the second compartment set, and lighter colored to the posterior means in both compartment sets. The vertical black lines depict the 95% CrI.

We find that infections are higher in younger age groups except the very young, despite their lower estimated susceptibility to infection over the sample period used in model fitting. This is due to contacts being substantially larger in these age groups - see Figure 2. Figure 3 Panel A also shows that the hold-out (not used in model fitting) seroprevalence estimates of percentage of individuals infected - whether vaccinated or not - from the last PiCo survey round follow roughly the same shape across age groups, and are all below our estimates of percentage of infections in each age category, indicating that reinfections did occur over the two years and lending external validity to our estimates.

#### Hospitalizations

Figure 3 Panel B shows estimated hospitalizations divided by estimated infections in each age-risk group, for the same period as Panel A, combining those aged [0, 40) due to low number of hospitalizations in these age groups. The results mirror the estimated hospitalization rates which increase with age. We find that the high and the medium risk groups have similar hospitalizations per number of infections in all age categories except the oldest, as expected since they are treated similarly in the model. We find that the number of hospitalizations per infection is also at least twice as high for H+M risk groups in all age categories.

We also find that the hospitalizations per infections are similar in the [60, 70) and [80, 90) aged H+M risk groups, suggesting that large reductions in hospitalizations could be achieved by vaccinating [60, 70) individuals. However, Figure 3 also shows that hospitalization to infection ratios for H+M individuals aged [50, 60) are similar to those of L risk individuals aged 70+, indicating that a large number of hospitalizations could be averted by also vaccinating these individuals.

## 7 Optimal vaccine uptake by age and risk

This section is structured as follows. In Section 7.1, we modify the model post-pandemic and run an out-of-sample prediction check to validate our model against the latest available hospitalization and vaccination data. Section 7.2 explores the effects of vaccinating differentially by age, by risk and by age-risk, showing the benefit of vaccinating differentially by age-risk. This section operates with a coarse grid of possible vaccine allocations. Section 7.3 uses a large-scale grid to retrieve the optimal vaccination by age-risk, and performs sensitivity analysis. The forecasted cumulative infections and hospitalizations by age-risk, based on the optimal vaccination scheme retrieved, are discussed in the same section.

### 7.1 Projections and an out-of-sample validity check

The parameter posterior distributions obtained in the previous section are used to simulate forward vaccination scenarios. We employ the same model as in Figure 1 and Section S2, but with a few modifications to account for post-pandemic transmission and hospitalizations.

First, we keep the two compartment sets, but their meaning changes: the first one now includes individuals who were previously infected or vaccinated or both, assuming all the population falls into one of these categories before the new vaccination round. The second compartment set contains all individuals vaccinated at the new vaccination round; we assume for simplicity that all vaccines are administered at the beginning of the season all at once, and we vary the coverage rates by age, risk and age-risk groups. Second, we introduce protection levels in both compartment sets based on the latest available estimates.

For the first compartment set, we multiply *β*^1^, the force of infection, with (1 − *p*_*I*,0_), where *p*_*I*,0_ = 0.36, according to Stein et al. (2023) which does not differentiate by age or risk, to indicate remaining protection from previous infection, estimated in the survey at 40 weeks after a previous infection. We assume everyone was previously infected at least once. Since data is not available to differentiate how much remaining protection each age-risk group has since the previous infection, we assume they all have the same protection. We also introduce in this compartment set an (unconditional) protection level from a previous infection against hospitalization, *p*_*HUNC*,0_, which we set to 0.835, following Niessen et al. (2024) - averaging the two protection levels they find against hospitalization - 78% before boosting in Mar-July 2021, and 89% after boosting in Oct 2021 - Jan 2022. From this unconditional protection, conditional ones are derived with the same formula as for the estimation section, and multiplied with the hospitalization rates in the first compartment set.

The second compartment set benefits from higher protection against infection due to vaccination (or immunity from a previous infection, in scenarios where we allow this). Following RIVM (2024), which gives estimates of additional protection against infection and hospitalization for 2023-2024, compared with a population previously infected or vaccinated, the additional protection for infection of a vaccine is 37% in people aged below 60, and 51% in those above 60. Therefore, the total protection against infection in the second compartment set, multiplying the original force of infection *β*^1^ - and not the one given protection from a previous infection - is *p*_*I,i*_(*t*) = 1 − (1 − 0.37)(1 − 0.36) = 0.5968 for individuals aged [0, 60), and 1 − (1 − 0.51)(1 − 0.36) = 0.6864 for those aged 60+. The additional protection against hospitalization is taken from RIVM (2024), 63% for individuals below 60; for those [60, 80) years old, protection is 73% for H risk groups, and 67% for M+L risk groups, while for those 80+, it is 64% for H+M risk groups, and 69% for those in L risk groups. Similarly to the protection against infection, we calculate from these the unconditional protection against hospitalization p_*HUNC,i*_(t), which are, in the same order as above: 0.9389 for [0, 60), for [60, 80) they are 0.9555 for H risk and 0.9456 for M+L risk, while for 80+, they are 0.9406 for H+M risk, and 0.9488 for L risk.

We impose further assumptions. First, we assume that the new variants are equally transmissible to the original Omicron BA.1 variant. Second, we assume all vaccines are administered before the season starts. Third, we set the initial range of infected and exposed individuals to 750, in the absence of good estimates, thus assuming we start projections when a large wave is not yet imminent. Fourth, we do not allow for waning from an infection acquired within the season we are forecasting, or from vaccination at the beginning of this season, due to considering only a short period of 24 weeks. The last two assumptions are relaxed in Section 7.3.

The current vaccination recommendation in the Netherlands is for all individuals aged 70+, for H+M risk adults aged [50, 70), and for H risk for younger age groups. However, the latest available data on vaccine uptake by age-risk from 2023-2024 was based on broader recommendation criteria, where children and adolescents at H risk, and all individuals aged [20, 60) in H+M risk groups were recommended a vaccine.

We obtained the 2023-2024 vaccination data from RIVM (2024), Figure 2.1 and 2.3, and from there imputed vaccine coverage by age and risk. The results of this imputation are in Table 5.

**Table 5:** Vaccination coverage Fall 2023 - Spring 2024. Data on finer age categories and for ages [0, 20) is not available, and we set the latter to zero.

| Age/Risk | High | Medium | Low |
|---|---|---|---|
| [0, 20) | 0 | 0 | 0 |
| [20, 50) | 0.06 | 0.03 | 0.01 |
| [50, 60) | 0.15 | 0.09 | 0.05 |
| [60, 70) | 0.46 | 0.39 | 0.36 |
| [70, 80) | 0.65 | 0.61 | 0.60 |
| 80+ | 0.68 | 0.62 | 0.63 |

With this vaccination coverage, we project the national weekly new hospitalizations over 24 weeks, and check whether projected cumulative hospitalizations match those reported in 2023–2024, the latest data available, when there was only one wave. We obtain a mean estimate of cumulative hospitalizations of 7, 179 (95% CrI [0, 28, 777]), which is close to 7, 279, the reported total hospitalization data from 1 Sep 2023 to 28 Feb 2024, lending out-of-sample external validity to our projections.

### 7.2 Scenarios of vaccinating differentially by risk, by age, or by age-risk

An exhaustive search over all possible combinations of vaccination coverage across age and risk groups is computationally prohibitive, particularly when coverage is allowed to vary at fine resolution. We therefore first perform a series of grid searches over a restricted set of plausible vaccination scenarios which consider reasonable coverages by age-risk defined based on Table 5. The purpose of these analyses was not to identify the optimum directly, but to demonstrate that it is beneficial to vaccinate differentially by age-risk, as combinations of those yield the lowest cumulative hospitalizations over a season.

Throughout the rest of the paper, we impose three constraints. First, we do not allow individuals aged [0, 20) to be vaccinated, as the effective vaccination rate was almost zero in this age group post-pandemic, and it is unrealistic to assume this outcome can be overturned in the near future. Second, the remaining age categories are aggregated into four groups, [20, 50), [50, 60), [60, 70), and 70+, and the H+M risk groups are assumed to have equal vaccination rates within an age group to reduce computational burden. Third, we constrain vaccination coverage to be non-decreasing with age, such that older age groups cannot have lower coverage than younger age groups. And, when risk-specific vaccination is considered, coverage in the H+M group is at least as high as coverage in the L risk group of the same age category. Thus, coverage follows the ordering *H* + *M* 70+ ≥ *L*70+ ≥ *H* + *M*[60, 70) ≥ *L*[60, 70) ≥ *H* + *M*[50, 60) ≥ *L*[50, 60) ≥ *H* +*M*[20, 50) ≥ *L*[20, 50). These constraints are inspired by the patterns in Table 5 and are also in line with Dutch post-pandemic COVID-19 vaccination recommendations targeting older and H+M risk individuals.

We first consider scenarios in which vaccination is restricted to individuals in the H+M risk groups, with coverage varying by age. The multidimensional grid (GRID RISK) includes coverages [0.60, 0.65, 0.70, 0.75] in individuals aged 70+, [0.40, 0.50, 0.60] in those aged [60, 70), [0, 0.05, 0.10, 0.15] in those aged [50, 60), and [0, 0.01, 0.03, 0.05] in those aged [20, 50). The scenarios are sorted by ascending vaccination coverage, first according to coverage in the 70+ group, then within each value of 70+ coverage according to coverage in the [60, 70) group, followed by [50, 60) and [20, 50). Cumulative hospitalizations over six months for each scenario are shown in Figure 4A.

**Figure 4:**
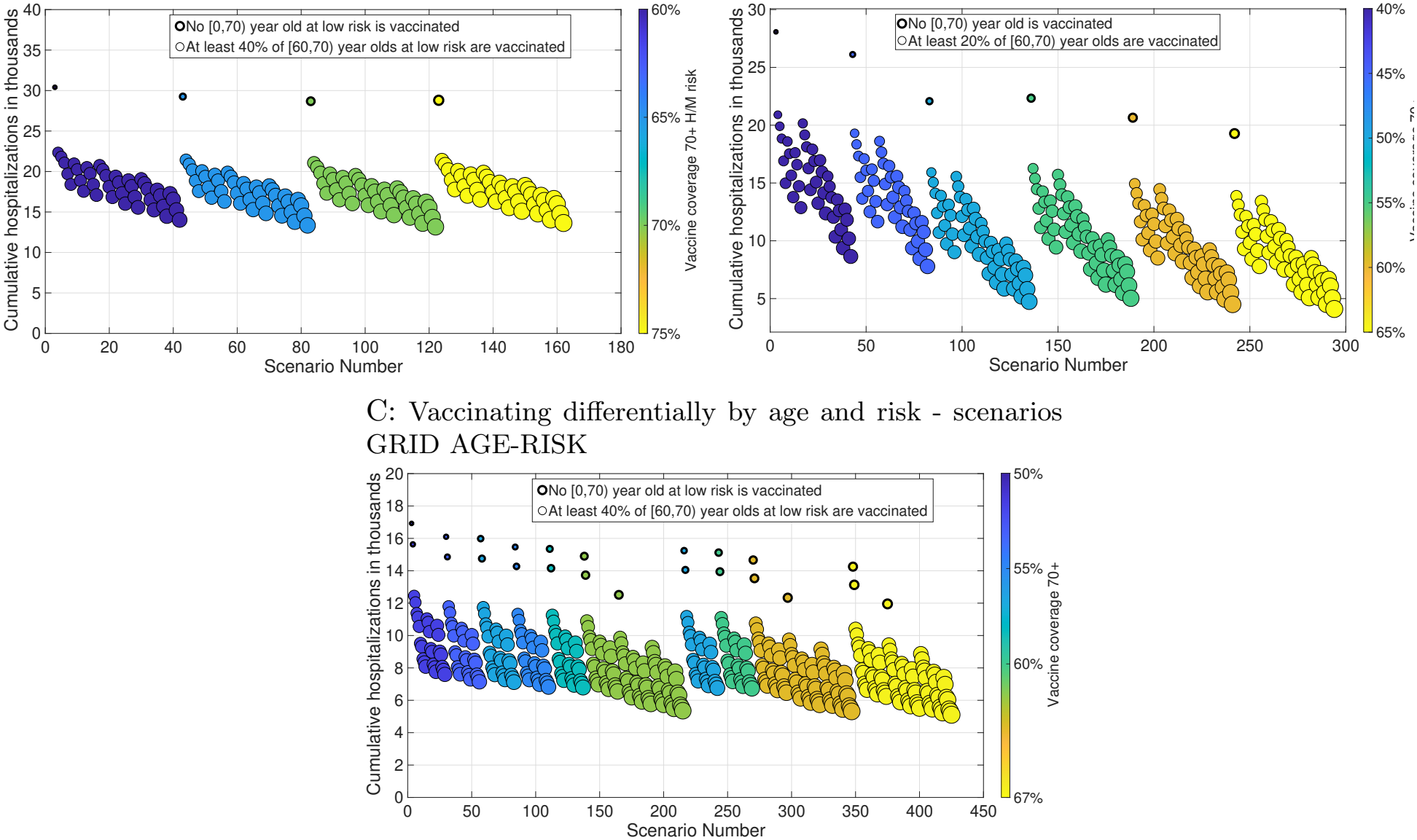
In all panels, the scenarios were sorted by ascending vaccination coverage: first by age 70+ and if applicable, first by H+M risk, then given a vaccination coverage in age 70+ by age [60, 70), and if applicable, by at H+M risk a.s.o. before plotting. The colors from dark to light indicate lower to higher vaccine coverage in age group 70+ (total across H+M and L). A larger dot indicates more vaccines administered. The minimum population-wide vaccination coverages are 2.49%, 5.02%, and 7.42% and the maximum coverages are 13.44%, 18.35%, and 17.44% in Panels A, B and C.

**Figure 5:**
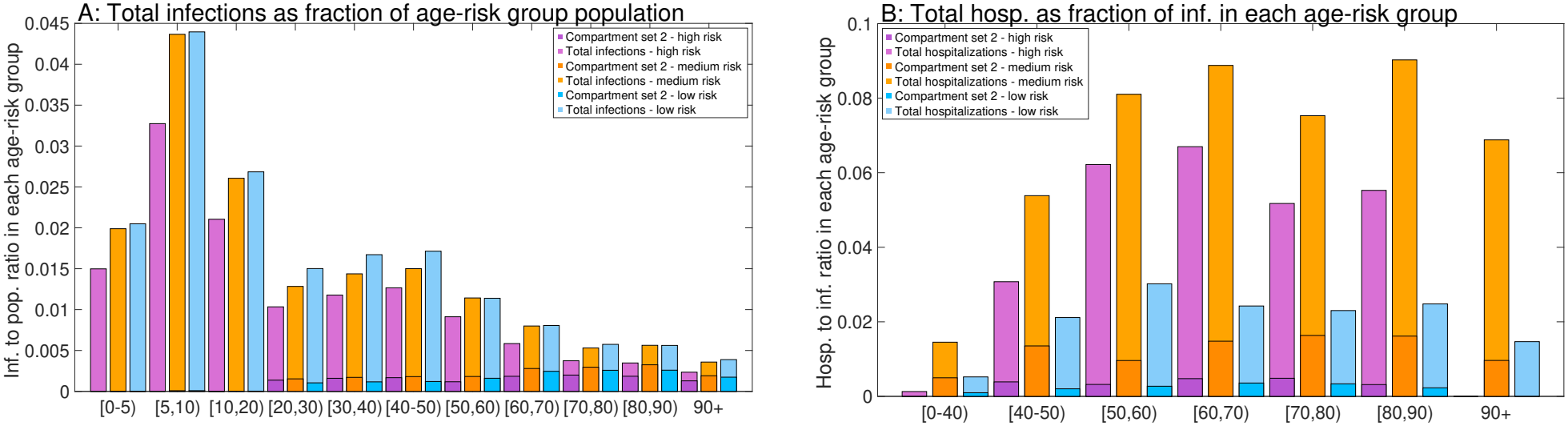
Age- and risk-specific post-pandemic projections under the optimal 25% vaccination allocation. Cumulative infections and hospitalizations are projected over 24 weeks for the scenario with waning and *ζ* = 750. Panel A shows cumulative infections as a fraction of the corresponding age-risk population. Panel B shows cumulative hospitalizations per 1,000 individuals in the corresponding age-risk population. Lighter bars represent posterior means summed across both compartment sets, whereas darker overlaid bars represent posterior means for the second compartment set only.

This figure shows that restricting vaccination to H+M individuals yields a number of hospitalizations comparable to Fall 2022, even when coverage among older H+M individuals is increased to levels substantially above those observed in Table 5.^22^ *This suggests that vaccination of at least part of the L risk population is desirable*.

We next consider scenarios in which vaccination coverage differs by age but is uniform across risk groups within each age category. The corresponding multidimensional grid (GRID AGE) consists of coverage values of [0.40, 0.45, 0.50, 0.55, 0.60, 0.65] for individuals aged 70+, [0, 0.20, 0.30, 0.40, 0.50] for those aged [60, 70), [0, 0.05, 0.10, 0.15] for those aged [50, 60), and [0, 0.01, 0.03, 0.05] for those aged [20, 50). Scenarios are ordered using the same age-based hierarchical ordering as in GRID RISK, and the corresponding cumulative hospitalizations are shown in Figure 4B. This figure shows that high vaccination coverage only among people aged 70+ is not sufficient to contain the burden. In particular, when people aged [60, 70) remain unvaccinated, the cumulative number of hospitalizations is large and similar to those observed in Fall 2021 when hospitals were overwhelmed - regardless of the coverage levels considered in the 70+ group. Figure 4B therefore suggests *that substantial vaccination in the* [60, 70) *age group is desirable to minimize hospitalization burden*.

Finally, we allow vaccination coverage to vary jointly by age and risk group (GRID AGE-RISK). For individuals aged 70+, coverage values between 0.50 and 0.70, in increments of 0.05, are considered for the H+M and L groups subject to the risk-ordering constraint described above. For individuals aged [60, 70), H+M coverage takes values [0.40, 0.50, 0.60], while L-risk coverage ranges from zero up to the corresponding H+M coverage. For individuals aged [50, 60), candidate coverage values are [0, 0.05, 0.10, 0.15], and for those aged [20, 50) they are [0, 0.01, 0.03, 0.05], again subject to the age- and risk-ordering constraints. Scenarios satisfying all constraints are ordered hierarchically by increasing vaccination coverage, beginning with H+M coverage in the 70+ group, followed by L-risk coverage in the same age group, and subsequently by H+M and L-risk coverage in progressively younger age categories.

Even though many of the scenarios in Figure 4C contain slightly lower population-wide vaccination coverages than the ones in Figure 4B, we find much lower cumulative hospitalizations, demonstrating that *vaccinating differentially by age-risk (more at higher age, and more at H+M risk) is beneficial to minimize hospitalizations*.

However, in this section, the number of vaccines per population was not fixed, and the grids we used are coarse. Therefore, in the next section we fix the number of vaccines, and, with the same constraints as above, we search over much larger grids to retrieve an optimal vaccine allocation by age-risk.

### 7.3 Optimal vaccine allocation with fixed population-wide vaccine coverage

The relationship between vaccine allocations and hospitalization burden is highly nonlinear. Changing vaccination coverage in one age-risk group affects transmission and hospitalizations in all other groups throughout the 24-week projection period. The objective function - minimizing hospitalizations over multiple vaccine coverages across age-risk groups - is not available in closed form; consequently, its gradients and Hessians cannot be calculated analytically. In preliminary analyses searching for the optimal vaccine allocation that minimizes hospitalizations, constrained numerical optimization or combining local (using numerical gradients and Hessian) and global (genetic) algorithms for optimization produced unstable results, local minima, and a larger number of hospitalizations than the ones we obtained by the large-scale grid search described below.

We therefore use a relatively exhaustive discrete grid search. For a fixed total number of vaccines, we evaluate every admissible allocation in the grid and select the allocation with the lowest posterior mean cumulative hospitalizations. We apply this procedure at total population vaccination coverages of 15%, 20%, and 25%. For each coverage level, every allocation vaccinates the same total number of people, and differs only in how these vaccines are distributed across age-risk groups.

Each allocation is defined by eight coverage values: one for the combined H+M risk group and one for L risk in each of the four age groups [20, 50), [50, 60), [60, 70), and 70+. We vary seven of the eight coverage values in increments of one percentage point and coverage in the H+M group aged [20, 50) is then calculated as the residual value required to obtain exactly 15%, 20%, or 25% total population coverage.

We introduce an admissible range of vaccines that is age- and coverage-specific and is inspired by the vaccine uptake in Table 5. At 15% total coverage, L risk coverage in the [20, 50) group ranges from 0% to 5%; coverage in both risk groups ranges from 0% to 15% at ages [50, 60), from 20% to 40% at ages [60, 70), and from 40% to 60% at ages 70+. At 20% total coverage, the corresponding ranges are 0–11%, 6–22%, 26–47%, and 46–67%. At 25% total coverage, they are 0–18%, 13–28%, 33–53%, and 53–73%.

We retain only allocations that satisfy the age- and risk-ordering constraints described in Section 7.2.

After applying the coverage ranges, the fixed-total-coverage condition, and the age- and risk-ordering constraints, the grid contains 26,155 valid allocations at 15% total coverage, 35,189 at 20%, and 33,252 at 25%. Each allocation is evaluated under three epidemiological scenarios. The first includes waning and uses an initial range of infected and exposed individuals ζ = 750. The second excludes waning and also uses ζ = 750. The third includes waning and uses a higher initial range of ζ = 2000. For every allocation and epidemiological scenario, the model projects infections and hospitalizations over 24 weeks for 300 posterior ensemble draws. For each coverage level and epidemiological scenario, we retain the vaccine allocation that gives the lowest posterior mean cumulative hospitalizations.

Table 6 reports the selected allocation for each of the nine analyses. The first 20 scenarios in each ranking are reported in Supplement Section S5. These include age- and risk-specific vaccination coverage, cumulative infections as a fraction of the population, cumulative hospitalizations in absolute and population-relative terms, the reduction in hospitalizations relative to the corresponding no vaccination scenario, vaccinated individuals per hospitalization averted, and total population coverage. Posterior means and 95% posterior intervals, defined by the 2.5th and 97.5th percentiles, were calculated across 300 ensemble draws. Relative reductions and vaccinated individuals per hospitalization averted were calculated from posterior means using the no-vaccination simulation under the same epidemiological assumptions.

**Table 6:**
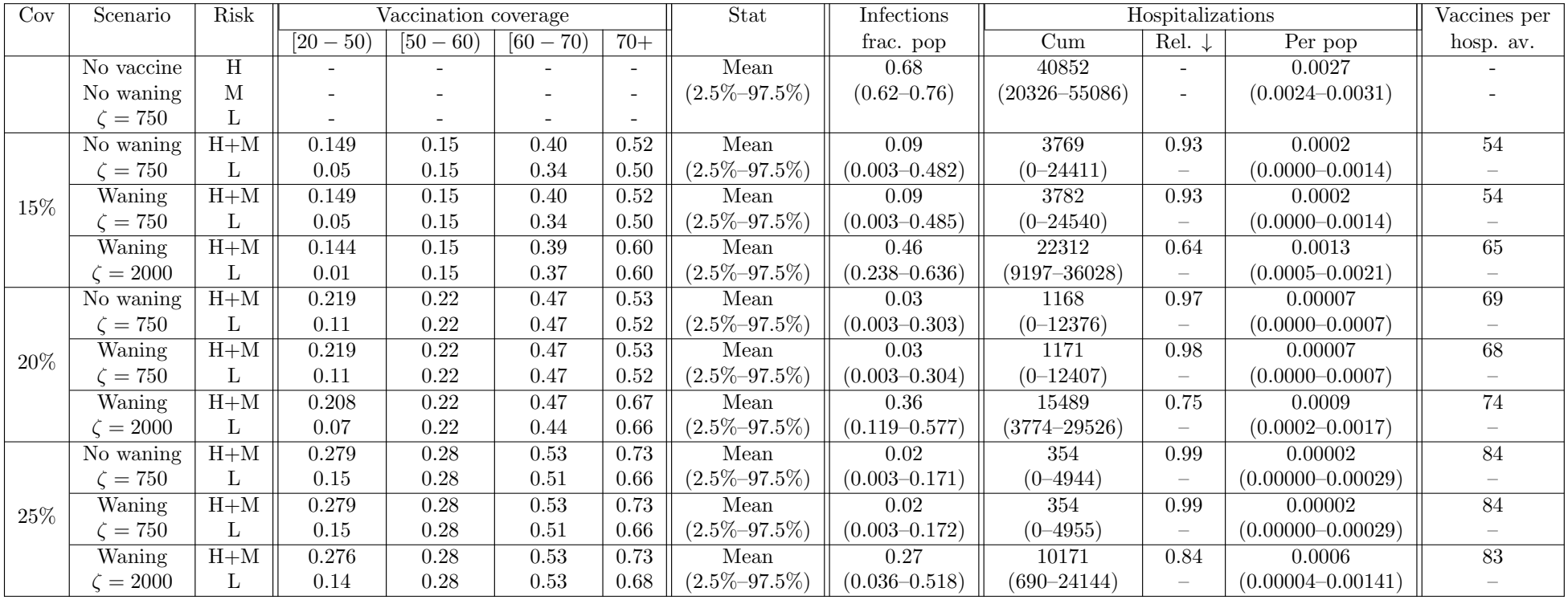
Optimal grid allocations at fixed total vaccination coverage. For each total coverage and epidemiological scenario, the table reports the allocation with the lowest posterior mean cumulative hospitalizations. The 2.5% and 97.5% rows report the bounds of the 95% posterior credible interval. Relative hospitalization reduction and vaccines per hospitalization averted are calculated relative to the corresponding no-vaccination scenario.

The no-vaccination scenario shown in Table 6 has a posterior mean of 40,852 cumulative hospitalizations, exceeding the 33,717 hospitalizations reported for the Fall 2020 wave. Under waning and ζ = 750, the posterior mean for the selected allocation decreases from 3,782 at 15% coverage to 1,171 at 20% and 354 at 25%. Relative to the corresponding no-vaccination baseline of 40,852, these allocations avert approximately 37,070, 39,681 and 40,498 hospitalizations, corresponding to (rounded) reductions of 93%, 98%, and 99%. The number of vaccinated individuals per hospitalization averted increases from 54 at 15% coverage to 68 at 20% and 84 at 25%.

The 95% credible interval for cumulative hospitalizations under waning and ζ = 750 is 0–24,540 at 15% coverage, 0–12,407 at 20%, and 0–4,955 at 25%. The upper bound at 15% lies between the reported hospitalization totals for Fall 2021–2022 (29,010) and Fall 2022–2023 (15,526), whereas the upper bounds at 20% and 25% are below both values and the 25% is also below the reported values in Fall 2023–2024. Therefore, we pick the 25% allocation with ζ = 750 and waning as our reference scenario. With waning and ζ = 2000, the hospitalization burden is higher at each coverage level, indicating that projections are sensitive to the assumed initial epidemiological conditions, supporting vaccinating before a wave.

For the selected scenario, we observe that the upper bound of the grid is selected in each case for H+M risk individuals aged 50+. However, for individuals at L risk, the optimal allocation selects either the same coverage (for those aged [50, 60)) or slightly lower values for individuals aged [60, 70) and lower for individuals aged 70+. This is despite the fact that hospitalization rates are higher in the H+M risk groups, and can be explained by the substantially larger population share at L risk below the age of 70. This pattern repeats across all selected scenarios, suggesting that, to minimize hospitalizations, it is important to recommend vaccines to all individuals aged 50+, and to H+M risk individuals below that age, and not 70+ as the current recommendation suggests.

Figure 5 shows age- and risk-specific outcomes for the selected 25% allocation under waning and ζ = 750. Infection fractions are highest in younger age groups. Hospitalizations per infection are concentrated in older age groups and show larger differences by risk group.

Table 7 compares these hospitalization-minimizing allocations with the hierarchically selected allocations that prioritize H+M coverage in the oldest age groups, then minimize L coverage among the remaining admissible allocations, first for 70+, then sequentially for younger age groups. For 25% coverage under waning and ζ = 750, this comparison allocation has a posterior mean of 503 cumulative hospitalizations, compared with 354 for the selected allocation in Table 6. Thus, it has 149 more projected hospitalizations, with wider credible intervals. Comparing Table 6 with Table 7 also reveals that the selected allocation assigns substantial coverage to all groups aged 50 years and older, including L-risk groups, while retaining coverage in younger groups. These results support broad vaccine access across age-risk groups rather than restricting vaccination to H+M groups or to people aged 70 years and older.

**Table 7:** Hierarchically selected grid allocations at fixed total vaccination coverage. For each total coverage and epidemiological scenario, the admissible allocation was selected by prioritizing age groups from oldest to youngest. At each age group (70+, 60–69, and 50–59), H+M coverage was maximized first, followed by minimizing L coverage among the allocations remaining after the preceding priorities. L coverage was then minimized at ages 20–49. H+M coverage at ages 20–49 is calculated as the remainder required to achieve the fixed total coverage and was not used as a selection criterion. The 2.5% and 97.5% rows report the bounds of the 95% posterior credible interval. Relative hospitalization reduction and vaccines per hospitalization averted are calculated relative to the corresponding no-vaccination scenario.

| Cov | Scenario | Risk | Vaccination coverage |  |  |  | Stat | Infections | Hospitalizations |  |  | Vaccines per |
|  |  |  | [20 – 50) | [50 – 60) | [60 – 70) | 70+ |  | frac. pop | Cum | Rel. ↓ | Per pop | hos av. |
|---|---|---|---|---|---|---|---|---|---|---|---|---|
| 15% | Waning | H+M | 0.117 | 0.15 | 0.40 | 0.60 | Mean | 0.1 | 5316 | 0.90 | 0.0003 | 56 |
|  | ζ = 750 | L | 0.05 | 0.15 | 0.40 | 0.40 | (2.5%–97.5%) | (0.003–0.524) | (0–27711) | – | (0.0000–0.0016) | – |
|  | No waning | H+M | 0.117 | 0.15 | 0.40 | 0.60 | Mean | 0.1 | 5294 | 0.90 | 0.0003 | 56 |
|  | ζ = 750 | L | 0.05 | 0.15 | 0.40 | 0.40 | (2.5%–97.5%) | (0.003–0.520) | (0–27498) | – | (0.0000–0.0016) | – |
|  | Waning | H+M | 0.117 | 0.15 | 0.40 | 0.60 | Mean | 0.47 | 24358 | 0.61 | 0.0014 | 69 |
|  | ζ = 2000 | L | 0.05 | 0.15 | 0.40 | 0.40 | (2.5%–97.5%) | (0.258–0.643) | (10614–38538) | – | (0.0006–0.0023) | – |
| 20% | Waning | H+M | 0.195 | 0.22 | 0.47 | 0.67 | Mean | 0.04 | 1492 | 0.97 | 0.00009 | 69 |
|  | ζ = 750 | L | 0.11 | 0.22 | 0.46 | 0.47 | (2.5%–97.5%) | (0.003–0.350) | (0–14084) | – | (0.0000–0.0008) | – |
|  | No waning | H+M | 0.195 | 0.22 | 0.47 | 0.67 | Mean | 0.04 | 1488 | 0.97 | 0.00009 | 69 |
|  | ζ = 750 | L | 0.11 | 0.22 | 0.46 | 0.47 | (2.5%–97.5%) | (0.003–0.348) | (0–14045) | – | (0.0000–0.0008) | – |
|  | Waning | H+M | 0.195 | 0.22 | 0.47 | 0.67 | Mean | 0.37 | 17035 | 0.72 | 0.0010 | 77 |
|  | ζ = 2000 | L | 0.11 | 0.22 | 0.46 | 0.47 | (2.5%–97.5%) | (0.131–0.584) | (4704–31776) | – | (0.0003–0.0019) | – |
| 25% | Waning | H+M | 0.248 | 0.28 | 0.53 | 0.73 | Mean | 0.02 | 503 | 0.99 | 0.00003 | 84 |
|  | ζ = 750 | L | 0.18 | 0.28 | 0.52 | 0.53 | (2.5%–97.5%) | (0.003–0.207) | (0–6390) | – | (0.00000–0.00037) | – |
|  | No waning | H+M | 0.248 | 0.28 | 0.53 | 0.73 | Mean | 0.02 | 502 | 0.99 | 0.00003 | 85 |
|  | ζ = 750 | L | 0.18 | 0.28 | 0.52 | 0.53 | (2.5%–97.5%) | (0.003–0.207) | (0–6376) | – | (0.00000–0.00037) | – |
|  | Waning | H+M | 0.248 | 0.28 | 0.53 | 0.73 | Mean | 0.28 | 11592 | 0.81 | 0.00068 | 85 |
|  | ζ = 2000 | L | 0.18 | 0.28 | 0.52 | 0.53 | (2.5%–97.5%) | (0.050–0.528) | (1181–26051) | – | (0.00007–0.00153) | – |

## 8 Conclusion

We developed a national model of the spread of COVID-19 stratified by age and risk of severe disease. We found that the largest disease burden is in H+M risk groups in most age categories, with three to four times higher hospitalization rates than the corresponding lower risk groups. We compared various vaccination scenarios in which individuals are vaccinated differentially by risk, by age and by age-risk. We validated our estimates against hold-out seroprevalence estimates and out-of-sample post-pandemic 2023-2024 vaccination coverage and hospitalization. We found that the optimal post-pandemic vaccination strategy with a 25% population-wide coverage that averts 99% of all hospitalizations over a season is reached through a high (51%-73%) coverage in individuals aged 60+, plus a reasonable (28%) coverage in ages [50, 60) and a more modest (14%-28%) vaccination coverage in ages [20, 50). Our framework and findings are relevant for health care policy in three dimensions: (1) for developing vaccine recommendation cut-offs for the future; (2) for vaccination campaigns to ensure sufficient coverage in the relevant age-risk groups; (3) for hospital capacity planning, especially because high-medium risk individuals typically require more intensive care than those at lower risk.

There are some drawbacks to our study. First, for pandemic modeling and estimation purposes, we treated the individuals with a previous infection whose infection waned, those vaccinated and those with hybrid immunity from a previous infection and vaccination similarly. While it is possible to introduce a third compartment set to differentiate across them, we did not have sufficiently granular data to estimate the additional parameters such a model would need to incorporate. Second, because of privacy restrictions, we did not obtain sufficiently fine-grained data by age-risk to more precisely estimate susceptibility and hospitalization rates in each age-risk category, and we had to group these estimates by age-risk groups, based on data availability and previous studies, and this is likely the source of the wide credible intervals for our post-pandemic forecasts. Third, for forecasting, we assumed that everyone starts in the first compartment set if they are not vaccinated, meaning they still have some protection from a previous infection but this protection waned for all over 40 weeks. Should more individuals benefit from a protection through a recent infection, the optimal vaccination allocation would achieve the same goal with lower vaccination coverage, or might be different over different post-pandemic years, due to longer inter-epidemic periods which may occur through higher protection from infection acquired through repeated infection and vaccination. Fourth, our results do not immediately generalize to other countries, although with population, contact, vaccination, hospitalization and seroprevalence data by age-risk, our model and computer code are directly applicable to other countries and to other infectious diseases such as the flu. Finally, our optimization did not fully make use of modeling 11 age and 3 risk categories. To exploit our finer-grained model, high-dimensional optimization methods for highly nonlinear, non-convex, and non-closed form functions would be needed, and such methods are to our knowledge not yet available unless further approximations are employed.

## Data Availability

The data and code reproducing the results of this study will be available upon publication at https://github.com/oboldea/CoviChron, with the exception of the raw data based on which seroprevalence was calculated.

## Supplementary information

The Supplement provides additional figures, tables, and further details of this study. The data and code reproducing the results of this study will be available upon publication at https://github.com/oboldea/CoviChron, with the exception of the raw data based on which seroprevalence was calculated. Under certain conditions, this PiCo data can be accessed; please contact RIVM at.

## Acknowledgements

We appreciate the valuable inputs provided by the participants at the Tilburg OR seminar, and by Susan van den Hof, Angela Lupattelli, Isabel Slurink, Hedvig Marie Egeland Nordeng, Jizzo R. Bosdriesz, Frank Pijpers, Maarten Schim van der Loeff, Mirjam Knol and Janneke van de Wijgert. We especially thank Annemarijn de Boer for coding the initial data extraction rounds.

## Author contributions

Conceptualization: OB and GR; Methodology: OB, BC and GR; Software: OB, BC, JB, EV; Resources: IW, JB, GR, EV; Data Curation: IW, OB, JB, EV; Writing–Original Draft: OB and BC; Writing–Review & Editing: All authors; Visualization: OB; Funding Acquisition: OB and GR.

## Funding

This work was supported by ZonMW, Project Number 10430362220002, entitled: CoviChron: COVID-19 and Chronic illness interactions in transmission dynamics. GR and IW were also supported by the VERDI project (101045989), funded by the European Union. Views and opinions expressed are those of the author(s) only and do not necessarily reflect those of the European Union, the Health and Digital Executive Agency or RIVM. Neither RIVM, nor the European Union or the granting authority can be held responsible for them. GR was also supported by Fundação para a Ciência e a Tecnologia project 2022.01448.PTDC, DOI 10.54499/2022.01448.PTDC.

## Ethics

No ethical approval was needed for this study.

## Conflicts of interest

The authors have no competing interests to declare.

## Footnotes

1 The information for the countries listed was taken from their respective national health institutes’ webpages.

2 The definition of high risk for the Netherlands is given in Section 3.

3 It is still possible for all adults in the Netherlands to receive a vaccination if they want to and do not belong to a risk group due to chronic medical conditions.

4 Link is [here](https://ec.europa.eu/eurostat/statistics-explained/index.php?title=Excess_mortality_statistics#Recent_data_on_weekly_deaths_in_the_EU).

5 Matrajt et al. (2021) used an optimization routine that combined a coarse global search algorithm with a fast (local) optimizer. We have also attempted to combine global search with local constrained optimization, but the results we obtained produced a larger number of hospitalizations compared to the large-scale grid search we employed.

6 Hogan et al. (2021) also find that vaccinating younger age categories first is beneficial when the supply of vaccines is sufficiently large.

7 There are several papers on optimal allocation of vaccines by age for multiple sub-groups, for other diseases such as influenza, or theoretical models in general, all of which use population-wide epidemiological models, either estimated or calibrated, see a.o. Medlock and Galvani (2009) and Duijzer et al. (2018b).

8 The distribution is calculated based on data on history of risk over 5 years, and is an updated version of the data in the sensitivity analysis of Westerhof et al. (2025).

9 This grouping matches the data extracted from CBS and is not readily extendable to finer age-risk categories due to privacy restrictions.

10 Note that cursive *H* stands for hospitalizations throughout the text, while non-cursive H stands for high (risk).

11 As mentioned in the introduction, we do not distinguish contacts by risk. The data to do so is available, but Backer et al. (2024) showed that within age groups, the contacts do not differ by risk neither before, during nor after the pandemic.

12 They could be more susceptible because of higher intensity of a given contact, for example because the same medical personnel has to see them for an extended period during a given day. On the other hand, they could be less susceptible if they protect themselves more by wearing a mask or keeping distance. None of these can be addressed in the current study and need specific modeling of these behaviors in particular settings, for which a national model is not suitable, and, even if it were, data to calibrate these behaviors are scarce, for example since mask wearing was not prevalent in the Netherlands, and only officially recommended during brief periods of time during the pandemic.

13 See https://icd.who.int/browse10/2019/en.

14 Note that only about 3% of the population in the Netherlands resides in these historically low vaccination areas.

15 Note that we tried to group fewer age categories together, but found in the estimation stage that posteriors are similar to the priors, signaling identification issues.

16 See https://data.rivm.nl/covid-19/COVID-19_ziekenhuis_ic_opnames_per_leeftijdsgroep.csv and https://data.rivm.nl/covid-19/COVID-19_ziekenhuis_ic_opnames_per_leeftijdsgroep_tm_03102021.csv

17 While the RIVM Data is not available broken down by age categories [0, 5) and [5, 10), it is reasonable to assume that young children are more often hospitalized due to high fevers and preventively; therefore, we assume different hospitalization rates across these two age groups, and rely on seroprevalence data variation to identify these.

18 For more details and an exact definition and threshold for seropositivity, see Vos et al.(2024).

19 Note that in some rounds, Table S3 has more participants than listed in Table 2 because in the latter we eliminated the participants from the historically low vaccination coverage areas.

20 We also tried adding uncertainty in unobservable states as in Boldea et al. (2024), in which case filtering is needed, and the model fit was nearly identical.

21 This doubling is not present in the younger age groups, as small children are more often hospitalized - Griffin et al. (2023).

22 From beginning of September to end of February, RIVM data from https://data.rivm.nl/covid-19/ indicate there were 33,717 hospitalizations in 2020-2021; 29,010 in 2021-2022; 15,526 in 2022-2023; 7,279 in 2023-2024. This latter number is incomplete as data collection stopped during the season.

## Notes

### Competing Interest Statement

The authors have declared no competing interest.

### Author Declarations

No ethical approval was required for the present secondary analysis. The PIENTER Corona (PiCo) study was conducted separately for a different purpose and was approved by the Medical Research Ethics Committees United (MEC-U), the Netherlands (NTR8473).

