## Supplementary Materials for "Optimal post-pandemic COVID-19 vaccine allocation by age and medical risk due to chronic diseases"

### Supplement

### S1 Risk codes

Table S1 gives an overview of the chronical medical conditions and their corresponding ICD-10 codes.

| **Risk** | **Chronic Medical Condition** | **ICD-10 code** |
| --- | --- | --- |
| High | Cancer (solid organ) | C0-75 |
| High | Down syndrome | Q90 |
| High | Hematological malignancy | C81-86, C88, C90-96 |
| High | Obesity | E66 |
| High | Neurological disorders compromising respiration | G0-99 in combination with R06 |
| High | Organ or stem cell/bone marrow transplantation | Z940-4, Z948 |
| High | Severe congenital immunodeficiency | D800, D81, D830-2, D838-9 |
| High | Severe kidney failure (dialysis required) | N185 |
| High | Sickle cell disease | D570-2 |
| Medium | Chronic kidney disease | N0-39 |
| Medium | Cochlear implant | Z962 |
| Medium | Dementia | F00-01, F03, F106 |
| Medium | Diabetes mellitus | E10-4 |
| Medium | Heart disease | I00-2, I05-9, I20-3, I30-52, D511, D213, Q20-8, P293, Z950 |
| Medium | HIV | B20-4 |
| Medium | Lung disease | A15-9, C30-4, C39, D86, E84, Q30-4, J0-99 |
| Medium | Neuromuscular disease | G0-99, I60-9 |
| Medium | Reduced resistance to infections | B170, B180-1, E24-7, D50-89, K50-1, K70-7, M0-14, M315-6, M353 |

Table S1: Overview of ICD-10 codes used to define chronic medical conditions.

### S2 Model equations

A variable $X \in \{S, E, I, R, H, N\}$ with subscript $ik$ denotes the number of individuals in compartment $X$ of risk group $k$ and age category $i$. We have three risk categories $k \in \{H, M, L\}$ and 11 age groups: $i \in \{[0, 5), [5, 10), [10, 20), [20, 30), \ldots, [80, 90), 90+\}$.

A superscript $a = 1, 2$ of variable $X \in \{S, E, I, R, H, N\}$ refers to the set of compartments. The first set of compartments ($a = 1$) refers to individuals who have never been infected or who have had a primary infection but the immunity conferred by this infection has not waned yet. It consists of individuals in the following states: fully susceptible/naive ($S^1$), latently infected after primary infection ($E^1$), primary infection ($I^1$), hospitalized after primary infection ($H^1$), and immune after primary infection ($R^1$). The second set of compartments ($a = 2$) refers to individuals who have lost immunity after primary infection or who are vaccinated. This set consists of individuals in the following states: partially susceptible after waning of immunity after primary infection or after vaccination ($S^2$), latently re-infected ($E^2$), re-infection or infection after vaccination ($I^2$), hospitalized after re-infection or infection and vaccination ($H^2$) and fully immune after re-infection or vaccination ($R^2$). $N^1$ and $N^2$ refer to the populations by age-risk in each compartment set, and their sum is always constant in an age-risk group and equal to the population by age-risk we computed from CBS data.

If time variation in a parameter is modeled explicitly, it appears as a function of $t$. Otherwise, its time variation is not modeled but approximated in the estimation step by filtering methods.

[**Step 1: Vaccination**] The day $t$ starts with vaccination (indicated as $t_-$), which is administered deterministically. Let $V_{ik}(t)$ be the vaccines administered on day $t$ in age-risk category $ik$. The fraction of daily vaccinated people is the daily vaccines (from CBS data) over the eligible population, which excludes for simplicity infected and hospitalized, but includes individuals $W_{ik}(t_-)$ whose immunity from a first infection waned and who have not yet been vaccinated:

$$v_{ik}(t) = \frac{V_{ik}(t)}{S^1_{ik}(t_-) + E^1_{ik}(t_-) + R^1_{ik}(t_-) + W^1_{ik}(t_-)}.$$

We apply this vaccination fraction to all individuals in eligible disease states[23]

$$\begin{aligned}
X^1_{ik}(t_-) &\leftarrow [1 - v_{ik}(t)]\, X^1_{ik}(t_-), \qquad X \in \{S, E, R, W\}, \\
X^2_{ik}(t_-) &\leftarrow X^2_{ik}(t_-) + v_{ik}(t)\, X^1_{ik}(t_-), \qquad X \in \{S, E, R\},
\end{aligned}$$

Note that while waned and vaccinated individuals were combined into the second set of compartments, denoted by $a = 2$, we do keep track of the pool of waned individuals and vaccinate these as well. However, these vaccines are assumed not to confer an additional protection on top of a previous infection.

**[Step 2: Disease dynamics]** After vaccination, the model for compartment sets $a = 1, 2$ is:

$$\begin{aligned}
\frac{dS^a_{ik}(t)}{dt} &= -\beta^a_{ik}(t)\, S^a_{ik}(t) + \mathbf{1}[a = 2]\, [\eta^1(t)\, R^1_{ik}(t) + \eta^2(t)\, R^2_{ik}(t)] \\
\frac{dE^a_{ik}(t)}{dt} &= \beta^a_{ik}(t) S^a_{ik}(t) - \frac{E^a_{ik}(t)}{Z} \\
\frac{dI^a_{ik}(t)}{dt} &= \frac{E^a_{ik}(t)}{Z} - \gamma^a_{ik}(t)\, I^a_{ik}(t) - \frac{1}{D} I^a_{ik}(t) \\
\frac{dH^a_{ik}(t)}{dt} &= \gamma^a_{ik}(t)\, I^a_{ik}(t) - \delta_i(t)\, H^a_{ik}(t) \\
\frac{dR^a_{ik}(t)}{dt} &= \frac{1}{D} I^a_{ik}(t) + \delta_i(t)\, H^a_{ik}(t) - 1[a = 1]\, \eta^1(t)\, R^1_{ik}(t) \\
\frac{dW_{ik}(t)}{dt} &= \eta^1(t)\, R^1_{ik}(t),
\end{aligned}$$

where $1[\cdot]$ is the indicator function, and where $\eta^1(t)\, R^1_{ik}(t)$, along with the other additive terms in the model, will be subject to numerical integration in the estimation procedure.

**Initialization.** Recall that $\zeta$ is the initial range; we distribute it as half exposed and half currently infected, and these further among age-risk groups, proportional to their relative population size. The rest of the variables are set to zero, except for new infections, assumed to be $1/8$ of the currently infected in that

[23] We use $\leftarrow$ and the same $t_-$ to the left and the right to avoid having to introduce two time indexes.

same age-risk category, and for susceptibles, which are calculated as remainders.

### S3 Contact matrices

#### S3.1 Contacts

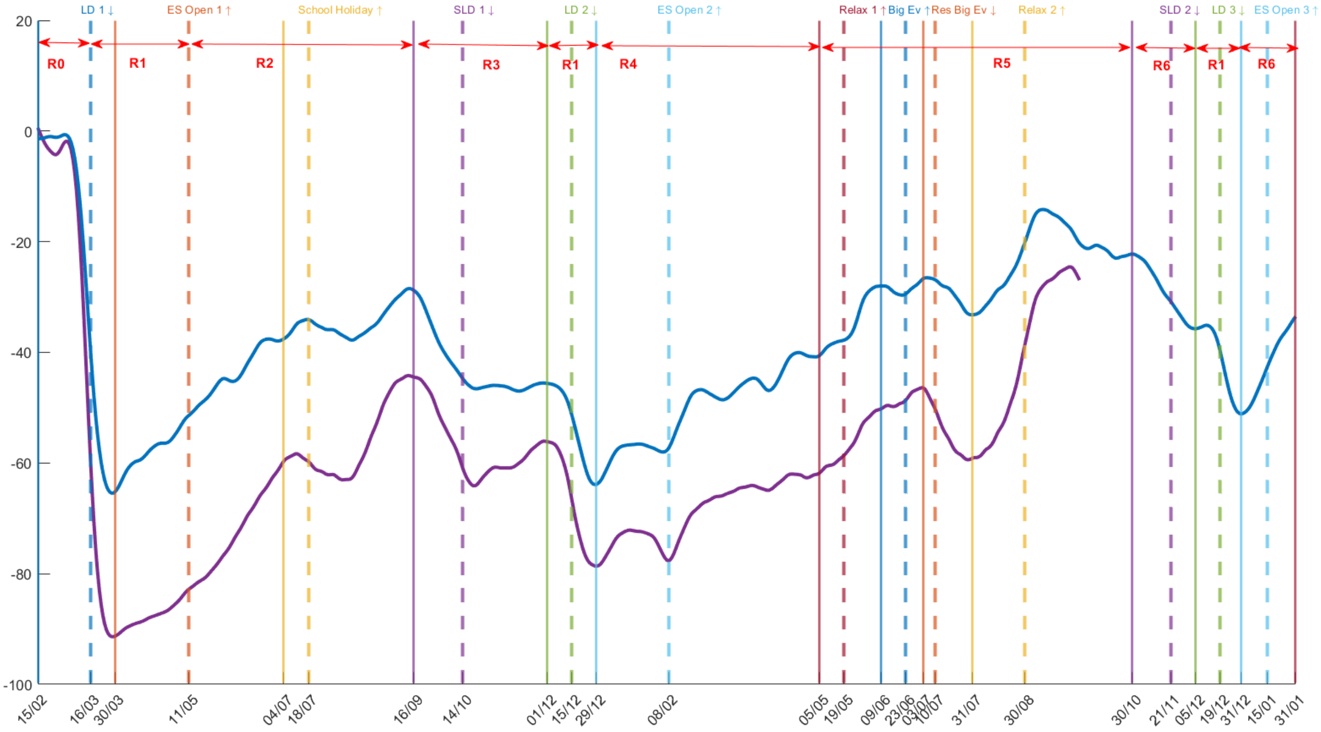


Figure S1: **Use of each survey round and Google mobility data (blue) and national train mobility data (purple), 2020-2021**. Source: Boldea et al. (2024), Supplement Figure S19, where survey round arrows are added on top to indicate when the corresponding contacts were imputed in the model.

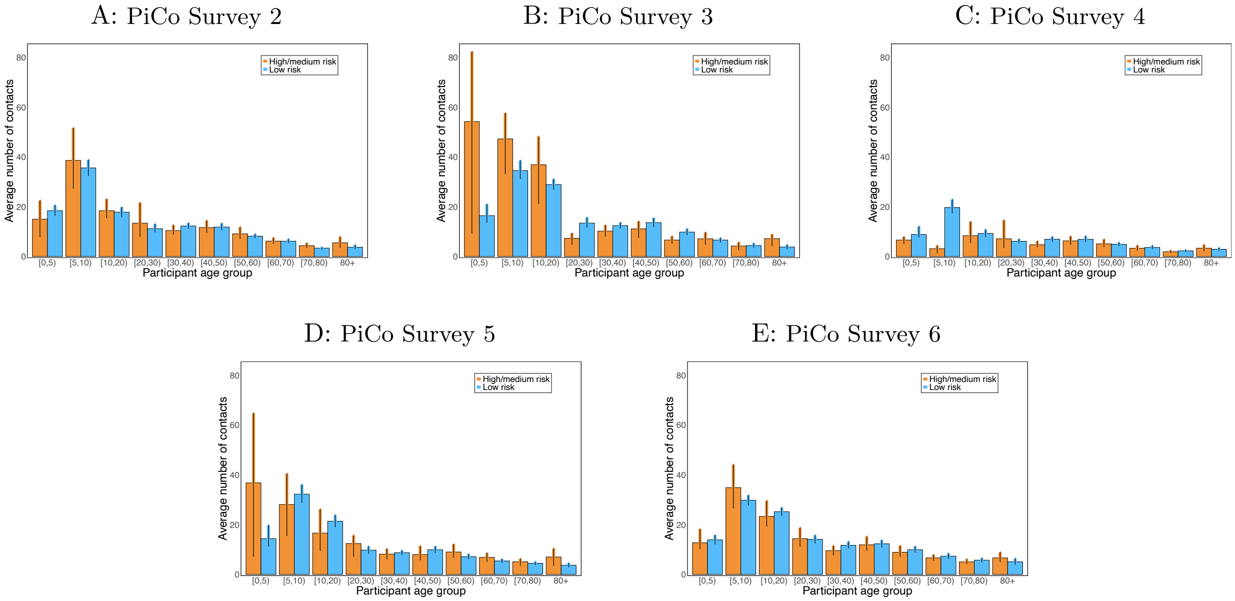


Figure S2: Daily contacts of survey participants by age and risk groups, with 95% confidence intervals computed by resampling at the participant level.

#### S3.2 Hospitalization data

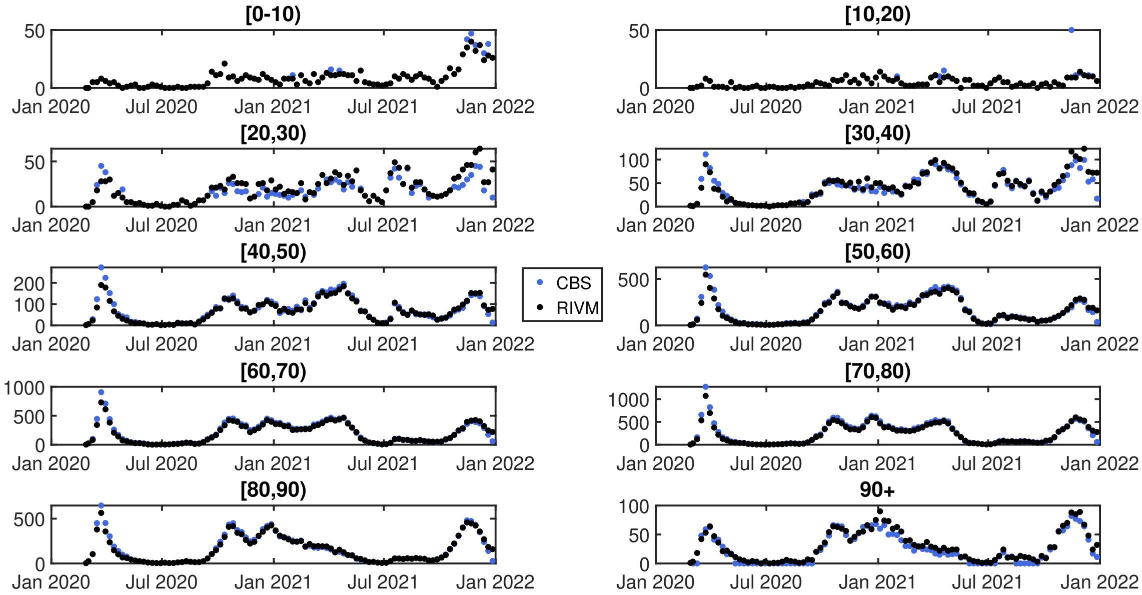


Figure S3: Comparison of CBS data extracted for this paper and Dashboard RIVM hospitalization data.

| Age | Low risk | High and medium risk |
|---|---|---|
| $[0, 5)$ | 0 | 0 |
| $[5, 10)$ | 0 | 0 |
| $[10, 20)$ | 0.0104 | 0 |
| $[20, 30)$ | 0.0521 | 0.0521 |
| $[30, 40)$ | 0.4375 | 0.4271 |
| $[40, 50)$ | 0.6250 | 0.6146 |
| $[50, 60)$ | 0.7917 | 0.7708 |
| $[60, 70)$ | 0.8646 | 0.8438 |
| $[70, 80)$ | 0.8229 | 0.8125 |
| $[80, 90)$ | 0.6354 | 0.6354 |
| 90+ | 0.4062 | 0.3750 |

Table S2: Fraction of 96 weeks for which the CBS hospitalization data is available by age and risk

#### S3.3 Vaccination data

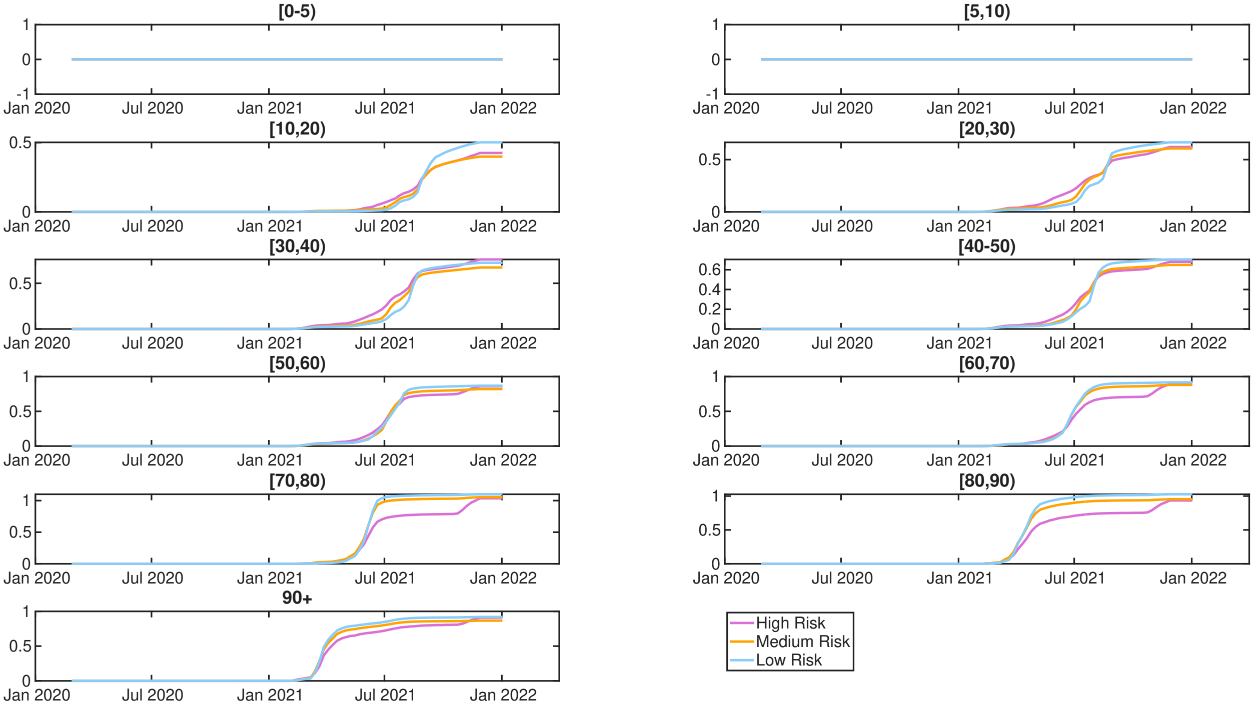


Figure S4: Vaccination data by age and risk

#### S3.4 Serology surveys

| Round | Number of participants | By risk | Median |
|---|---|---|---|
| R1 | 3206 | No | 3 Apr 2020 |
| R2 | 6653 | Yes | 15 Jun 2020 |
| R3 | 6093 | No | 28 Sep 2020 |
| R4 | 5904 | Yes | 17 Feb 2021 |
| R5 | 5261 | Yes | 23 Jun 2021 |
| R6 | 8031 | Yes | 11 Nov 2021 |

Table S3: **Serology survey rounds.** Number of participants, an indicator when risk questions were asked in a round, and median survey time.

### S4 Model fit

#### S4.1 Posterior of parameter estimates over their prior range

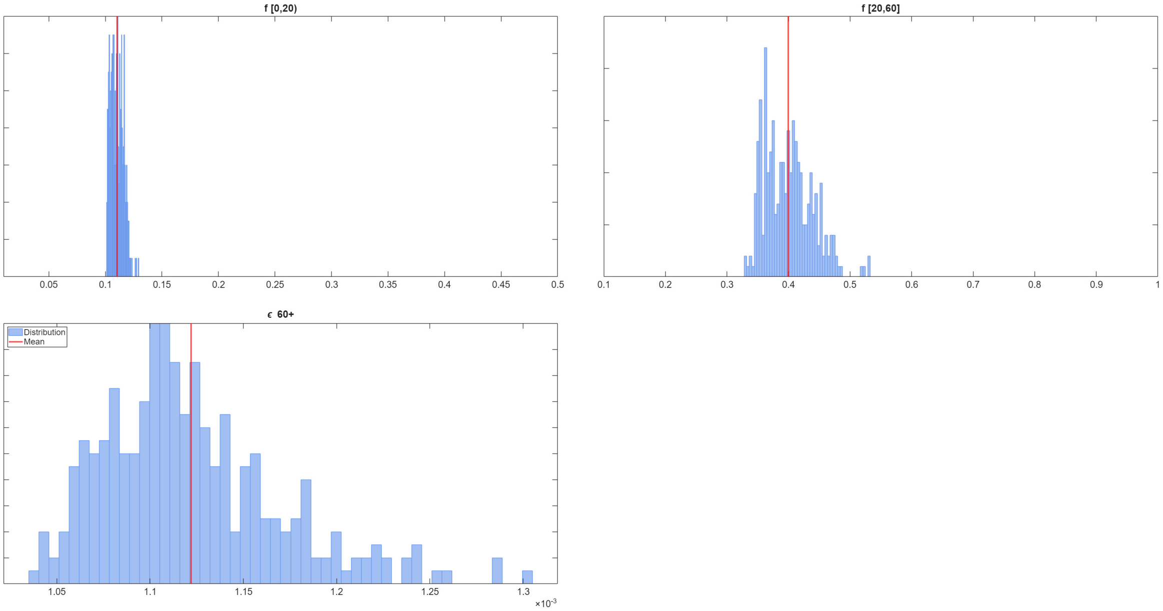


Figure S5: Posterior density of susceptibility parameters over prior range

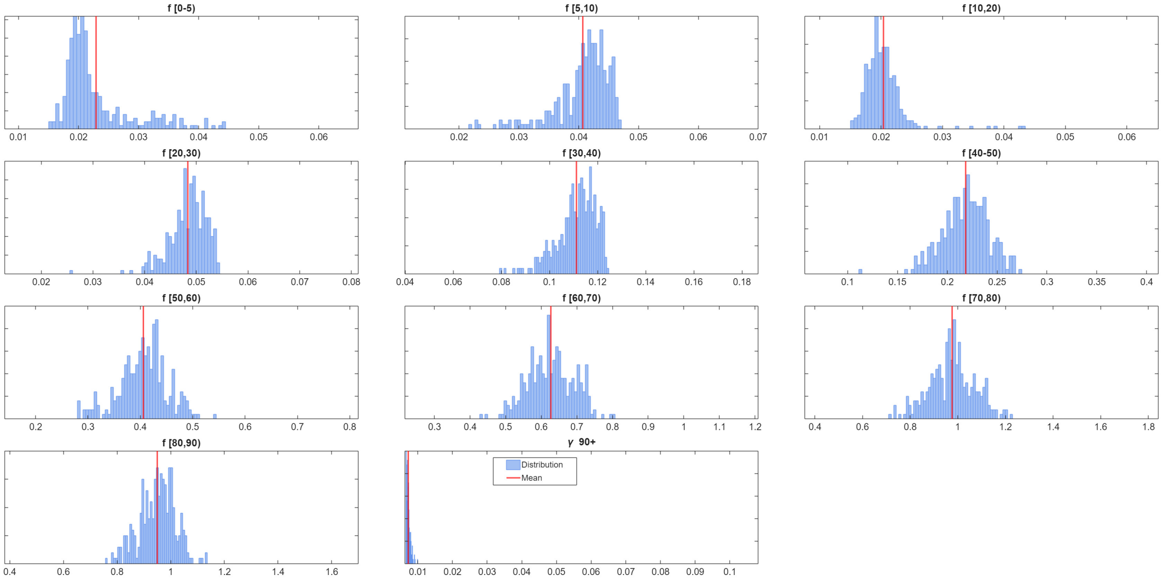


Figure S6: Posterior density of low risk hospitalization rates over prior range

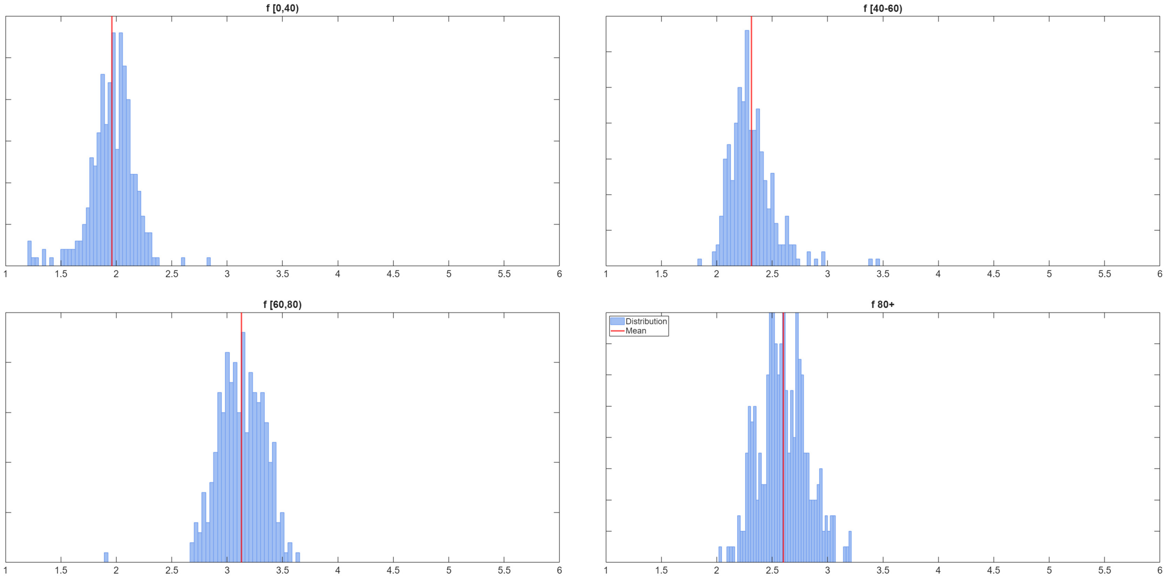


Figure S7: Posterior density of H+M risk hospitalization rates relative to L risk hospitalization rates over prior range

#### S4.2 Fit to data

In this section, we show the model fit to our two hospitalization and two seroprevalence series. The mean of observed updates refers to updating the relevant sums taken to match the data availability only once, with that particular data stream. The mean of unobserved updates refers to updates on each of the relevant state variables with all data streams, according to the algorithm described in Section 6.1. The unobserved updates are used for all results in the paper; here we also show the observed updates with one data stream, to see how adding additional series changes the model fit.

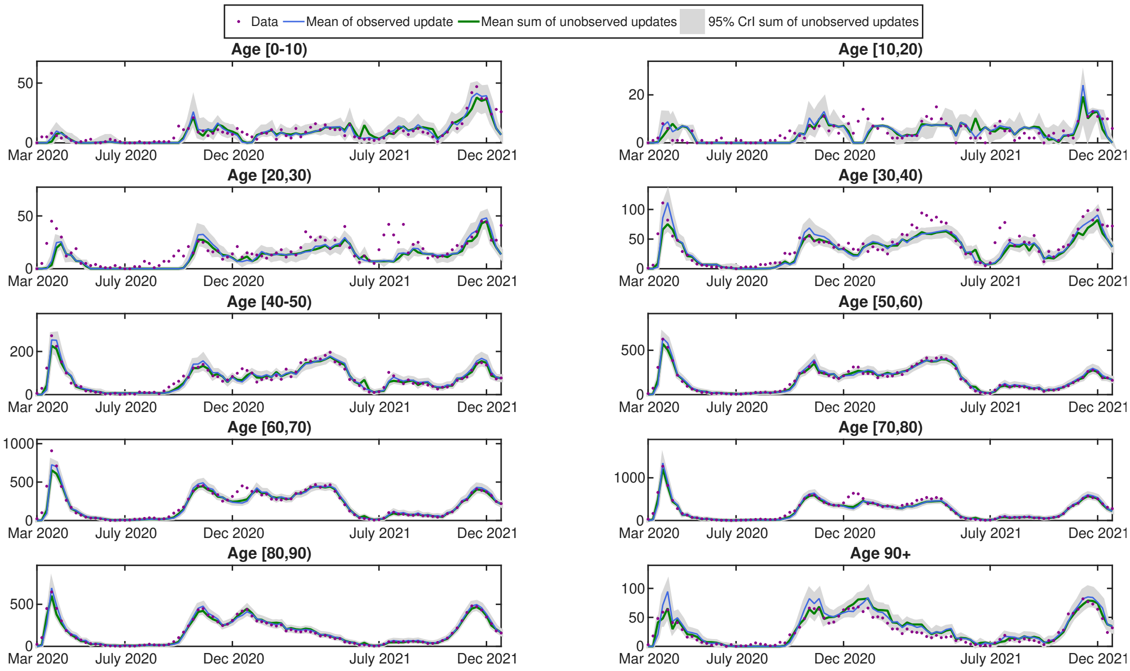


Figure S8: Weekly hospitalizations for all risk groups combined

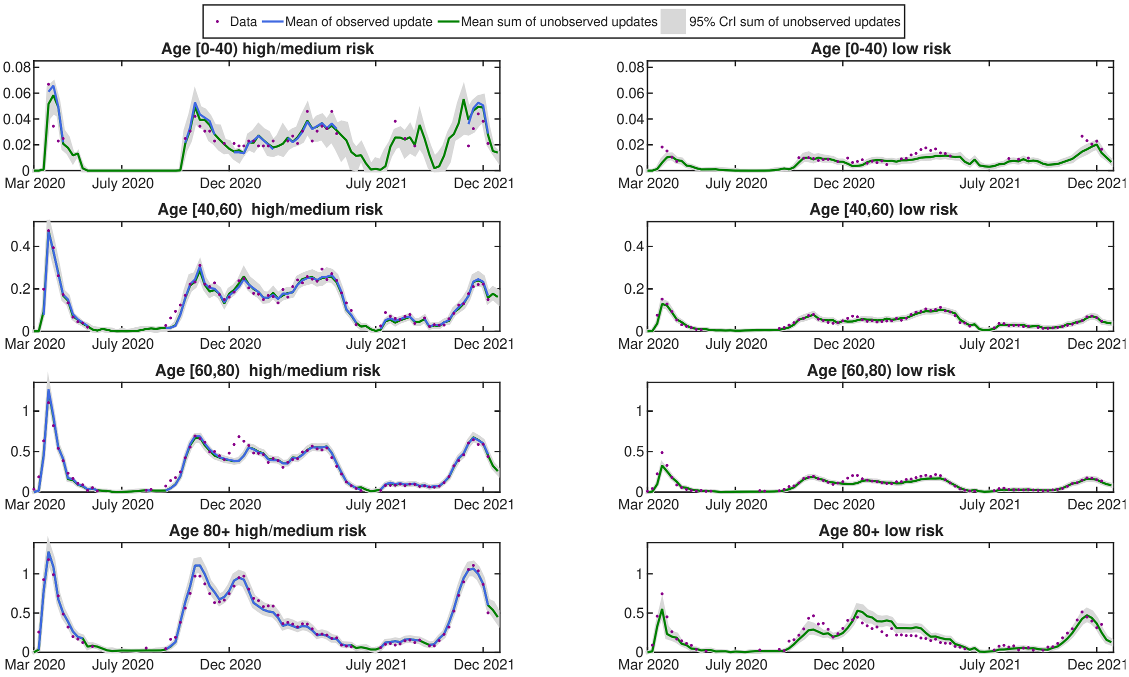


Figure S9: 1,000 Hospitalized by risk groups, as a fraction of their population by age

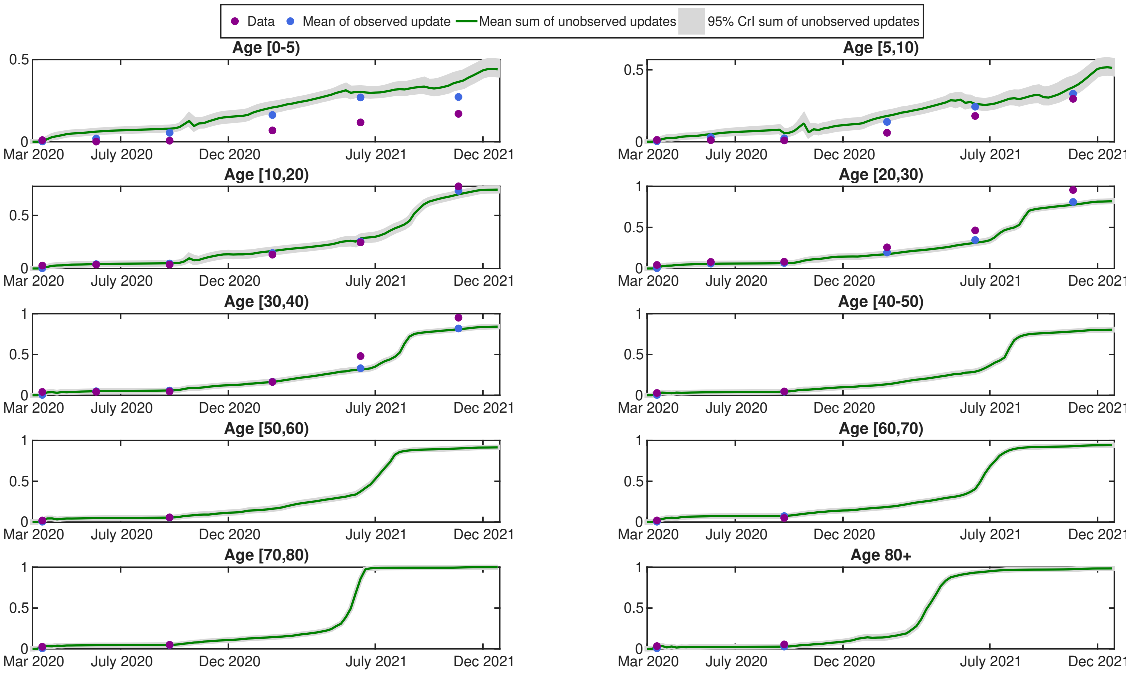



Figure S10: **Estimated seroprevalence by age**. Estimates shown are combined to match data availability.

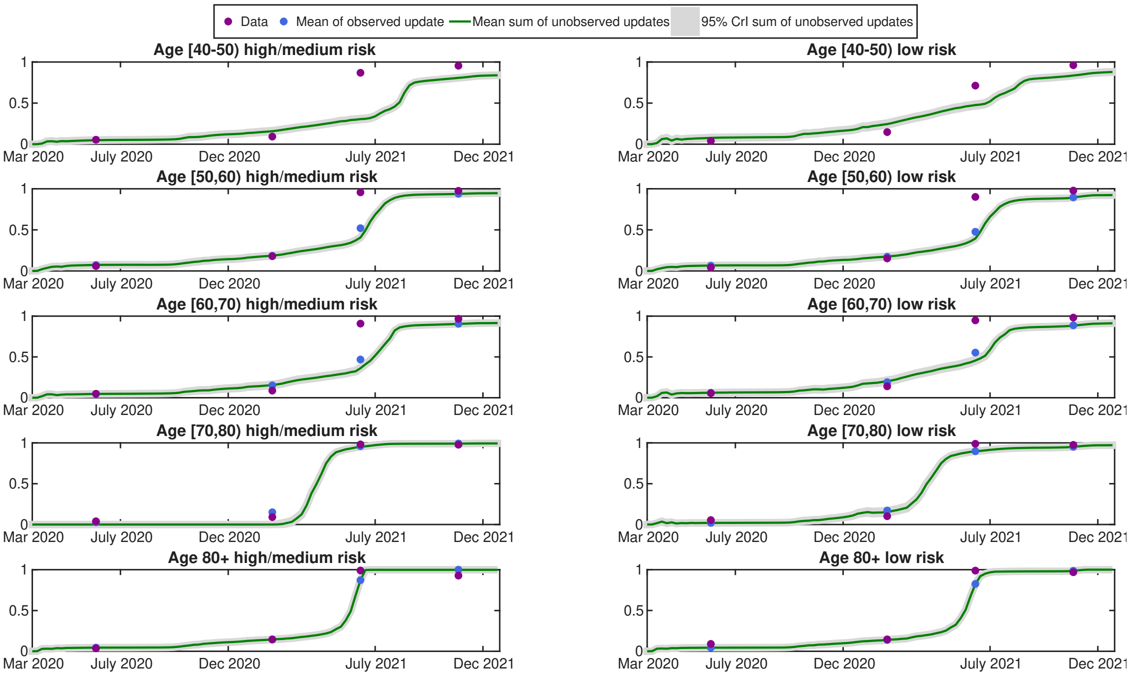



Figure S11: **Estimated seroprevalence by age-risk**. Estimates shown are combined to match data availability.

### S5 Additional top vaccine allocations

The following tables report the 20 best-performing vaccine allocations for each combination of total vaccination coverage and epidemiological scenario. Within each table, all allocations vaccinate the same proportion of the population and are ranked from the lowest to the highest posterior mean cumulative hospitalizations. The first-ranked allocation is therefore the optimal grid allocation reported in the main text Section 7.3. Vaccination coverages are shown separately for the H+M and L groups, while outcome uncertainty is summarized using the 2.5th and 97.5th percentiles across the 300 posterior ensemble draws.

Table S4: Top 20 allocations at 15% total vaccination coverage, with waning and $\zeta = 750$, ordered by posterior mean cumulative hospitalizations. Coverage entries are proportions within each age-risk group. The second row for each candidate reports the 2.5th–97.5th percentile interval. Relative hospitalization reduction and vaccines per hospitalization averted are calculated relative to the corresponding no-vaccination scenario.

| Rank | Risk | Vaccination coverage | | | | Stat | Infections | Hospitalizations | | | Vaccines per |
|---|---|---|---|---|---|---|---|---|---|---|---|
| | | $[20, 50)$ | $[50, 60)$ | $[60, 70)$ | 70+ | | frac. pop | Cum. | Rel. ↓ | Per pop. | Hosp. av. |
| 1 | H+M | 0.149 | 0.15 | 0.40 | 0.52 | Mean | 0.091 | 3782 | 0.926 | 0.0002 | 54 |
| | L | 0.05 | 0.15 | 0.34 | 0.50 | (2.5%–97.5%) | (0.003–0.485) | (0–24540) | – | (0.0000–0.0014) | – |
| 2 | H+M | 0.149 | 0.15 | 0.40 | 0.53 | Mean | 0.096 | 3951 | 0.923 | 0.0002 | 54 |
| | L | 0.03 | 0.15 | 0.40 | 0.51 | (2.5%–97.5%) | (0.003–0.492) | (0–24700) | – | (0.0000–0.0014) | – |
| 3 | H+M | 0.144 | 0.15 | 0.39 | 0.52 | Mean | 0.096 | 3980 | 0.922 | 0.0002 | 54 |
| | L | 0.04 | 0.15 | 0.38 | 0.50 | (2.5%–97.5%) | (0.003–0.491) | (0–25156) | – | (0.0000–0.0015) | – |
| 4 | H+M | 0.149 | 0.15 | 0.40 | 0.53 | Mean | 0.095 | 3987 | 0.922 | 0.0002 | 54 |
| | L | 0.05 | 0.15 | 0.37 | 0.46 | (2.5%–97.5%) | (0.003–0.491) | (0–25139) | – | (0.0000–0.0015) | – |
| 5 | H+M | 0.150 | 0.15 | 0.39 | 0.52 | Mean | 0.097 | 4016 | 0.922 | 0.0002 | 54 |
| | L | 0.04 | 0.15 | 0.37 | 0.51 | (2.5%–97.5%) | (0.003–0.492) | (0–25307) | – | (0.0000–0.0015) | – |
| 6 | H+M | 0.146 | 0.15 | 0.40 | 0.52 | Mean | 0.097 | 4019 | 0.922 | 0.0002 | 54 |
| | L | 0.04 | 0.15 | 0.36 | 0.52 | (2.5%–97.5%) | (0.003–0.494) | (0–25211) | – | (0.0000–0.0015) | – |
| 7 | H+M | 0.146 | 0.15 | 0.40 | 0.53 | Mean | 0.097 | 4031 | 0.921 | 0.0002 | 54 |
| | L | 0.04 | 0.15 | 0.39 | 0.48 | (2.5%–97.5%) | (0.003–0.493) | (0–25112) | – | (0.0000–0.0015) | – |
| 8 | H+M | 0.148 | 0.15 | 0.40 | 0.52 | Mean | 0.095 | 4033 | 0.921 | 0.0002 | 54 |
| | L | 0.05 | 0.15 | 0.40 | 0.43 | (2.5%–97.5%) | (0.003–0.490) | (0–25505) | – | (0.0000–0.0015) | – |
| 9 | H+M | 0.142 | 0.15 | 0.39 | 0.53 | Mean | 0.097 | 4046 | 0.921 | 0.0002 | 54 |
| | L | 0.05 | 0.15 | 0.34 | 0.50 | (2.5%–97.5%) | (0.003–0.495) | (0–25485) | – | (0.0000–0.0015) | – |
| 10 | H+M | 0.148 | 0.15 | 0.40 | 0.51 | Mean | 0.096 | 4055 | 0.921 | 0.0002 | 54 |
| | L | 0.05 | 0.15 | 0.37 | 0.47 | (2.5%–97.5%) | (0.003–0.492) | (0–25640) | – | (0.0000–0.0015) | – |
| 11 | H+M | 0.143 | 0.15 | 0.40 | 0.50 | Mean | 0.096 | 4061 | 0.921 | 0.0002 | 54 |
| | L | 0.05 | 0.15 | 0.35 | 0.50 | (2.5%–97.5%) | (0.003–0.494) | (0–25710) | – | (0.0000–0.0015) | – |
| 12 | H+M | 0.148 | 0.15 | 0.39 | 0.53 | Mean | 0.098 | 4074 | 0.921 | 0.0002 | 54 |
| | L | 0.05 | 0.15 | 0.33 | 0.51 | (2.5%–97.5%) | (0.003–0.494) | (0–25449) | – | (0.0000–0.0015) | – |
| 13 | H+M | 0.149 | 0.15 | 0.40 | 0.60 | Mean | 0.105 | 4085 | 0.920 | 0.0002 | 54 |
| | L | 0.02 | 0.15 | 0.33 | 0.60 | (2.5%–97.5%) | (0.003–0.498) | (0–23926) | – | (0.0000–0.0014) | – |
| 14 | H+M | 0.145 | 0.15 | 0.40 | 0.53 | Mean | 0.098 | 4088 | 0.920 | 0.0002 | 54 |

Continued on the next page

Table S4 continued

| Rank | Risk | Vaccination coverage | | | | Stat | Infections | Hospitalizations | | | Vaccines per |
|---|---|---|---|---|---|---|---|---|---|---|---|
| | | $[20, 50)$ | $[50, 60)$ | $[60, 70)$ | 70+ | | frac. pop | Cum. | Rel. ↓ | Per pop. | Hosp. av. |
| | L | 0.05 | 0.15 | 0.32 | 0.52 | (2.5%–97.5%) | (0.003–0.494) | (0–25429) | – | (0.0000–0.0015) | – |
| 15 | H+M | 0.147 | 0.15 | 0.39 | 0.52 | Mean | 0.097 | 4101 | 0.920 | 0.0002 | 54 |
| | L | 0.05 | 0.15 | 0.36 | 0.48 | (2.5%–97.5%) | (0.003–0.495) | (0–25648) | – | (0.0000–0.0015) | – |
| 16 | H+M | 0.145 | 0.15 | 0.40 | 0.51 | Mean | 0.098 | 4101 | 0.920 | 0.0002 | 54 |
| | L | 0.04 | 0.15 | 0.39 | 0.49 | (2.5%–97.5%) | (0.003–0.496) | (0–25612) | – | (0.0000–0.0015) | – |
| 17 | H+M | 0.145 | 0.15 | 0.38 | 0.51 | Mean | 0.097 | 4107 | 0.920 | 0.0002 | 54 |
| | L | 0.05 | 0.15 | 0.35 | 0.50 | (2.5%–97.5%) | (0.003–0.495) | (0–25935) | – | (0.0000–0.0015) | – |
| 18 | H+M | 0.148 | 0.15 | 0.38 | 0.53 | Mean | 0.099 | 4107 | 0.920 | 0.0002 | 54 |
| | L | 0.04 | 0.15 | 0.36 | 0.52 | (2.5%–97.5%) | (0.003–0.495) | (0–25474) | – | (0.0000–0.0015) | – |
| 19 | H+M | 0.139 | 0.15 | 0.39 | 0.53 | Mean | 0.099 | 4109 | 0.920 | 0.0002 | 54 |
| | L | 0.04 | 0.14 | 0.39 | 0.50 | (2.5%–97.5%) | (0.003–0.496) | (0–25465) | – | (0.0000–0.0015) | – |
| 20 | H+M | 0.144 | 0.15 | 0.40 | 0.52 | Mean | 0.098 | 4110 | 0.920 | 0.0002 | 54 |
| | L | 0.05 | 0.15 | 0.35 | 0.49 | (2.5%–97.5%) | (0.003–0.496) | (0–25674) | – | (0.0000–0.0015) | – |

Table S5: Top 20 allocations at 15% total vaccination coverage, with no waning and $\zeta = 750$, ordered by posterior mean cumulative hospitalizations. Coverage entries are proportions within each age-risk group. The second row for each candidate reports the 2.5th–97.5th percentile interval. Relative hospitalization reduction and vaccines per hospitalization averted are calculated relative to the corresponding no-vaccination scenario.

| Rank | Risk | Vaccination coverage | | | | Stat | Infections | Hospitalizations | | | Vaccines per |
|---|---|---|---|---|---|---|---|---|---|---|---|
| | | $[20, 50)$ | $[50, 60)$ | $[60, 70)$ | 70+ | | frac. pop | Cum. | Rel. ↓ | Per pop. | Hosp. av. |
| 1 | H+M | 0.149 | 0.15 | 0.40 | 0.52 | Mean | 0.090 | 3769 | 0.926 | 0.0002 | 54 |
| | L | 0.05 | 0.15 | 0.34 | 0.50 | (2.5%–97.5%) | (0.003–0.482) | (0–24411) | – | (0.0000–0.0014) | – |
| 2 | H+M | 0.149 | 0.15 | 0.40 | 0.53 | Mean | 0.096 | 3935 | 0.923 | 0.0002 | 54 |
| | L | 0.03 | 0.15 | 0.40 | 0.51 | (2.5%–97.5%) | (0.003–0.489) | (0–24547) | – | (0.0000–0.0014) | – |
| 3 | H+M | 0.144 | 0.15 | 0.39 | 0.52 | Mean | 0.095 | 3964 | 0.922 | 0.0002 | 54 |
| | L | 0.04 | 0.15 | 0.38 | 0.50 | (2.5%–97.5%) | (0.003–0.488) | (0–25009) | – | (0.0000–0.0015) | – |
| 4 | H+M | 0.149 | 0.15 | 0.40 | 0.53 | Mean | 0.095 | 3973 | 0.922 | 0.0002 | 54 |
| | L | 0.05 | 0.15 | 0.37 | 0.46 | (2.5%–97.5%) | (0.003–0.487) | (0–25003) | – | (0.0000–0.0015) | – |
| 5 | H+M | 0.150 | 0.15 | 0.39 | 0.52 | Mean | 0.096 | 4000 | 0.922 | 0.0002 | 55 |
| | L | 0.04 | 0.15 | 0.37 | 0.51 | (2.5%–97.5%) | (0.003–0.488) | (0–25155) | – | (0.0000–0.0015) | – |
| 6 | H+M | 0.146 | 0.15 | 0.40 | 0.52 | Mean | 0.096 | 4003 | 0.922 | 0.0002 | 55 |
| | L | 0.04 | 0.15 | 0.36 | 0.52 | (2.5%–97.5%) | (0.003–0.491) | (0–25090) | – | (0.0000–0.0015) | – |
| 7 | H+M | 0.146 | 0.15 | 0.40 | 0.53 | Mean | 0.097 | 4016 | 0.921 | 0.0002 | 55 |
| | L | 0.04 | 0.15 | 0.39 | 0.48 | (2.5%–97.5%) | (0.003–0.490) | (0–24995) | – | (0.0000–0.0015) | – |
| 8 | H+M | 0.148 | 0.15 | 0.40 | 0.52 | Mean | 0.095 | 4017 | 0.921 | 0.0002 | 55 |
| | L | 0.05 | 0.15 | 0.40 | 0.43 | (2.5%–97.5%) | (0.003–0.487) | (0–25252) | – | (0.0000–0.0015) | – |
| 9 | H+M | 0.142 | 0.15 | 0.39 | 0.53 | Mean | 0.096 | 4031 | 0.921 | 0.0002 | 55 |
| | L | 0.05 | 0.15 | 0.34 | 0.50 | (2.5%–97.5%) | (0.003–0.492) | (0–25317) | – | (0.0000–0.0015) | – |
| 10 | H+M | 0.148 | 0.15 | 0.40 | 0.51 | Mean | 0.096 | 4040 | 0.921 | 0.0002 | 55 |
| | L | 0.05 | 0.15 | 0.37 | 0.47 | (2.5%–97.5%) | (0.003–0.489) | (0–25518) | – | (0.0000–0.0015) | – |
| 11 | H+M | 0.143 | 0.15 | 0.40 | 0.50 | Mean | 0.095 | 4046 | 0.921 | 0.0002 | 55 |
| | L | 0.05 | 0.15 | 0.35 | 0.50 | (2.5%–97.5%) | (0.003–0.491) | (0–25569) | – | (0.0000–0.0015) | – |
| 12 | H+M | 0.148 | 0.15 | 0.39 | 0.53 | Mean | 0.097 | 4059 | 0.920 | 0.0002 | 55 |
| | L | 0.05 | 0.15 | 0.33 | 0.51 | (2.5%–97.5%) | (0.003–0.491) | (0–25284) | – | (0.0000–0.0015) | – |
| 13 | H+M | 0.149 | 0.15 | 0.40 | 0.60 | Mean | 0.104 | 4070 | 0.920 | 0.0002 | 55 |
| | L | 0.02 | 0.15 | 0.33 | 0.60 | (2.5%–97.5%) | (0.003–0.495) | (0–23806) | – | (0.0000–0.0014) | – |

Continued on the next page

Table S5 continued

| Rank | Risk | Vaccination coverage | | | | Stat | Infections | Hospitalizations | | | Vaccines per |
|---|---|---|---|---|---|---|---|---|---|---|---|
| | | $[20, 50)$ | $[50, 60)$ | $[60, 70)$ | 70+ | | frac. pop | Cum. | Rel. ↓ | Per pop. | Hosp. av. |
| 14 | H+M | 0.145 | 0.15 | 0.40 | 0.53 | Mean | 0.098 | 4073 | 0.920 | 0.0002 | 55 |
| | L | 0.05 | 0.15 | 0.32 | 0.52 | (2.5%–97.5%) | (0.003–0.491) | (0–25297) | – | (0.0000–0.0015) | – |
| 15 | H+M | 0.145 | 0.15 | 0.40 | 0.51 | Mean | 0.097 | 4085 | 0.920 | 0.0002 | 55 |
| | L | 0.04 | 0.15 | 0.39 | 0.49 | (2.5%–97.5%) | (0.003–0.493) | (0–25480) | – | (0.0000–0.0015) | – |
| 16 | H+M | 0.147 | 0.15 | 0.39 | 0.52 | Mean | 0.097 | 4085 | 0.920 | 0.0002 | 55 |
| | L | 0.05 | 0.15 | 0.36 | 0.48 | (2.5%–97.5%) | (0.003–0.492) | (0–25482) | – | (0.0000–0.0015) | – |
| 17 | H+M | 0.148 | 0.15 | 0.38 | 0.53 | Mean | 0.099 | 4091 | 0.920 | 0.0002 | 55 |
| | L | 0.04 | 0.15 | 0.36 | 0.52 | (2.5%–97.5%) | (0.003–0.492) | (0–25359) | – | (0.0000–0.0015) | – |
| 18 | H+M | 0.145 | 0.15 | 0.38 | 0.51 | Mean | 0.097 | 4092 | 0.920 | 0.0002 | 55 |
| | L | 0.05 | 0.15 | 0.35 | 0.50 | (2.5%–97.5%) | (0.003–0.492) | (0–25781) | – | (0.0000–0.0015) | – |
| 19 | H+M | 0.139 | 0.15 | 0.39 | 0.53 | Mean | 0.098 | 4092 | 0.920 | 0.0002 | 55 |
| | L | 0.04 | 0.14 | 0.39 | 0.50 | (2.5%–97.5%) | (0.003–0.493) | (0–25337) | – | (0.0000–0.0015) | – |
| 20 | H+M | 0.144 | 0.15 | 0.40 | 0.52 | Mean | 0.097 | 4094 | 0.920 | 0.0002 | 55 |
| | L | 0.05 | 0.15 | 0.35 | 0.49 | (2.5%–97.5%) | (0.003–0.493) | (0–25538) | – | (0.0000–0.0015) | – |

Table S6: Top 20 allocations at 15% total vaccination coverage, with waning and $\zeta = 2000$, ordered by posterior mean cumulative hospitalizations. Coverage entries are proportions within each age-risk group. The second row for each candidate reports the 2.5th–97.5th percentile interval. Relative hospitalization reduction and vaccines per hospitalization averted are calculated relative to the corresponding no-vaccination scenario.

| Rank | Risk | Vaccination coverage | | | | Stat | Infections | Hospitalizations | | | Vaccines per |
|---|---|---|---|---|---|---|---|---|---|---|---|
| | | $[20, 50)$ | $[50, 60)$ | $[60, 70)$ | 70+ | | frac. pop | Cum. | Rel. ↓ | Per pop. | Hosp. av. |
| 1 | H+M | 0.144 | 0.15 | 0.39 | 0.60 | Mean | 0.457 | 22312 | 0.638 | 0.0013 | 65 |
| | L | 0.01 | 0.15 | 0.37 | 0.60 | (2.5%–97.5%) | (0.238–0.636) | (9197–36028) | – | (0.0005–0.0021) | – |
| 2 | H+M | 0.148 | 0.15 | 0.38 | 0.60 | Mean | 0.457 | 22352 | 0.637 | 0.0013 | 65 |
| | L | 0.01 | 0.15 | 0.38 | 0.59 | (2.5%–97.5%) | (0.239–0.636) | (9208–36109) | – | (0.0005–0.0021) | – |
| 3 | H+M | 0.149 | 0.15 | 0.39 | 0.59 | Mean | 0.456 | 22423 | 0.636 | 0.0013 | 65 |
| | L | 0.01 | 0.15 | 0.39 | 0.58 | (2.5%–97.5%) | (0.237–0.635) | (9256–36278) | – | (0.0005–0.0021) | – |
| 4 | H+M | 0.149 | 0.15 | 0.40 | 0.60 | Mean | 0.457 | 22439 | 0.636 | 0.0013 | 65 |
| | L | 0.02 | 0.15 | 0.33 | 0.60 | (2.5%–97.5%) | (0.241–0.635) | (9369–36109) | – | (0.0005–0.0021) | – |
| 5 | H+M | 0.124 | 0.14 | 0.39 | 0.60 | Mean | 0.460 | 22448 | 0.636 | 0.0013 | 65 |
| | L | 0.01 | 0.14 | 0.39 | 0.60 | (2.5%–97.5%) | (0.242–0.638) | (9259–36161) | – | (0.0005–0.0021) | – |
| 6 | H+M | 0.126 | 0.14 | 0.40 | 0.60 | Mean | 0.461 | 22467 | 0.636 | 0.0013 | 65 |
| | L | 0.01 | 0.13 | 0.40 | 0.60 | (2.5%–97.5%) | (0.243–0.638) | (9446–36034) | – | (0.0006–0.0021) | – |
| 7 | H+M | 0.147 | 0.15 | 0.39 | 0.60 | Mean | 0.456 | 22478 | 0.635 | 0.0013 | 65 |
| | L | 0.02 | 0.15 | 0.35 | 0.58 | (2.5%–97.5%) | (0.237–0.635) | (9263–36283) | – | (0.0005–0.0021) | – |
| 8 | H+M | 0.139 | 0.15 | 0.39 | 0.60 | Mean | 0.460 | 22523 | 0.635 | 0.0013 | 65 |
| | L | 0.01 | 0.15 | 0.38 | 0.59 | (2.5%–97.5%) | (0.247–0.637) | (9451–36164) | – | (0.0006–0.0021) | – |
| 9 | H+M | 0.126 | 0.15 | 0.39 | 0.60 | Mean | 0.459 | 22560 | 0.634 | 0.0013 | 66 |
| | L | 0.02 | 0.14 | 0.36 | 0.59 | (2.5%–97.5%) | (0.240–0.638) | (9306–36387) | – | (0.0005–0.0021) | – |
| 10 | H+M | 0.130 | 0.15 | 0.40 | 0.60 | Mean | 0.462 | 22575 | 0.634 | 0.0013 | 66 |
| | L | 0.01 | 0.15 | 0.38 | 0.59 | (2.5%–97.5%) | (0.247–0.637) | (9687–36152) | – | (0.0006–0.0021) | – |
| 11 | H+M | 0.146 | 0.15 | 0.40 | 0.59 | Mean | 0.459 | 22589 | 0.634 | 0.0013 | 66 |
| | L | 0.01 | 0.15 | 0.38 | 0.59 | (2.5%–97.5%) | (0.245–0.636) | (9544–36222) | – | (0.0006–0.0021) | – |
| 12 | H+M | 0.150 | 0.15 | 0.39 | 0.60 | Mean | 0.454 | 22591 | 0.634 | 0.0013 | 66 |
| | L | 0.03 | 0.15 | 0.33 | 0.56 | (2.5%–97.5%) | (0.234–0.635) | (9199–36639) | – | (0.0005–0.0021) | – |
| 13 | H+M | 0.117 | 0.15 | 0.39 | 0.60 | Mean | 0.463 | 22614 | 0.633 | 0.0013 | 66 |
| | L | 0.01 | 0.14 | 0.39 | 0.60 | (2.5%–97.5%) | (0.245–0.639) | (9527–36233) | – | (0.0006–0.0021) | – |

Continued on the next page

Table S6 continued

| Rank | Risk | Vaccination coverage | | | | Stat | Infections | Hospitalizations | | | Vaccines per |
|---|---|---|---|---|---|---|---|---|---|---|---|
| | | $[20, 50)$ | $[50, 60)$ | $[60, 70)$ | 70+ | | frac. pop | Cum. | Rel. ↓ | Per pop. | Hosp. av. |
| 14 | H+M | 0.125 | 0.15 | 0.39 | 0.60 | Mean | 0.459 | 22623 | 0.633 | 0.0013 | 66 |
| | L | 0.02 | 0.13 | 0.39 | 0.57 | (2.5%–97.5%) | (0.240–0.638) | (9312–36472) | – | (0.0005–0.0021) | – |
| 15 | H+M | 0.119 | 0.15 | 0.40 | 0.60 | Mean | 0.464 | 22633 | 0.633 | 0.0013 | 66 |
| | L | 0.01 | 0.13 | 0.40 | 0.60 | (2.5%–97.5%) | (0.251–0.638) | (9738–36114) | – | (0.0006–0.0021) | – |
| 16 | H+M | 0.124 | 0.15 | 0.40 | 0.60 | Mean | 0.462 | 22645 | 0.633 | 0.0013 | 66 |
| | L | 0.01 | 0.15 | 0.39 | 0.58 | (2.5%–97.5%) | (0.249–0.638) | (9564–36291) | – | (0.0006–0.0021) | – |
| 17 | H+M | 0.144 | 0.15 | 0.40 | 0.60 | Mean | 0.460 | 22650 | 0.633 | 0.0013 | 66 |
| | L | 0.02 | 0.15 | 0.34 | 0.59 | (2.5%–97.5%) | (0.245–0.636) | (9635–36243) | – | (0.0006–0.0021) | – |
| 18 | H+M | 0.128 | 0.15 | 0.40 | 0.60 | Mean | 0.461 | 22673 | 0.632 | 0.0013 | 66 |
| | L | 0.02 | 0.13 | 0.37 | 0.59 | (2.5%–97.5%) | (0.248–0.637) | (9549–36265) | – | (0.0006–0.0021) | – |
| 19 | H+M | 0.138 | 0.14 | 0.39 | 0.60 | Mean | 0.461 | 22678 | 0.632 | 0.0013 | 66 |
| | L | 0.02 | 0.14 | 0.35 | 0.60 | (2.5%–97.5%) | (0.248–0.637) | (9522–36293) | – | (0.0006–0.0021) | – |
| 20 | H+M | 0.149 | 0.15 | 0.39 | 0.60 | Mean | 0.456 | 22686 | 0.632 | 0.0013 | 66 |
| | L | 0.04 | 0.15 | 0.26 | 0.60 | (2.5%–97.5%) | (0.237–0.635) | (9377–36636) | – | (0.0005–0.0021) | – |

Table S7: Top 20 allocations at 20% total vaccination coverage, with waning and $\zeta = 750$, ordered by posterior mean cumulative hospitalizations. Coverage entries are proportions within each age-risk group. The second row for each candidate reports the 2.5th–97.5th percentile interval. Relative hospitalization reduction and vaccines per hospitalization averted are calculated relative to the corresponding no-vaccination scenario.

| Rank | Risk | Vaccination coverage | | | | Stat | Infections | Hospitalizations | | | Vaccines per |
|---|---|---|---|---|---|---|---|---|---|---|---|
| | | $[20, 50)$ | $[50, 60)$ | $[60, 70)$ | 70+ | | frac. pop | Cum. | Rel. ↓ | Per pop. | Hosp. av. |
| 1 | H+M | 0.219 | 0.22 | 0.47 | 0.53 | Mean | 0.034 | 1171 | 0.977 | 0.0001 | 68 |
| | L | 0.11 | 0.22 | 0.47 | 0.52 | (2.5%–97.5%) | (0.003–0.304) | (0–12407) | – | (0.0000–0.0007) | – |
| 2 | H+M | 0.220 | 0.22 | 0.47 | 0.65 | Mean | 0.038 | 1179 | 0.977 | 0.0001 | 68 |
| | L | 0.08 | 0.22 | 0.46 | 0.60 | (2.5%–97.5%) | (0.003–0.320) | (0–12078) | – | (0.0000–0.0007) | – |
| 3 | H+M | 0.220 | 0.22 | 0.47 | 0.65 | Mean | 0.037 | 1201 | 0.977 | 0.0001 | 68 |
| | L | 0.10 | 0.22 | 0.43 | 0.55 | (2.5%–97.5%) | (0.003–0.320) | (0–12354) | – | (0.0000–0.0007) | – |
| 4 | H+M | 0.219 | 0.22 | 0.47 | 0.65 | Mean | 0.038 | 1203 | 0.977 | 0.0001 | 68 |
| | L | 0.09 | 0.22 | 0.39 | 0.64 | (2.5%–97.5%) | (0.003–0.322) | (0–12210) | – | (0.0000–0.0007) | – |
| 5 | H+M | 0.219 | 0.22 | 0.46 | 0.65 | Mean | 0.039 | 1209 | 0.976 | 0.0001 | 68 |
| | L | 0.08 | 0.22 | 0.42 | 0.65 | (2.5%–97.5%) | (0.003–0.323) | (0–12162) | – | (0.0000–0.0007) | – |
| 6 | H+M | 0.220 | 0.22 | 0.47 | 0.63 | Mean | 0.038 | 1215 | 0.976 | 0.0001 | 68 |
| | L | 0.08 | 0.22 | 0.46 | 0.61 | (2.5%–97.5%) | (0.003–0.322) | (0–12315) | – | (0.0000–0.0007) | – |
| 7 | H+M | 0.219 | 0.22 | 0.47 | 0.65 | Mean | 0.038 | 1220 | 0.976 | 0.0001 | 68 |
| | L | 0.11 | 0.22 | 0.36 | 0.59 | (2.5%–97.5%) | (0.003–0.322) | (0–12463) | – | (0.0000–0.0007) | – |
| 8 | H+M | 0.219 | 0.22 | 0.46 | 0.65 | Mean | 0.038 | 1228 | 0.976 | 0.0001 | 68 |
| | L | 0.10 | 0.22 | 0.39 | 0.60 | (2.5%–97.5%) | (0.003–0.323) | (0–12424) | – | (0.0000–0.0007) | – |
| 9 | H+M | 0.219 | 0.22 | 0.47 | 0.64 | Mean | 0.038 | 1230 | 0.976 | 0.0001 | 68 |
| | L | 0.11 | 0.22 | 0.33 | 0.63 | (2.5%–97.5%) | (0.003–0.322) | (0–12458) | – | (0.0000–0.0007) | – |
| 10 | H+M | 0.217 | 0.22 | 0.47 | 0.65 | Mean | 0.039 | 1231 | 0.976 | 0.0001 | 68 |
| | L | 0.09 | 0.22 | 0.45 | 0.57 | (2.5%–97.5%) | (0.003–0.323) | (0–12374) | – | (0.0000–0.0007) | – |
| 11 | H+M | 0.218 | 0.22 | 0.47 | 0.64 | Mean | 0.039 | 1231 | 0.976 | 0.0001 | 68 |
| | L | 0.09 | 0.22 | 0.42 | 0.61 | (2.5%–97.5%) | (0.003–0.323) | (0–12359) | – | (0.0000–0.0007) | – |
| 12 | H+M | 0.219 | 0.22 | 0.47 | 0.63 | Mean | 0.038 | 1234 | 0.976 | 0.0001 | 68 |
| | L | 0.10 | 0.22 | 0.43 | 0.56 | (2.5%–97.5%) | (0.003–0.323) | (0–12622) | – | (0.0000–0.0007) | – |
| 13 | H+M | 0.218 | 0.22 | 0.46 | 0.64 | Mean | 0.039 | 1235 | 0.976 | 0.0001 | 68 |
| | L | 0.08 | 0.22 | 0.45 | 0.62 | (2.5%–97.5%) | (0.003–0.324) | (0–12313) | – | (0.0000–0.0007) | – |

Continued on the next page

Table S7 continued

| Rank | Risk | Vaccination coverage | | | | Stat | Infections | Hospitalizations | | | Vaccines per |
|---|---|---|---|---|---|---|---|---|---|---|---|
| | | $[20, 50)$ | $[50, 60)$ | $[60, 70)$ | 70+ | | frac. pop | Cum. | Rel. ↓ | Per pop. | Hosp. av. |
| 14 | H+M | 0.216 | 0.22 | 0.47 | 0.65 | Mean | 0.039 | 1235 | 0.976 | 0.0001 | 68 |
| | L | 0.10 | 0.22 | 0.38 | 0.61 | (2.5%–97.5%) | (0.003–0.323) | (0–12393) | – | (0.0000–0.0007) | – |
| 15 | H+M | 0.220 | 0.22 | 0.46 | 0.64 | Mean | 0.039 | 1239 | 0.976 | 0.0001 | 68 |
| | L | 0.10 | 0.22 | 0.36 | 0.64 | (2.5%–97.5%) | (0.003–0.322) | (0–12391) | – | (0.0000–0.0007) | – |
| 16 | H+M | 0.219 | 0.22 | 0.47 | 0.61 | Mean | 0.038 | 1240 | 0.976 | 0.0001 | 68 |
| | L | 0.10 | 0.22 | 0.43 | 0.57 | (2.5%–97.5%) | (0.003–0.322) | (0–12680) | – | (0.0000–0.0007) | – |
| 17 | H+M | 0.205 | 0.21 | 0.47 | 0.65 | Mean | 0.039 | 1241 | 0.976 | 0.0001 | 68 |
| | L | 0.08 | 0.21 | 0.47 | 0.61 | (2.5%–97.5%) | (0.003–0.325) | (0–12297) | – | (0.0000–0.0007) | – |
| 18 | H+M | 0.219 | 0.22 | 0.47 | 0.64 | Mean | 0.038 | 1242 | 0.976 | 0.0001 | 68 |
| | L | 0.10 | 0.22 | 0.46 | 0.52 | (2.5%–97.5%) | (0.003–0.323) | (0–12621) | – | (0.0000–0.0007) | – |
| 19 | H+M | 0.206 | 0.22 | 0.47 | 0.65 | Mean | 0.038 | 1242 | 0.976 | 0.0001 | 68 |
| | L | 0.11 | 0.22 | 0.44 | 0.50 | (2.5%–97.5%) | (0.003–0.323) | (0–12685) | – | (0.0000–0.0007) | – |
| 20 | H+M | 0.220 | 0.22 | 0.45 | 0.65 | Mean | 0.039 | 1242 | 0.976 | 0.0001 | 68 |
| | L | 0.09 | 0.22 | 0.42 | 0.61 | (2.5%–97.5%) | (0.003–0.324) | (0–12407) | – | (0.0000–0.0007) | – |

Table S8: Top 20 allocations at 20% total vaccination coverage, with no waning and $\zeta = 750$, ordered by posterior mean cumulative hospitalizations. Coverage entries are proportions within each age-risk group. The second row for each candidate reports the 2.5th–97.5th percentile interval. Relative hospitalization reduction and vaccines per hospitalization averted are calculated relative to the corresponding no-vaccination scenario.

| Rank | Risk | Vaccination coverage | | | | Stat | Infections | Hospitalizations | | | Vaccines per |
|---|---|---|---|---|---|---|---|---|---|---|---|
| | | $[20, 50)$ | $[50, 60)$ | $[60, 70)$ | 70+ | | frac. pop | Cum. | Rel. ↓ | Per pop. | Hosp. av. |
| 1 | H+M | 0.219 | 0.22 | 0.47 | 0.53 | Mean | 0.034 | 1168 | 0.977 | 0.0001 | 69 |
| | L | 0.11 | 0.22 | 0.47 | 0.52 | (2.5%–97.5%) | (0.003–0.303) | (0–12376) | – | (0.0000–0.0007) | – |
| 2 | H+M | 0.220 | 0.22 | 0.47 | 0.65 | Mean | 0.038 | 1176 | 0.977 | 0.0001 | 69 |
| | L | 0.08 | 0.22 | 0.46 | 0.60 | (2.5%–97.5%) | (0.003–0.319) | (0–12046) | – | (0.0000–0.0007) | – |
| 3 | H+M | 0.220 | 0.22 | 0.47 | 0.65 | Mean | 0.037 | 1198 | 0.977 | 0.0001 | 69 |
| | L | 0.10 | 0.22 | 0.43 | 0.55 | (2.5%–97.5%) | (0.003–0.319) | (0–12322) | – | (0.0000–0.0007) | – |
| 4 | H+M | 0.219 | 0.22 | 0.47 | 0.65 | Mean | 0.038 | 1200 | 0.976 | 0.0001 | 69 |
| | L | 0.09 | 0.22 | 0.39 | 0.64 | (2.5%–97.5%) | (0.003–0.321) | (0–12178) | – | (0.0000–0.0007) | – |
| 5 | H+M | 0.219 | 0.22 | 0.46 | 0.65 | Mean | 0.038 | 1205 | 0.976 | 0.0001 | 69 |
| | L | 0.08 | 0.22 | 0.42 | 0.65 | (2.5%–97.5%) | (0.003–0.322) | (0–12120) | – | (0.0000–0.0007) | – |
| 6 | H+M | 0.220 | 0.22 | 0.47 | 0.63 | Mean | 0.038 | 1212 | 0.976 | 0.0001 | 69 |
| | L | 0.08 | 0.22 | 0.46 | 0.61 | (2.5%–97.5%) | (0.003–0.321) | (0–12285) | – | (0.0000–0.0007) | – |
| 7 | H+M | 0.219 | 0.22 | 0.47 | 0.65 | Mean | 0.038 | 1217 | 0.976 | 0.0001 | 69 |
| | L | 0.11 | 0.22 | 0.36 | 0.59 | (2.5%–97.5%) | (0.003–0.320) | (0–12433) | – | (0.0000–0.0007) | – |
| 8 | H+M | 0.219 | 0.22 | 0.46 | 0.65 | Mean | 0.038 | 1224 | 0.976 | 0.0001 | 69 |
| | L | 0.10 | 0.22 | 0.39 | 0.60 | (2.5%–97.5%) | (0.003–0.322) | (0–12391) | – | (0.0000–0.0007) | – |
| 9 | H+M | 0.219 | 0.22 | 0.47 | 0.64 | Mean | 0.038 | 1227 | 0.976 | 0.0001 | 69 |
| | L | 0.11 | 0.22 | 0.33 | 0.63 | (2.5%–97.5%) | (0.003–0.320) | (0–12418) | – | (0.0000–0.0007) | – |
| 10 | H+M | 0.217 | 0.22 | 0.47 | 0.65 | Mean | 0.038 | 1228 | 0.976 | 0.0001 | 69 |
| | L | 0.09 | 0.22 | 0.45 | 0.57 | (2.5%–97.5%) | (0.003–0.322) | (0–12335) | – | (0.0000–0.0007) | – |
| 11 | H+M | 0.218 | 0.22 | 0.47 | 0.64 | Mean | 0.039 | 1228 | 0.976 | 0.0001 | 69 |
| | L | 0.09 | 0.22 | 0.42 | 0.61 | (2.5%–97.5%) | (0.003–0.322) | (0–12321) | – | (0.0000–0.0007) | – |
| 12 | H+M | 0.219 | 0.22 | 0.47 | 0.63 | Mean | 0.038 | 1231 | 0.976 | 0.0001 | 69 |
| | L | 0.10 | 0.22 | 0.43 | 0.56 | (2.5%–97.5%) | (0.003–0.322) | (0–12586) | – | (0.0000–0.0007) | – |
| 13 | H+M | 0.218 | 0.22 | 0.46 | 0.64 | Mean | 0.039 | 1232 | 0.976 | 0.0001 | 69 |
| | L | 0.08 | 0.22 | 0.45 | 0.62 | (2.5%–97.5%) | (0.003–0.323) | (0–12271) | – | (0.0000–0.0007) | – |

Continued on the next page

Table S8 continued

| Rank | Risk | Vaccination coverage | | | | Stat | Infections | Hospitalizations | | | Vaccines per |
|---|---|---|---|---|---|---|---|---|---|---|---|
| | | $[20, 50)$ | $[50, 60)$ | $[60, 70)$ | 70+ | | frac. pop | Cum. | Rel. ↓ | Per pop. | Hosp. av. |
| 14 | H+M | 0.216 | 0.22 | 0.47 | 0.65 | Mean | 0.039 | 1232 | 0.976 | 0.0001 | 69 |
| | L | 0.10 | 0.22 | 0.38 | 0.61 | (2.5%–97.5%) | (0.003–0.322) | (0–12363) | – | (0.0000–0.0007) | – |
| 15 | H+M | 0.220 | 0.22 | 0.46 | 0.64 | Mean | 0.039 | 1235 | 0.976 | 0.0001 | 69 |
| | L | 0.10 | 0.22 | 0.36 | 0.64 | (2.5%–97.5%) | (0.003–0.321) | (0–12363) | – | (0.0000–0.0007) | – |
| 16 | H+M | 0.219 | 0.22 | 0.47 | 0.61 | Mean | 0.038 | 1237 | 0.976 | 0.0001 | 69 |
| | L | 0.10 | 0.22 | 0.43 | 0.57 | (2.5%–97.5%) | (0.003–0.321) | (0–12650) | – | (0.0000–0.0007) | – |
| 17 | H+M | 0.205 | 0.21 | 0.47 | 0.65 | Mean | 0.039 | 1237 | 0.976 | 0.0001 | 69 |
| | L | 0.08 | 0.21 | 0.47 | 0.61 | (2.5%–97.5%) | (0.003–0.324) | (0–12269) | – | (0.0000–0.0007) | – |
| 18 | H+M | 0.219 | 0.22 | 0.47 | 0.64 | Mean | 0.038 | 1238 | 0.976 | 0.0001 | 69 |
| | L | 0.10 | 0.22 | 0.46 | 0.52 | (2.5%–97.5%) | (0.003–0.321) | (0–12583) | – | (0.0000–0.0007) | – |
| 19 | H+M | 0.220 | 0.22 | 0.45 | 0.65 | Mean | 0.039 | 1238 | 0.976 | 0.0001 | 69 |
| | L | 0.09 | 0.22 | 0.42 | 0.61 | (2.5%–97.5%) | (0.003–0.323) | (0–12370) | – | (0.0000–0.0007) | – |
| 20 | H+M | 0.206 | 0.22 | 0.47 | 0.65 | Mean | 0.038 | 1238 | 0.976 | 0.0001 | 69 |
| | L | 0.11 | 0.22 | 0.44 | 0.50 | (2.5%–97.5%) | (0.003–0.322) | (0–12659) | – | (0.0000–0.0007) | – |

Table S9: Top 20 allocations at 20% total vaccination coverage, with waning and $\zeta = 2000$, ordered by posterior mean cumulative hospitalizations. Coverage entries are proportions within each age-risk group. The second row for each candidate reports the 2.5th–97.5th percentile interval. Relative hospitalization reduction and vaccines per hospitalization averted are calculated relative to the corresponding no-vaccination scenario.

| Rank | Risk | Vaccination coverage | | | | Stat | Infections | Hospitalizations | | | Vaccines per |
|---|---|---|---|---|---|---|---|---|---|---|---|
| | | $[20, 50)$ | $[50, 60)$ | $[60, 70)$ | 70+ | | frac. pop | Cum. | Rel. ↓ | Per pop. | Hosp. av. |
| 1 | H+M | 0.208 | 0.22 | 0.47 | 0.67 | Mean | 0.359 | 15489 | 0.683 | 0.0009 | 102 |
| | L | 0.07 | 0.22 | 0.44 | 0.66 | (2.5%–97.5%) | (0.119–0.577) | (3774–29526) | – | (0.0002–0.0017) | – |
| 2 | H+M | 0.207 | 0.22 | 0.47 | 0.67 | Mean | 0.359 | 15526 | 0.683 | 0.0009 | 102 |
| | L | 0.07 | 0.21 | 0.47 | 0.64 | (2.5%–97.5%) | (0.119–0.577) | (3788–29610) | – | (0.0002–0.0017) | – |
| 3 | H+M | 0.207 | 0.21 | 0.47 | 0.67 | Mean | 0.360 | 15638 | 0.680 | 0.0009 | 103 |
| | L | 0.08 | 0.21 | 0.41 | 0.67 | (2.5%–97.5%) | (0.120–0.578) | (3912–29732) | – | (0.0002–0.0017) | – |
| 4 | H+M | 0.200 | 0.22 | 0.47 | 0.67 | Mean | 0.365 | 15643 | 0.680 | 0.0009 | 103 |
| | L | 0.06 | 0.22 | 0.47 | 0.67 | (2.5%–97.5%) | (0.126–0.579) | (4003–29424) | – | (0.0002–0.0017) | – |
| 5 | H+M | 0.209 | 0.22 | 0.47 | 0.67 | Mean | 0.358 | 15657 | 0.680 | 0.0009 | 103 |
| | L | 0.09 | 0.21 | 0.38 | 0.66 | (2.5%–97.5%) | (0.118–0.577) | (3825–29926) | – | (0.0002–0.0018) | – |
| 6 | H+M | 0.202 | 0.22 | 0.47 | 0.67 | Mean | 0.363 | 15722 | 0.679 | 0.0009 | 103 |
| | L | 0.07 | 0.22 | 0.45 | 0.65 | (2.5%–97.5%) | (0.123–0.579) | (4036–29665) | – | (0.0002–0.0017) | – |
| 7 | H+M | 0.207 | 0.22 | 0.47 | 0.66 | Mean | 0.361 | 15729 | 0.678 | 0.0009 | 103 |
| | L | 0.07 | 0.22 | 0.47 | 0.63 | (2.5%–97.5%) | (0.119–0.578) | (3914–29899) | – | (0.0002–0.0018) | – |
| 8 | H+M | 0.206 | 0.22 | 0.46 | 0.67 | Mean | 0.362 | 15730 | 0.678 | 0.0009 | 103 |
| | L | 0.07 | 0.22 | 0.46 | 0.64 | (2.5%–97.5%) | (0.121–0.578) | (3964–29770) | – | (0.0002–0.0017) | – |
| 9 | H+M | 0.207 | 0.22 | 0.47 | 0.65 | Mean | 0.361 | 15758 | 0.678 | 0.0009 | 103 |
| | L | 0.07 | 0.21 | 0.47 | 0.65 | (2.5%–97.5%) | (0.119–0.578) | (3932–29937) | – | (0.0002–0.0018) | – |
| 10 | H+M | 0.206 | 0.22 | 0.46 | 0.66 | Mean | 0.363 | 15761 | 0.678 | 0.0009 | 103 |
| | L | 0.07 | 0.21 | 0.46 | 0.66 | (2.5%–97.5%) | (0.121–0.579) | (3979–29826) | – | (0.0002–0.0017) | – |
| 11 | H+M | 0.197 | 0.22 | 0.47 | 0.67 | Mean | 0.366 | 15775 | 0.678 | 0.0009 | 103 |
| | L | 0.07 | 0.20 | 0.46 | 0.67 | (2.5%–97.5%) | (0.126–0.580) | (4171–29600) | – | (0.0002–0.0017) | – |
| 12 | H+M | 0.205 | 0.22 | 0.47 | 0.67 | Mean | 0.361 | 15783 | 0.677 | 0.0009 | 103 |
| | L | 0.08 | 0.22 | 0.43 | 0.63 | (2.5%–97.5%) | (0.121–0.578) | (3937–29952) | – | (0.0002–0.0018) | – |
| 13 | H+M | 0.207 | 0.22 | 0.47 | 0.64 | Mean | 0.359 | 15785 | 0.677 | 0.0009 | 103 |
| | L | 0.07 | 0.22 | 0.47 | 0.64 | (2.5%–97.5%) | (0.116–0.579) | (3831–30201) | – | (0.0002–0.0018) | – |

Continued on the next page

Table S9 continued

| Rank | Risk | Vaccination coverage | | | | Stat | Infections | Hospitalizations | | | Vaccines per |
|---|---|---|---|---|---|---|---|---|---|---|---|
| | | $[20, 50)$ | $[50, 60)$ | $[60, 70)$ | 70+ | | frac. pop | Cum. | Rel. ↓ | Per pop. | Hosp. av. |
| 14 | H+M | 0.204 | 0.21 | 0.47 | 0.66 | Mean | 0.364 | 15799 | 0.677 | 0.0009 | 103 |
| | L | 0.07 | 0.21 | 0.46 | 0.66 | (2.5%–97.5%) | (0.123–0.579) | (4072–29811) | – | (0.0002–0.0017) | – |
| 15 | H+M | 0.205 | 0.22 | 0.47 | 0.66 | Mean | 0.361 | 15810 | 0.677 | 0.0009 | 103 |
| | L | 0.08 | 0.21 | 0.43 | 0.65 | (2.5%–97.5%) | (0.121–0.578) | (3962–30027) | – | (0.0002–0.0018) | – |
| 16 | H+M | 0.204 | 0.22 | 0.46 | 0.67 | Mean | 0.363 | 15815 | 0.677 | 0.0009 | 103 |
| | L | 0.08 | 0.21 | 0.42 | 0.66 | (2.5%–97.5%) | (0.123–0.579) | (4060–29851) | – | (0.0002–0.0017) | – |
| 17 | H+M | 0.201 | 0.22 | 0.47 | 0.67 | Mean | 0.364 | 15817 | 0.677 | 0.0009 | 103 |
| | L | 0.08 | 0.21 | 0.41 | 0.67 | (2.5%–97.5%) | (0.124–0.579) | (4090–29808) | – | (0.0002–0.0017) | – |
| 18 | H+M | 0.208 | 0.22 | 0.46 | 0.67 | Mean | 0.361 | 15817 | 0.677 | 0.0009 | 103 |
| | L | 0.08 | 0.22 | 0.44 | 0.62 | (2.5%–97.5%) | (0.120–0.578) | (3956–30069) | – | (0.0002–0.0018) | – |
| 19 | H+M | 0.204 | 0.22 | 0.47 | 0.67 | Mean | 0.361 | 15820 | 0.677 | 0.0009 | 103 |
| | L | 0.08 | 0.21 | 0.46 | 0.61 | (2.5%–97.5%) | (0.120–0.578) | (3966–30042) | – | (0.0002–0.0018) | – |
| 20 | H+M | 0.202 | 0.21 | 0.46 | 0.67 | Mean | 0.366 | 15825 | 0.677 | 0.0009 | 103 |
| | L | 0.07 | 0.21 | 0.45 | 0.67 | (2.5%–97.5%) | (0.127–0.579) | (4187–29676) | – | (0.0002–0.0017) | – |

Table S10: Top 20 allocations at 25% total vaccination coverage, with waning and $\zeta = 750$, ordered by posterior mean cumulative hospitalizations. Coverage entries are proportions within each age-risk group. The second row for each candidate reports the 2.5th–97.5th percentile interval. Relative hospitalization reduction and vaccines per hospitalization averted are calculated relative to the corresponding no-vaccination scenario.

| Rank | Risk | Vaccination coverage | | | | Stat | Infections | Hospitalizations | | | Vaccines per |
|---|---|---|---|---|---|---|---|---|---|---|---|
| | | $[20, 50)$ | $[50, 60)$ | $[60, 70)$ | 70+ | | frac. pop | Cum. | Rel. ↓ | Per pop. | Hosp. av. |
| 1 | H+M | 0.279 | 0.28 | 0.53 | 0.73 | Mean | 0.016 | 354 | 0.993 | 0.0000 | 84 |
| | L | 0.15 | 0.28 | 0.51 | 0.66 | (2.5%–97.5%) | (0.003–0.172) | (0–4955) | – | (0.0000–0.0003) | – |
| 2 | H+M | 0.280 | 0.28 | 0.53 | 0.72 | Mean | 0.016 | 355 | 0.993 | 0.0000 | 84 |
| | L | 0.15 | 0.28 | 0.48 | 0.70 | (2.5%–97.5%) | (0.003–0.175) | (0–4961) | – | (0.0000–0.0003) | – |
| 3 | H+M | 0.279 | 0.28 | 0.53 | 0.71 | Mean | 0.016 | 358 | 0.993 | 0.0000 | 84 |
| | L | 0.15 | 0.28 | 0.51 | 0.67 | (2.5%–97.5%) | (0.003–0.173) | (0–4983) | – | (0.0000–0.0003) | – |
| 4 | H+M | 0.279 | 0.28 | 0.53 | 0.73 | Mean | 0.016 | 359 | 0.993 | 0.0000 | 84 |
| | L | 0.17 | 0.28 | 0.48 | 0.61 | (2.5%–97.5%) | (0.003–0.171) | (0–5078) | – | (0.0000–0.0003) | – |
| 5 | H+M | 0.280 | 0.28 | 0.53 | 0.73 | Mean | 0.016 | 359 | 0.993 | 0.0000 | 84 |
| | L | 0.18 | 0.28 | 0.35 | 0.72 | (2.5%–97.5%) | (0.003–0.168) | (0–5027) | – | (0.0000–0.0003) | – |
| 6 | H+M | 0.278 | 0.28 | 0.53 | 0.73 | Mean | 0.016 | 360 | 0.993 | 0.0000 | 84 |
| | L | 0.16 | 0.28 | 0.44 | 0.70 | (2.5%–97.5%) | (0.003–0.175) | (0–5047) | – | (0.0000–0.0003) | – |
| 7 | H+M | 0.280 | 0.28 | 0.53 | 0.72 | Mean | 0.016 | 361 | 0.993 | 0.0000 | 84 |
| | L | 0.17 | 0.28 | 0.45 | 0.65 | (2.5%–97.5%) | (0.003–0.175) | (0–5067) | – | (0.0000–0.0003) | – |
| 8 | H+M | 0.276 | 0.28 | 0.53 | 0.73 | Mean | 0.016 | 362 | 0.993 | 0.0000 | 84 |
| | L | 0.14 | 0.28 | 0.53 | 0.68 | (2.5%–97.5%) | (0.003–0.178) | (0–4971) | – | (0.0000–0.0003) | – |
| 9 | H+M | 0.279 | 0.28 | 0.53 | 0.71 | Mean | 0.016 | 362 | 0.993 | 0.0000 | 84 |
| | L | 0.17 | 0.28 | 0.48 | 0.62 | (2.5%–97.5%) | (0.003–0.173) | (0–5135) | – | (0.0000–0.0003) | – |
| 10 | H+M | 0.280 | 0.28 | 0.52 | 0.73 | Mean | 0.016 | 362 | 0.993 | 0.0000 | 84 |
| | L | 0.16 | 0.28 | 0.51 | 0.62 | (2.5%–97.5%) | (0.003–0.173) | (0–5112) | – | (0.0000–0.0003) | – |
| 11 | H+M | 0.277 | 0.28 | 0.53 | 0.72 | Mean | 0.016 | 363 | 0.993 | 0.0000 | 84 |
| | L | 0.14 | 0.28 | 0.50 | 0.72 | (2.5%–97.5%) | (0.003–0.182) | (0–4993) | – | (0.0000–0.0003) | – |
| 12 | H+M | 0.278 | 0.28 | 0.53 | 0.65 | Mean | 0.016 | 364 | 0.993 | 0.0000 | 84 |
| | L | 0.17 | 0.28 | 0.48 | 0.65 | (2.5%–97.5%) | (0.003–0.170) | (0–5184) | – | (0.0000–0.0003) | – |
| 13 | H+M | 0.278 | 0.28 | 0.53 | 0.71 | Mean | 0.016 | 364 | 0.993 | 0.0000 | 84 |
| | L | 0.16 | 0.28 | 0.44 | 0.71 | (2.5%–97.5%) | (0.003–0.176) | (0–5099) | – | (0.0000–0.0003) | – |

Continued on the next page

Table S10 continued

| Rank | Risk | Vaccination coverage | | | | Stat | Infections | Hospitalizations | | | Vaccines per |
|---|---|---|---|---|---|---|---|---|---|---|---|
| | | $[20, 50)$ | $[50, 60)$ | $[60, 70)$ | 70+ | | frac. pop | Cum. | Rel. ↓ | Per pop. | Hosp. av. |
| 14 | H+M | 0.279 | 0.28 | 0.52 | 0.73 | Mean | 0.016 | 365 | 0.993 | 0.0000 | 84 |
| | L | 0.15 | 0.28 | 0.47 | 0.71 | (2.5%–97.5%) | (0.003–0.180) | (0–5015) | – | (0.0000–0.0003) | – |
| 15 | H+M | 0.279 | 0.28 | 0.53 | 0.65 | Mean | 0.015 | 365 | 0.993 | 0.0000 | 84 |
| | L | 0.18 | 0.28 | 0.52 | 0.56 | (2.5%–97.5%) | (0.003–0.165) | (0–5210) | – | (0.0000–0.0003) | – |
| 16 | H+M | 0.280 | 0.28 | 0.53 | 0.71 | Mean | 0.016 | 366 | 0.993 | 0.0000 | 84 |
| | L | 0.18 | 0.28 | 0.52 | 0.53 | (2.5%–97.5%) | (0.003–0.169) | (0–5187) | – | (0.0000–0.0003) | – |
| 17 | H+M | 0.277 | 0.28 | 0.53 | 0.72 | Mean | 0.016 | 366 | 0.993 | 0.0000 | 84 |
| | L | 0.16 | 0.28 | 0.47 | 0.67 | (2.5%–97.5%) | (0.003–0.178) | (0–5110) | – | (0.0000–0.0003) | – |
| 18 | H+M | 0.278 | 0.28 | 0.53 | 0.73 | Mean | 0.016 | 367 | 0.993 | 0.0000 | 84 |
| | L | 0.18 | 0.28 | 0.41 | 0.65 | (2.5%–97.5%) | (0.003–0.175) | (0–5082) | – | (0.0000–0.0003) | – |
| 19 | H+M | 0.279 | 0.28 | 0.53 | 0.70 | Mean | 0.016 | 367 | 0.993 | 0.0000 | 84 |
| | L | 0.17 | 0.28 | 0.45 | 0.66 | (2.5%–97.5%) | (0.003–0.176) | (0–5191) | – | (0.0000–0.0003) | – |
| 20 | H+M | 0.276 | 0.28 | 0.53 | 0.71 | Mean | 0.017 | 368 | 0.993 | 0.0000 | 84 |
| | L | 0.14 | 0.28 | 0.53 | 0.69 | (2.5%–97.5%) | (0.003–0.182) | (0–5063) | – | (0.0000–0.0003) | – |

Table S11: Top 20 allocations at 25% total vaccination coverage, with no waning and $\zeta = 750$, ordered by posterior mean cumulative hospitalizations. Coverage entries are proportions within each age-risk group. The second row for each candidate reports the 2.5th–97.5th percentile interval. Relative hospitalization reduction and vaccines per hospitalization averted are calculated relative to the corresponding no-vaccination scenario.

| Rank | Risk | Vaccination coverage | | | | Stat | Infections | Hospitalizations | | | Vaccines per |
|---|---|---|---|---|---|---|---|---|---|---|---|
| | | $[20, 50)$ | $[50, 60)$ | $[60, 70)$ | 70+ | | frac. pop | Cum. | Rel. ↓ | Per pop. | Hosp. av. |
| 1 | H+M | 0.279 | 0.28 | 0.53 | 0.73 | Mean | 0.016 | 354 | 0.993 | 0.0000 | 84 |
| | L | 0.15 | 0.28 | 0.51 | 0.66 | (2.5%–97.5%) | (0.003–0.171) | (0–4944) | – | (0.0000–0.0003) | – |
| 2 | H+M | 0.280 | 0.28 | 0.53 | 0.72 | Mean | 0.016 | 355 | 0.993 | 0.0000 | 84 |
| | L | 0.15 | 0.28 | 0.48 | 0.70 | (2.5%–97.5%) | (0.003–0.175) | (0–4956) | – | (0.0000–0.0003) | – |
| 3 | H+M | 0.279 | 0.28 | 0.53 | 0.71 | Mean | 0.016 | 358 | 0.993 | 0.0000 | 84 |
| | L | 0.15 | 0.28 | 0.51 | 0.67 | (2.5%–97.5%) | (0.003–0.173) | (0–4979) | – | (0.0000–0.0003) | – |
| 4 | H+M | 0.279 | 0.28 | 0.53 | 0.73 | Mean | 0.016 | 358 | 0.993 | 0.0000 | 84 |
| | L | 0.17 | 0.28 | 0.48 | 0.61 | (2.5%–97.5%) | (0.003–0.171) | (0–5060) | – | (0.0000–0.0003) | – |
| 5 | H+M | 0.280 | 0.28 | 0.53 | 0.73 | Mean | 0.016 | 358 | 0.993 | 0.0000 | 84 |
| | L | 0.18 | 0.28 | 0.35 | 0.72 | (2.5%–97.5%) | (0.003–0.168) | (0–5013) | – | (0.0000–0.0003) | – |
| 6 | H+M | 0.278 | 0.28 | 0.53 | 0.73 | Mean | 0.016 | 359 | 0.993 | 0.0000 | 84 |
| | L | 0.16 | 0.28 | 0.44 | 0.70 | (2.5%–97.5%) | (0.003–0.175) | (0–5039) | – | (0.0000–0.0003) | – |
| 7 | H+M | 0.280 | 0.28 | 0.53 | 0.72 | Mean | 0.016 | 360 | 0.993 | 0.0000 | 84 |
| | L | 0.17 | 0.28 | 0.45 | 0.65 | (2.5%–97.5%) | (0.003–0.175) | (0–5058) | – | (0.0000–0.0003) | – |
| 8 | H+M | 0.279 | 0.28 | 0.53 | 0.71 | Mean | 0.016 | 361 | 0.993 | 0.0000 | 84 |
| | L | 0.17 | 0.28 | 0.48 | 0.62 | (2.5%–97.5%) | (0.003–0.172) | (0–5128) | – | (0.0000–0.0003) | – |
| 9 | H+M | 0.276 | 0.28 | 0.53 | 0.73 | Mean | 0.016 | 361 | 0.993 | 0.0000 | 84 |
| | L | 0.14 | 0.28 | 0.53 | 0.68 | (2.5%–97.5%) | (0.003–0.178) | (0–4967) | – | (0.0000–0.0003) | – |
| 10 | H+M | 0.277 | 0.28 | 0.53 | 0.72 | Mean | 0.016 | 361 | 0.993 | 0.0000 | 84 |
| | L | 0.14 | 0.28 | 0.50 | 0.72 | (2.5%–97.5%) | (0.003–0.180) | (0–4988) | – | (0.0000–0.0003) | – |
| 11 | H+M | 0.280 | 0.28 | 0.52 | 0.73 | Mean | 0.016 | 362 | 0.993 | 0.0000 | 84 |
| | L | 0.16 | 0.28 | 0.51 | 0.62 | (2.5%–97.5%) | (0.003–0.172) | (0–5103) | – | (0.0000–0.0003) | – |
| 12 | H+M | 0.278 | 0.28 | 0.53 | 0.65 | Mean | 0.016 | 364 | 0.993 | 0.0000 | 84 |
| | L | 0.17 | 0.28 | 0.48 | 0.65 | (2.5%–97.5%) | (0.003–0.170) | (0–5178) | – | (0.0000–0.0003) | – |
| 13 | H+M | 0.278 | 0.28 | 0.53 | 0.71 | Mean | 0.016 | 364 | 0.993 | 0.0000 | 84 |
| | L | 0.16 | 0.28 | 0.44 | 0.71 | (2.5%–97.5%) | (0.003–0.175) | (0–5091) | – | (0.0000–0.0003) | – |

Continued on the next page

Table S11 continued

| Rank | Risk | Vaccination coverage | | | | Stat | Infections | Hospitalizations | | | Vaccines per |
| --- | --- | --- | --- | --- | --- | --- | --- | --- | --- | --- | --- |
| | | $[20, 50)$ | $[50, 60)$ | $[60, 70)$ | 70+ | | frac. pop | Cum. | Rel. ↓ | Per pop. | Hosp. av. |
| 14 | H+M | 0.279 | 0.28 | 0.52 | 0.73 | Mean | 0.016 | 364 | 0.993 | 0.0000 | 84 |
| | L | 0.15 | 0.28 | 0.47 | 0.71 | (2.5%–97.5%) | (0.003–0.179) | (0–5006) | – | (0.0000–0.0003) | – |
| 15 | H+M | 0.279 | 0.28 | 0.53 | 0.65 | Mean | 0.015 | 364 | 0.993 | 0.0000 | 84 |
| | L | 0.18 | 0.28 | 0.52 | 0.56 | (2.5%–97.5%) | (0.003–0.164) | (0–5204) | – | (0.0000–0.0003) | – |
| 16 | H+M | 0.280 | 0.28 | 0.53 | 0.71 | Mean | 0.016 | 365 | 0.993 | 0.0000 | 84 |
| | L | 0.18 | 0.28 | 0.52 | 0.53 | (2.5%–97.5%) | (0.003–0.169) | (0–5179) | – | (0.0000–0.0003) | – |
| 17 | H+M | 0.277 | 0.28 | 0.53 | 0.72 | Mean | 0.016 | 366 | 0.993 | 0.0000 | 84 |
| | L | 0.16 | 0.28 | 0.47 | 0.67 | (2.5%–97.5%) | (0.003–0.177) | (0–5104) | – | (0.0000–0.0003) | – |
| 18 | H+M | 0.278 | 0.28 | 0.53 | 0.73 | Mean | 0.016 | 366 | 0.993 | 0.0000 | 84 |
| | L | 0.18 | 0.28 | 0.41 | 0.65 | (2.5%–97.5%) | (0.003–0.174) | (0–5078) | – | (0.0000–0.0003) | – |
| 19 | H+M | 0.279 | 0.28 | 0.53 | 0.70 | Mean | 0.016 | 366 | 0.993 | 0.0000 | 84 |
| | L | 0.17 | 0.28 | 0.45 | 0.66 | (2.5%–97.5%) | (0.003–0.176) | (0–5174) | – | (0.0000–0.0003) | – |
| 20 | H+M | 0.276 | 0.28 | 0.53 | 0.71 | Mean | 0.017 | 367 | 0.993 | 0.0000 | 84 |
| | L | 0.14 | 0.28 | 0.53 | 0.69 | (2.5%–97.5%) | (0.003–0.182) | (0–5056) | – | (0.0000–0.0003) | – |

Table S12: Top 20 allocations at 25% total vaccination coverage, with waning and $\zeta = 2000$, ordered by posterior mean cumulative hospitalizations. Coverage entries are proportions within each age-risk group. The second row for each candidate reports the 2.5th–97.5th percentile interval. Relative hospitalization reduction and vaccines per hospitalization averted are calculated relative to the corresponding no-vaccination scenario.

| Rank | Risk | Vaccination coverage | | | | Stat | Infections | Hospitalizations | | | Vaccines per |
|---|---|---|---|---|---|---|---|---|---|---|---|
| | | $[20, 50)$ | $[50, 60)$ | $[60, 70)$ | 70+ | | frac. pop | Cum. | Rel. ↓ | Per pop. | Hosp. av. |
| 1 | H+M | 0.276 | 0.28 | 0.53 | 0.73 | Mean | 0.265 | 10171 | 0.835 | 0.0006 | 83 |
| | L | 0.14 | 0.28 | 0.53 | 0.68 | (2.5%–97.5%) | (0.036–0.518) | (690–24144) | – | (0.0000–0.0014) | – |
| 2 | H+M | 0.279 | 0.28 | 0.53 | 0.73 | Mean | 0.263 | 10196 | 0.835 | 0.0006 | 83 |
| | L | 0.15 | 0.28 | 0.51 | 0.66 | (2.5%–97.5%) | (0.034–0.517) | (659–24365) | – | (0.0000–0.0014) | – |
| 3 | H+M | 0.276 | 0.28 | 0.52 | 0.73 | Mean | 0.267 | 10211 | 0.834 | 0.0006 | 83 |
| | L | 0.14 | 0.28 | 0.49 | 0.73 | (2.5%–97.5%) | (0.037–0.519) | (718–24004) | – | (0.0000–0.0014) | – |
| 4 | H+M | 0.279 | 0.28 | 0.51 | 0.73 | Mean | 0.266 | 10228 | 0.834 | 0.0006 | 83 |
| | L | 0.14 | 0.28 | 0.50 | 0.72 | (2.5%–97.5%) | (0.038–0.519) | (720–24089) | – | (0.0000–0.0014) | – |
| 5 | H+M | 0.275 | 0.28 | 0.53 | 0.73 | Mean | 0.265 | 10234 | 0.834 | 0.0006 | 83 |
| | L | 0.15 | 0.28 | 0.46 | 0.72 | (2.5%–97.5%) | (0.037–0.518) | (702–24193) | – | (0.0000–0.0014) | – |
| 6 | H+M | 0.279 | 0.28 | 0.52 | 0.73 | Mean | 0.265 | 10239 | 0.834 | 0.0006 | 83 |
| | L | 0.15 | 0.28 | 0.47 | 0.71 | (2.5%–97.5%) | (0.036–0.519) | (706–24267) | – | (0.0000–0.0014) | – |
| 7 | H+M | 0.278 | 0.28 | 0.53 | 0.73 | Mean | 0.263 | 10257 | 0.834 | 0.0006 | 83 |
| | L | 0.16 | 0.28 | 0.44 | 0.70 | (2.5%–97.5%) | (0.036–0.518) | (684–24421) | – | (0.0000–0.0014) | – |
| 8 | H+M | 0.277 | 0.28 | 0.53 | 0.72 | Mean | 0.268 | 10326 | 0.833 | 0.0006 | 83 |
| | L | 0.14 | 0.28 | 0.50 | 0.72 | (2.5%–97.5%) | (0.040–0.519) | (772–24146) | – | (0.0000–0.0014) | – |
| 9 | H+M | 0.280 | 0.28 | 0.53 | 0.73 | Mean | 0.262 | 10331 | 0.832 | 0.0006 | 83 |
| | L | 0.18 | 0.28 | 0.35 | 0.72 | (2.5%–97.5%) | (0.035–0.517) | (692–24666) | – | (0.0000–0.0014) | – |
| 10 | H+M | 0.280 | 0.28 | 0.53 | 0.72 | Mean | 0.266 | 10352 | 0.832 | 0.0006 | 83 |
| | L | 0.15 | 0.28 | 0.48 | 0.70 | (2.5%–97.5%) | (0.038–0.518) | (754–24405) | – | (0.0000–0.0014) | – |
| 11 | H+M | 0.274 | 0.28 | 0.53 | 0.73 | Mean | 0.266 | 10385 | 0.832 | 0.0006 | 83 |
| | L | 0.15 | 0.28 | 0.52 | 0.65 | (2.5%–97.5%) | (0.037–0.519) | (743–24519) | – | (0.0000–0.0014) | – |
| 12 | H+M | 0.276 | 0.28 | 0.51 | 0.73 | Mean | 0.267 | 10389 | 0.831 | 0.0006 | 83 |
| | L | 0.15 | 0.28 | 0.49 | 0.69 | (2.5%–97.5%) | (0.038–0.520) | (736–24472) | – | (0.0000–0.0014) | – |
| 13 | H+M | 0.269 | 0.28 | 0.53 | 0.73 | Mean | 0.268 | 10392 | 0.831 | 0.0006 | 83 |
| | L | 0.15 | 0.27 | 0.50 | 0.69 | (2.5%–97.5%) | (0.038–0.519) | (768–24351) | – | (0.0000–0.0014) | – |

Continued on the next page

Table S12 continued

| Rank | Risk | Vaccination coverage | | | | Stat | Infections | Hospitalizations | | | Vaccines per |
|---|---|---|---|---|---|---|---|---|---|---|---|
| | | $[20, 50)$ | $[50, 60)$ | $[60, 70)$ | 70+ | | frac. pop | Cum. | Rel. ↓ | Per pop. | Hosp. av. |
| 14 | H+M | 0.272 | 0.28 | 0.53 | 0.73 | Mean | 0.266 | 10394 | 0.831 | 0.0006 | 83 |
| | L | 0.16 | 0.28 | 0.45 | 0.69 | (2.5%–97.5%) | (0.037–0.519) | (725–24553) | – | (0.0000–0.0014) | – |
| 15 | H+M | 0.270 | 0.28 | 0.52 | 0.73 | Mean | 0.271 | 10396 | 0.831 | 0.0006 | 83 |
| | L | 0.14 | 0.28 | 0.50 | 0.72 | (2.5%–97.5%) | (0.040–0.520) | (796–24161) | – | (0.0000–0.0014) | – |
| 16 | H+M | 0.267 | 0.28 | 0.53 | 0.73 | Mean | 0.271 | 10398 | 0.831 | 0.0006 | 83 |
| | L | 0.14 | 0.28 | 0.49 | 0.73 | (2.5%–97.5%) | (0.041–0.520) | (825–24070) | – | (0.0000–0.0014) | – |
| 17 | H+M | 0.273 | 0.28 | 0.51 | 0.73 | Mean | 0.270 | 10408 | 0.831 | 0.0006 | 83 |
| | L | 0.14 | 0.28 | 0.51 | 0.71 | (2.5%–97.5%) | (0.040–0.520) | (795–24226) | – | (0.0000–0.0014) | – |
| 18 | H+M | 0.276 | 0.28 | 0.53 | 0.73 | Mean | 0.264 | 10412 | 0.831 | 0.0006 | 83 |
| | L | 0.16 | 0.28 | 0.50 | 0.63 | (2.5%–97.5%) | (0.036–0.519) | (703–24772) | – | (0.0000–0.0015) | – |
| 19 | H+M | 0.280 | 0.28 | 0.52 | 0.73 | Mean | 0.264 | 10417 | 0.831 | 0.0006 | 83 |
| | L | 0.16 | 0.28 | 0.51 | 0.62 | (2.5%–97.5%) | (0.036–0.519) | (697–24843) | – | (0.0000–0.0015) | – |
| 20 | H+M | 0.273 | 0.28 | 0.52 | 0.73 | Mean | 0.268 | 10419 | 0.831 | 0.0006 | 83 |
| | L | 0.15 | 0.28 | 0.48 | 0.70 | (2.5%–97.5%) | (0.039–0.520) | (776–24405) | – | (0.0000–0.0014) | – |
